# Five ways of using the negative binomial distribution in infectious disease nowcasting

**DOI:** 10.64898/2026.11.30.26369264

**Authors:** Barbora Němcová, Sam Abbott, Johannes Bracher

## Abstract

Infectious disease data are often subject to reporting delays, which hamper their interpretation in real time. A wealth of statistical nowcasting methods have been developed to correct time series for such delays. In order to accommodate varying degrees of dispersion in disease surveillance counts, many of these methods adopt the negative binomial distribution. Most existing R packages employ a specific parameterization with a quadratic mean-variance relationship, which has recently been criticized for producing overly dispersed nowcasts. In this study we compare this parameterization and four alternative ones, which turn out to result in nowcasts with quite different properties. We study their conceptual properties and mechanistic motivation, their capacity to actually produce overdispersed nowcast distributions, and their empirical performance. For the latter, we conduct case studies on severe acute respiratory disease (SARI) in Germany and influenza like illnesses in the US. We identify one parameterization based on a linear mean-variance relationship with particularly appealing theoretical and empirical properties. An implementation of this version within the R package Epinowcast is provided.

## 1 Introduction

Most infectious disease surveillance systems are affected by reporting delays, meaning that initially reported case numbers are often revised upwards. As the latest observations are most strongly affected, delays can create the misleading impression of a declining trend. Nowcasting methods aim to predict what the consolidated data will look like, and have been applied in diverse contexts including the HIV/AIDS (Becker and Cui 1997, Lawless 1994), 2009 H1N1 influenza (Donker et al. 2011) and COVID-19 pandemics (e.g., Günther et al. 2021, Stoner et al. 2023).

Infectious disease nowcasts should take the form of full probability distributions rather than just point forecasts (Höhle and an der Heiden, 2014). Accurately quantifying predictive uncertainty, however, remains challenging in practice (see e.g., Wolffram et al. 2023). As surveillance data often display a high degree of dispersion, classic Poisson models from the accounting literature (Renshaw and Verrall, 1998) are not suitable. While the need to accommodate *overdispersion* is discussed in most papers on disease nowcasting, a divide exists between the methodological literature and packaged software. In the former, sophisticated parameterizations have been suggested to separate overdispersion in disease transmission and reporting processes (Altmejd et al., 2023; Bastos et al., 2019; Bergström et al., 2022; Overton et al., 2023; Seaman et al., 2022). Existing R packages, on the other hand, usually take a pragmatic stance, simply replacing Poisson assumptions by a specific parameterization of the negative binomial distribution (see Section 4.1). Such simplicity is helpful to ensure that implementations run robustly and with manageable computation times. It has been argued, though, that the most commonly used parameterization is conceptually unsatisfactory, and can lead to spuriously wide uncertainty intervals (Halliday, 2025). Our own recent experience in nowcasting hospitalizations from severe acute respiratory infections (SARI) in Germany (Bracher et al., 2026) confirmed this concern. For instance, we found same-week nowcast distributions from the `Epinowcast` R package (Abbott et al., 2025), which uses said parameterization, to be highly conservative. Even though upwards revisions were consistently substantial, the lower ends of 95% uncertainty intervals often only marginally exceeded the initially reported case numbers (which are a known lower bound; see Figure 6 in Bracher et al. 2026).

Similar observations can be made in the accompanying papers of the packages `NobBS` (McGough et al. 2020, Table 1 and Figure 2) and `EpiLPS` (Sumalinab et al. 2025; Figures 5 and 6).

In this paper we examine alternative ways of accommodating overdispersion in nowcasting models via negative binomial assumptions. We aim to maintain simplicity while achieving more appealing conceptual and applied properties. To this end we propose a system of four parameterizations, one of which we find to have several advantages. It admits a natural mechanistic interpretation, including in continuous time, has an easily evaluable likelihood function and in practice leads to well-behaved overdispersed nowcasts. This is demonstrated in case studies on hospitalizations for severe acute respiratory infections in Germany (based on Bracher et al. 2026) and influenza-like illness cases in the US (based on McGough et al. 2020). The parameterization is easy to include into existing frameworks, and we implemented it in the `Epinowcast` R package (Abbott et al., 2025) in collaboration with its maintainers.

The remainder of the paper is structured as follows. Section 2 introduces concepts and notation needed in the subsequent treatment of Poisson nowcasting models (Section 3) and their negative binomial counterparts (Section 4). The case studies are presented in Section 5 and form the basis for a simulation study in Section 6. Section 7 concludes with a discussion.

## 2 Background

### 2.1 Reporting triangles and the nowcasting task

We denote the number of *events* occurred at discrete time *t* by *X*_*t,•*_. These events may for instance be the diagnosis of an infectious disease, hospitalization, or death; in the following we will also refer to them as *cases*. Also, we will assume *t* to refer to weeks, but it may just as well mean days or months. Due to delays in the reporting system, some cases and their dates of occurrence are *reported* with a delay of one or several weeks. The number of cases occurred in week *t* and reported in week *t* + *d* are denoted by *X*_*t,d*_, *d* = 0, 1, …, *D*, with *D* an assumed maximum delay. The values *X*_*t,d*_ can be arranged in tabular form in a *reporting triangle*, which summarizes data revisions.

The nowcasting task consists in predicting the row totals 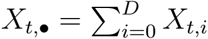, based on incomplete data available at a given point in time. We here consider *probabilistic* nowcasts in the form of full probability distributions (or in practice, a set of samples from such a distribution). For instance, at time *T* we thus wish to generate predictive distributions for *X*_*t,•*_ for *t* = *T, T*− 1, …, *T* − *D* +1. Unlike in classical forecasting, the *lead times* or *horizons* 0, −1, …, −*D* + 1 are thus non-positive.

An illustrative example of a reporting triangle is given in Supplementary Table S1.

### 2.2 Evaluating probabilistic nowcasts

To compare different nowcasting methods we require suitable performance metrics. We employ the continuous ranked probability score (CRPS; Gneiting and Raftery 2007), which is widely used in disease nowcasting (e.g., Höhle and an der Heiden 2014; Bergström et al. 2022). Suppose that *F* is the predictive distribution, and let *y* be the observed realization of the target variable. A useful representation of the CRPS is

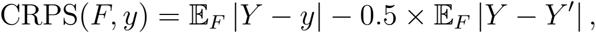

where *Y, Y* ^*′*^ are two independent samples from *F* . The CRPS generalizes the absolute error to probabilistic forecasts and is hence on the same scale as the predicted quantity, with lower values indicating better performance. The CRPS is a proper scoring rule, meaning that it encourages honest forecasting and simultaneously assesses calibration and sharpness. To enhance interpretability, we decompose the CRPS into components for forecast dispersion, underprediction and overprediction (Resin et al., 2025). To evaluate average CRPS values and their components, we use implementations by Jordan et al. (2019) and Bosse et al. (2022).

To assess forecast calibration we compute coverage fractions of central 50% and 95% prediction intervals. We note that in low-count settings, there are usually no prediction intervals with exactly the desired nominal coverage (Gneiting et al., 2023). We always use conservative intervals including the boundary values pushing them across the nominal level.

### 2.3 Relevant integer-valued distributions

We next summarize properties of two relevant integer-valued distribution families (Johnson et al., 2005). These concern the aggregation and disaggregation of counts, which is relevant to study the theoretical properties of different nowcasting models. A similar overview is part of parallel work on the estimation of effective reproductive numbers (Schäfer et al., 2026).

#### 2.3.1 The Poisson distribution

The Poisson distribution with *rate λ* has probability mass function (PMF) 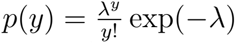 and a number of appealing properties. Notably, it is *additive*, meaning that the sum of two independent Poisson random variables with rates *λ*_1_ and *λ*_2_ is again Poisson distributed with rate *λ*_1_ + *λ*_2_. Moreover, it is closed to *multinomial splitting* ; suppose that *Y* ∼ Pois(*λ*) and (*Y*_1_, …, *Y*_*n*_) | *Y* ∼ Mult (*Y* ; *p*_1_, …, *p*_*n*_). Then *Y*_1_, …, *Y*_*n*_ are mutually independent Poisson random variables with rates *p*_*i*_ × *λ*. A limitation of the Poisson distribution is that it is *equidispersed*, as both its mean and its variance equal *λ*. This leads to poor fits to strongly dispersed data.

#### 2.3.2 The negative binomial distribution

To relax the equidispersion assumption, the negative binomial distribution is commonly used. We parametrize it via its mean *λ* and a second parameter *ψ*, which following the conventions from the `R` programming language we call its *size*. The PMF is then

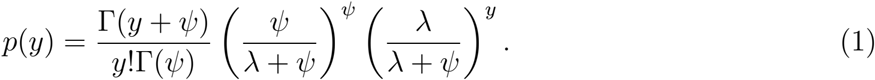

We note that sometimes the inverse size 1*/ψ* is used as the second parameter, and that both *ψ* and 1*/ψ* are also called *dispersion* parameters. In our parameterization, smaller values of *ψ* imply more dispersion, and the limit *ψ* → ∞ corresponds to the Poisson distribution.

In regression settings, it is common to assume the form

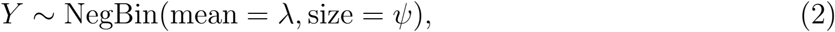

which implies a quadratic mean-variance relationship Var(*Y* | *λ*) = *λ* + *λ*^2^*/ψ*. Alternatively,

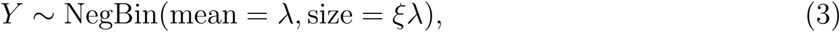

and hence a linear mean-variance relationship Var(*Y* ) = *λ* × (1 +1*/ξ*) can be assumed. While both of these are commonly used in regression modeling, terminology is inconsistent in the literature (compare the flipped use of “NegBin-1” and “NegBin-2” in Hilbe 2011 and Stasinopoulos and Rigby 2007). We use the terms *NegBin-L* and *NegBin-Q* as in Němcová et al. (2026) to refer to the formulations with *linear* and *quadratic* mean variance relationships.

The two specifications are linked to different mechanistic interpretations and preserve the properties of the Poisson distribution to different degrees. The NegBin-L model arises from a *clustering* model. Specifically, set 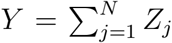, where the number of *clusters N* is Pois(*λ/θ*) distributed, and the *cluster sizes Z*_*j*_ are i.i.d. logarithmically distributed with mean *θ* (for details see Supplementary Section B.1). Then equation (3) arises if (Bracher and Němcová 2025, Supplement A.2)

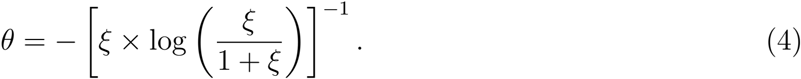

The NegBin-Q model (2), on the other hand, is equivalent to a Poisson mixture *Y* |*λ, ω*∼ Pois(*λ* ×*ω*) with *ω* ∼Gamma (shape = *ψ*, rate = *ψ*).

The NegBin-L distribution inherits the additivity and splitting properties of the Poisson on the level of the *clusters*. Additivity hence holds as long as the mean cluster size *θ* (or equivalently the parameter *ξ*) is the same for the summands: if *Y*_1_ ∼ NegBin(*µ*_1_, *ξµ*_1_), *Y*_2_ ∼ NegBin(*µ*_2_, *ξµ*_2_) independently, then (*Y*_1_ + *Y*_2_) ∼ NegBin(*µ*_1_ + *µ*_2_, *ξ*(*µ*_1_ + *µ*_2_)). A splitting property, too, is inherited from the Poisson distribution. In particular, independent NegBin-L counts 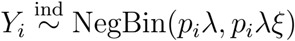 can equivalently be generated as

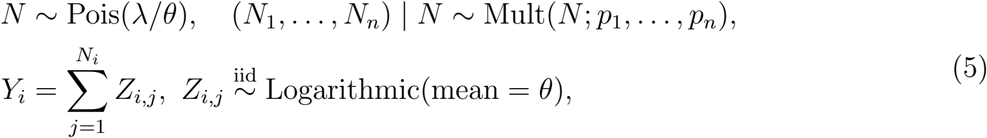

with *ξ* and *θ* linked via relationship (4).

The NegBin-Q distribution preserves the appealing properties of the Poisson only very partly. Additivity does not hold if the summands *Y*_1_ and *Y*_2_ are generated with the same parameter *ψ*, but different *µ*_1_ and *µ*_2_. Multinomial splitting holds in the sense that

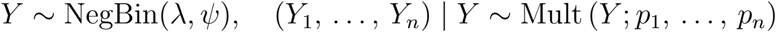

implies *Y*_*i*_ ∼ NegBin(*p*_*i*_*λ, ψ*) for each *i*, but mutual independence is lost. The splitting property from (5) can be adapted to the NegBin-Q setting via a suitably chosen Dirichlet-multinomial distribution. Specifically,

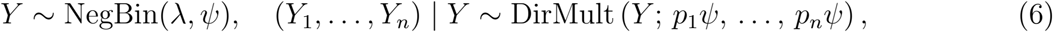

leads to 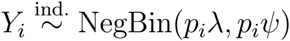(see Supplementary Section B.2).

## 3 A modular view on Poisson nowcasting models

We next introduce the general structure of nowcasting models in the simpler Poisson case. We take a perspective called *conditional modeling* by Stoner and Economou (2020), splitting our display into two components: a *process model* for the weekly totals {*X*_*t,•*_}; and a *reporting model*, describing the split of *X*_*t,•*_ into the *X*_*t,d*_. This usually involves a reporting delay distribution characterized by a vector of probabilities (*π*_0_, …, *π*_*D*_).

### 3.1 Process models

We consider two process models, reflecting the main flavors of nowcasting models. Both are based on the notion of a process {*λ*_*t*_}, from which the observable case numbers arise via

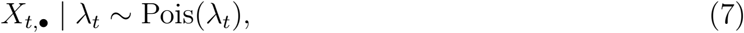

independently for each *t*. The process {*λ*_*t*_ } can be seen as the underlying infectious disease dynamics, scaled by the probability of case detection.

#### 3.1.1 Latent stochastic process

One possibility of specifying the mean process {*λ*_*t*_ } is a latent stochastic process. We will use a simple exponential random walk,

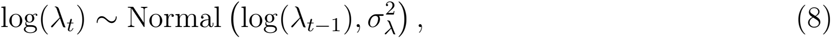

with a pragmatic approach to initialize *λ*_0_ (see Supplementary Section F.1.1). Approaches of this kind have been widely applied in infectious disease nowcasting models (e.g., McGough et al. 2020, Günther et al. 2021, Bastos et al. 2019). Notably, (8) is a simplified version of the default model from the `Epinowcast` framework (Abbott et al., 2025).

Inference for the above model is done using Hamiltonian Monte Carlo (HMC) in the STAN framework via the `cmdstanr` library in `R` (Gabry et al., 2026). We note that prior choice can be challenging (especially once dispersion parameters appear in extended negative binomial models), and will determine the priors empirically based on earlier portions of the available data; see Supplementary Section F.1 for details.

#### 3.1.2 Regression splines

An alternative is to model the dynamics {*λ*_*t*_ } via regression splines (e.g., Höhle and an der Heiden 2014, Stoner and Economou 2020, Sumalinab et al. 2025). Even though our model operates in discrete time, we assume an underlying continuous function *f* and set *λ*_*t*_ = exp[*f* (*t*)]. We here employ a simplified version of a model by van de Kassteele (2019), using a B-spline basis for *f* and constructing the nowcasts via Monte Carlo sampling to account for parameter uncertainty, see Supplementary Section F.2 for details.

In the Poisson case, inference can be done via standard generalized additive models as implemented e.g., in the R package `gamlss` (Umlauf et al., 2025). This is because with a suitable reporting model (see next section), this model implies

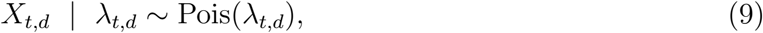

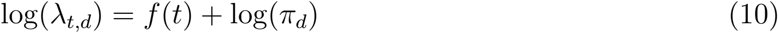

independently for each *t, d*, with *π*_*d*_ the probability that a delay equals *d* weeks. This representation is called a *marginal model* by Stoner and Economou (2020), but as we shall see there is not always a correspondence between conditional and marginal representations.

### 3.2 Reporting model

The reporting process module describes how the weekly totals *X*_*t,•*_ split into the partial counts *X*_*t,d*_ according to the different reporting delays. A natural choice is the multinomial distribution, as used e.g., by Salmon et al. (2015) or Kline et al. (2022),

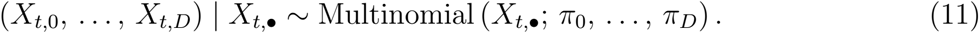

We will refer to models combining equations (7) and (11) as *Poisson-multinomial* models.

### 3.3 Desirable properties and shortcomings

The multinomial observation model (11) interacts nicely with the Poisson assumption (7) and leads to the following appealing properties.

a. **Conditional representation**. The Poisson-multinomial model admits the natural interpretation underlying the previous sections, where total counts *X*_*t,•*_ are generated first, and subsequently split into *X*_*t,d*_ in a reporting step. This is a trivial property, but as we shall see later, it is not preserved by certain extensions of the model.
b. **Marginal representation**. Given *λ*_1_, …, *λ*_*T*_, the counts *X*_*t,d*_ are independent Poisson random variables with rates *λ*_*t,d*_ = *π*_*d*_ × *λ*_*t*_. This follows from the Poisson splitting property, and is desirable as it facilitates likelihood evaluation. The GAM approach described in Section 3.1.2 hinges on this property (equations (9)–(10)). While Stoner and Economou (2020) express a preference for conditional over marginal models, we argue that a duality of both is most appealing.
c. **Continuous-time representation**. The Poisson-multinomial model can be interpreted as a continuous-time process observed at discrete time steps, providing a connection to the theory of inhomogeneous Poisson processes (Verbelen et al., 2019). Assuming an intensity process *m*(*t*) which is a step function with jumps only at integer-valued *t*, the number *X*_*t,•*_ of events per time interval [*t* − 1, *t*) follows the Poisson distribution (7) with *λ*_*t*_ = *m*(*t*). In a similar fashion, the discrete-time reporting delay distribution (*π*_0_, …, *π*_*D*_) arises from a continuous-time counterpart; see Supplementary Section C.1 for details. An important caveat of the Poisson model, however, is that in presence of conditional overdispersion, it yields overly narrow predictive distributions. We therefore introduce a fourth desirable model property, which the Poisson-multinomial model does not possess.
d. **Calibrated nowcasts under overdispersion**. The model can produce calibrated nowcasts under varying degrees of overdispersion.

The remainder of this paper is concerned with purposefully simple model extensions which achieve property (d) while maintaining properties (a)–(c).

## 4 Negative binomial nowcasting models

We now turn to extensions of the Poisson-multinomial model, which are based on various parameterizations of the negative binomial distribution. These are agnostic to the process model for {*λ*_*t*_}, and only affect the conditional distributions (7) of *X*_*t,•*_ | *λ*_*t*_ and (11) of (*X*_*t*,0_, …, *X*_*t,D*_) | *X*_*t,•*_.

### 4.1 The NegBin-X model

The most common extension of the Poisson-multinomial model is to start from its marginal representation (9) and replace it by a NegBin-Q assumption,

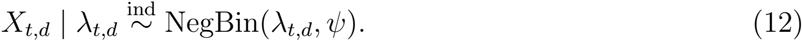

This approach has been frequently combined with both the spline (van de Kassteele 2019; Overton et al. 2023; Sumalinab et al. 2025) and the latent process approach (Bastos et al. 2019; Rotejanaprasert et al. 2020; Günther et al. 2021; Hawryluk et al. 2021; Bergström et al. 2022; Jersakova et al. 2022). It has moreover been implemented in the R packages `epinowcast` (Abbott et al., 2025), `NobBS` (McGough et al., 2020), `nowcaster` (Lopes et al., 2026) and `EpiLPS` (Gressani et al., 2022). In the following we will refer to this formulation as *NegBin-X* ; the *X* merely reflects that it does not fit into a system of parameterizations with more telling names introduced in the next section.

### 4.2 A modular system of parameterizations

In this section we propose a system of parametrizations following the modular conditional model structure from Section 3. We propose two extensions of the process model and two reporting delay models, leading to a total of four parameterizations.

#### 4.2.1 Overdispersed process models

The first module is an overdispersed conditional distribution of the totals *X*_*t,•*_ replacing equation (7). We consider a NegBin-L formulation,

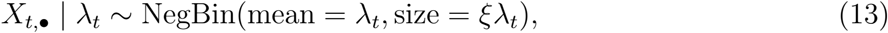

and the NegBin-Q counterpart

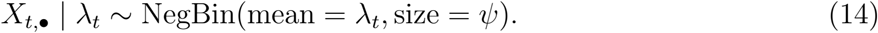

Unlike e.g., in *R*_*t*_ estimation, where both parameterizations are commonly used (Němcová et al., 2026), the nowcasting literature has focused almost exclusively on NegBin-Q (Höhle and an der Heiden, 2014; Salmon et al., 2015; Stoner and Economou, 2020). The only NegBin-L infectious disease nowcasting model we are aware of is Seaman et al. (2022). In the actuarial field, Oirbeek (2026) discusses multiple negative binomial extensions of the chain-ladder technique, the NegBin-L model among them.

We note that Bayesian fitting of NegBin-L models is less straightforward than for the NegBin-Q case. This is because choosing the prior distribution for the dispersion parameter *ξ* is non-trivial, while standard choices exist for *ψ* (Stan Development Team, 2024). In this paper we solve this by deriving prior distributions from a separate portion of the training data (see F.1.1). As a more pragmatic approach we explore a re-scaling of the prior for *ψ* which takes into account the expected order of magnitude of counts; this overall leads to similar results (see Supplementary Section G.9 for details).

#### 4.2.2 Reporting models

The second building block is the reporting process. We consider two options, based on the two splitting properties of the negative binomial distribution from Section 2.3.2. Firstly, we consider multinomial delays as in (11) and denote the resulting models by the suffix *M* (i.e., *NegBin-LM* and *NegBin-QM* ). A potential shortcoming of this choice is that the multinomial distribution, has no free parameter to steer the degree of dispersion, making it similarly inflexible as the Poisson.

As an alternative we therefore consider a Dirichlet-multinomial distribution; see Stoner and Economou (2020) and Halliday (2025) for sophisticated constructions with several additional parameters. We here purposefully avoid introducing an additional parameter, and instead couple the overdispersion in the process and reporting modules in a way that leads to simple stochastic properties. Specifically, our definition of the *NegBin-LD* model is along the lines of the cluster-based splitting property (5)–(6), and reads

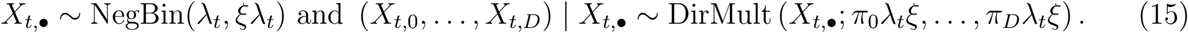

The *NegBin-QD* model is defined accordingly as

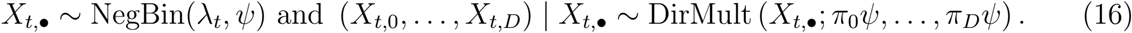

We note that Lawless (1994) arrives at the NegBin-QD model using a different construction involving a Poisson-gamma mixture (and without explicitly using negative binomial distributions). As we shall see in the next section, neither of the four resulting models is equivalent to the NegBin-X formulation from equation (12).

### 4.3 Preservation of desirable properties

We next discuss which of the desirable properties identified in Section 3.3 are preserved by the different NegBin parameterizations. A summary is given in Supplementary Table E.

#### (a) Conditional representation

By construction, all four models from Section 4.2 admit for a representation consisting of a process model for *X*_*t,•*_ followed by splitting across reporting delays. In the NegBin-L model we can moreover leverage equation (5) and note that it represents a *cluster-wise* delay mechanism,

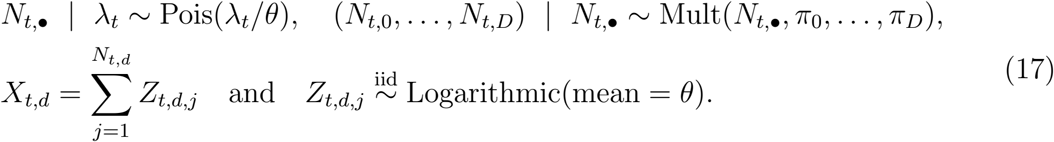

For the NegBin-X model, on the other hand, no such representation exists, as *X*_*t,•*_ does not generally follow any closed-form distribution. In fact, it holds that

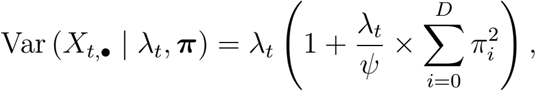

meaning that the variability of the process model depends on the reporting delay distribution. Also, the distribution of (*X*_*t*,0_, …, *X*_*t,D*_)| *X*_*t,•*_ is not of any standard form. In terms of its mechanistic interpretability, the NegBin-X model is thus less appealing.

#### (b) Marginal representation

The NegBin-X model obviously preserves this property. So does the NegBin-LD model, which due to the splitting property (17) implies

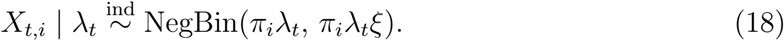

Likelihood evaluation is thus simple, and the model can be fitted in a GAM framework using standard software (provided the NegBin-L distribution is supported). The NegBin-QD model likewise implies independent negative binomial marginal distributions, as

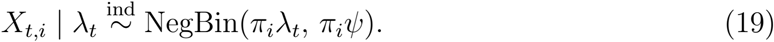

However, as this matches neither a NegBin-L nor a NegBin-Q regression model, general purpose regression functions cannot be used for fitting; see Supplementary Section F.2.1 for details. The NegBin-LM and NegBin-QM models likewise imply negative binomial marginal distributions for the cells of the reporting triangle. However, multinomial splitting does not lead to conditional independence (see Section 2.3.2).

#### (c) Continuous-time representation

The only model, that can be interpreted as a discretely observed continuous-time process is the NegBin-LD model. The construction of the extended process is based on the cluster-wise delay mechanism of the negative binomial distribution from equation (17). While we defer technical details to Supplementary Section C.2, the principle is as follows: clusters of cases occur according to an inhomogeneous Poisson process (with the intensity process *m*(*t*) again a suitable step function). The case numbers per cluster independently follow logarithmic distributions, and continuous-time reporting delays are drawn per cluster. The number of cases occurring and being reported in time intervals delimited by the integer numbers then adhere to the NegBin-LD model.

#### (d) Calibrated nowcasts under overdispersion

This aspect ultimately requires empirical assessments, which we provide in Sections 5 and 6. However, there are plausibility arguments why certain models may be prone to issuing narrow or wide nowcast distributions. **Models likely to produce overly narrow nowcast intervals**. The NegBin-LM and NegBin-QM models are not expected to produce substantially more dispersed nowcasts than Poisson models. Assume a simplistic setting with a single time point *t*, a maximum delay of *D* = 1 and known reporting delay probabilities (*π*_0_, *π*_1_). We now use the Poisson-gamma mixture representation of the negative binomial distribution (see Supplementary Section D).

Assigning a gamma prior to *λ*_*t*_, the NegBin-QM model then implies

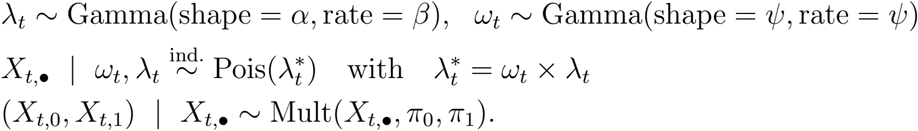

It is hence almost equivalent to the Poisson-multinomial model, the only difference being that the rate 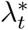 is assigned a prior resulting from the multiplication of two independent gamma distributed random variables. Essentially the same argument can be made for the NegBin-LM model. The posterior of *X*_*t,•*_ | *X*_*t*,0_, which is relevant for nowcasting, will be similar to that from a Poisson-multinomial model unless *X*_*t*,0_ is small, as this is the only case where the prior of 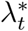 matters. In the remaining models this is different as a Dirichlet-multinomial reporting process or the direct assignment of a negative binomial distribution in (12) adds variability to the conditional distributions of 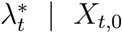 and 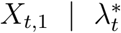.

#### Models likely to produce overly wide nowcast intervals

The marginal representation (12) suggests that the NegBin-X formulation may be particularly susceptible to excessive nowcast variances. The reason is that the size parameter takes the same value *ψ* for all reporting delays. Occasional poor model fits in low-count cells (typically those for long delays) may then cause the variability implied for high-count cells to explode. The NegBin-LD and NegBin-QD may handle this more gracefully.

## 5 Case study

### 5.1 Data: SARI hospitalizations in Germany and ILI cases in the US

To explore the properties of the different negative binomial nowcasting models empirically, we apply them to two different datasets previously studied in the literature: weekly incidences of hospitalizations due to severe acute respiratory infections (SARI) in Germany (Wolffram et al., 2023) and weekly notifications of influenza-like illness (ILI) cases in the United States (McGough et al., 2020). The SARI data have been collected within the ICOSARI sentinel system operated by Robert Koch Institute (Buda et al., 2017) and are publicly available via the RKI GitHub repository (https://github.com/robert-koch-institut/SARI-Hospitalisierungsinzidenz). The ILI data are based on reports from the US Outpatient Influenza-like Illness Surveillance Network (ILINet) and were retrieved through the DELPHI epidemiological data API using the `epidatr R` client (Farrow et al., 2015). The weekly incidence time series from both data sets are shown in Figure 1, along with a display of the reporting delay structure over time. While both indicators follow clear seasonal patterns, the reporting delay distribution is relatively stable with the exception of weeks around Christmas in the SARI data.

**Figure 1:**
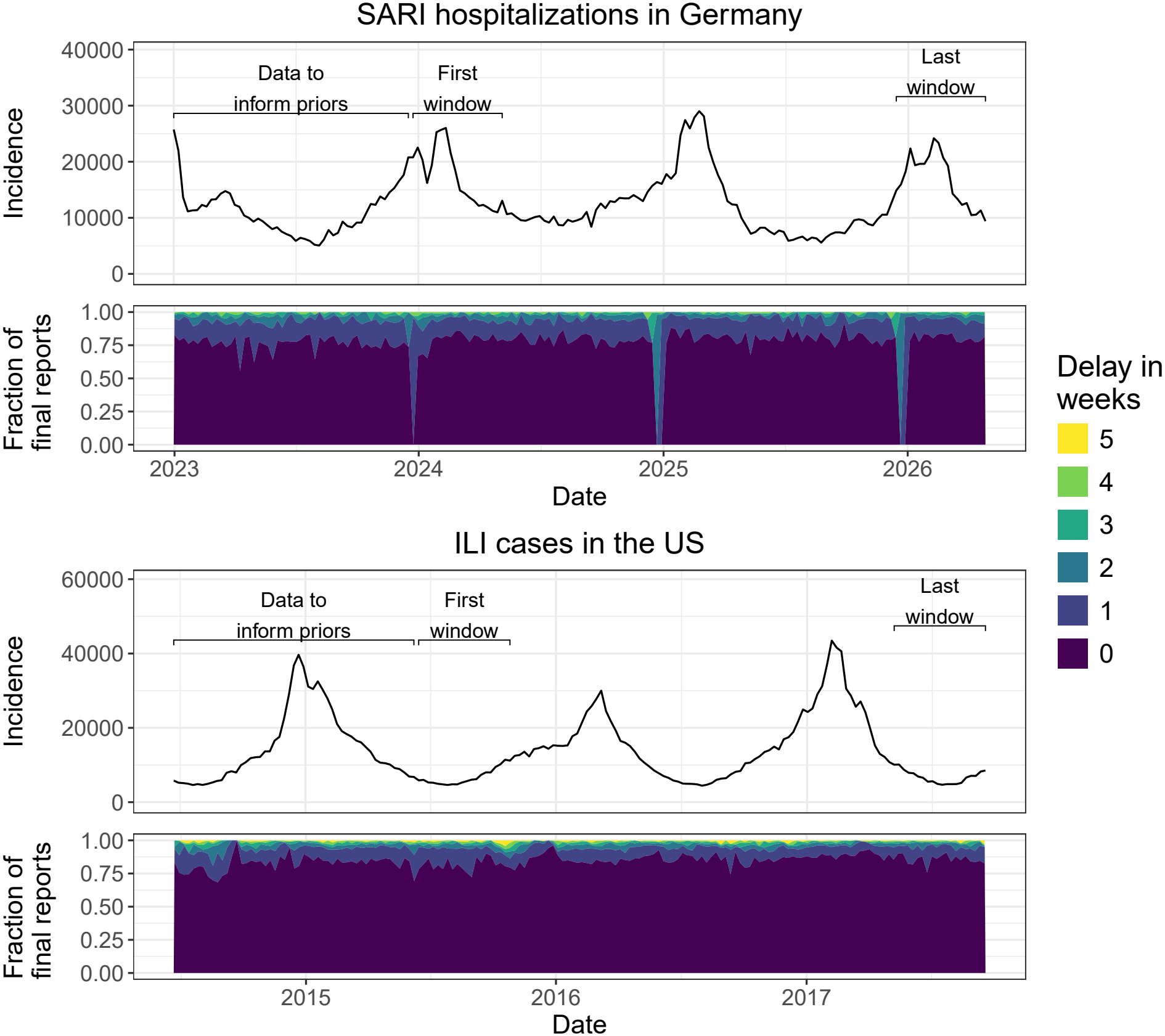
SARI hospitalization incidence in Germany from January 2023 to April 2026 (top) and the ILI cases in the US from June 2015 to September 2017 (bottom). Braces in the top panel of each subfigure highlight the part of the trajectory used to inform prior distributions, as well as the first and last nowcasting windows. The bottom panel of each subfigure displays the delay distribution over time.

### 5.2 Nowcasting period and partition of training data

We consider a slightly idealized nowcasting setting where a preprocessing step (Wolffram et al., 2026) is performed to eliminate occasional negative entries in the reporting triangles and delays are restricted to a maximum of *D* = 4 weeks for the SARI data and *D* = 5 for the ILI data (the 95% and 90% quantiles of the actual delay distributions, respectively).

Although our analysis is retrospective, we carefully mimic an operational setting by using only information that would have been available in real time. This is achieved through a rolling window approach. In each week, data from the 20 most recent weeks are used to fit nowcasting models and generate predictive distributions (with the last rows of the reporting triangle yet incomplete). In the SARI case study, windows containing the Christmas period exclude observations affected by the missed data release and subsequent compensation effects; see Supplementary Section G.1. For each data set, the time period covered by the reporting triangle is split into two parts, see Figure 1. The first segment (1 January 2023 to 17 December 2023 for SARI, 23 June 2014 to 8 June 2015 for ILI) is used to construct prior distributions for the Bayesian models; see Supplementary Section F.1.1. The second part (24 December 2023–26 April 2026 for SARI, 15 June 2015, to 18 September 2017 for ILI) is used for the main analysis. In both cases this leaves 100 weeks for validation (after exclusion of the Christmas weeks for SARI).

### 5.3 Results

In the following, we present results from all models side by side. The Poisson, NegBin-X and NegBin-LD formulations were implemented using both the random walk and the spline model.

To distinguish between them, we append the suffixes”-RW” and “-GAM”. For the NegBin-QM, NegBin-LM and NegBin-QD models, we drop the suffix, as only the RW model is available.

#### 5.3.1 Visual inspection of nowcasts

Figure 2 shows example nowcasts for the SARI data from February 2025 and ILI data from October 2016. The NegBin-QM, NegBin-LM, and Poisson models produce extremely narrow prediction intervals that are barely visible. The NegBin-QD and NegBin-LD nowcasts look similar, producing prediction intervals of moderate width, whereas the NegBin-X model yields visibly different point nowcasts and considerably wider prediction intervals at nowcasting horizon 0. Figure 3, which displays the same-week nowcasts for all considered weeks, shows that these are general patterns. Results for other horizons are shown in Supplementary Figures S1 (SARI) and S2 (ILI).

**Figure 2:**
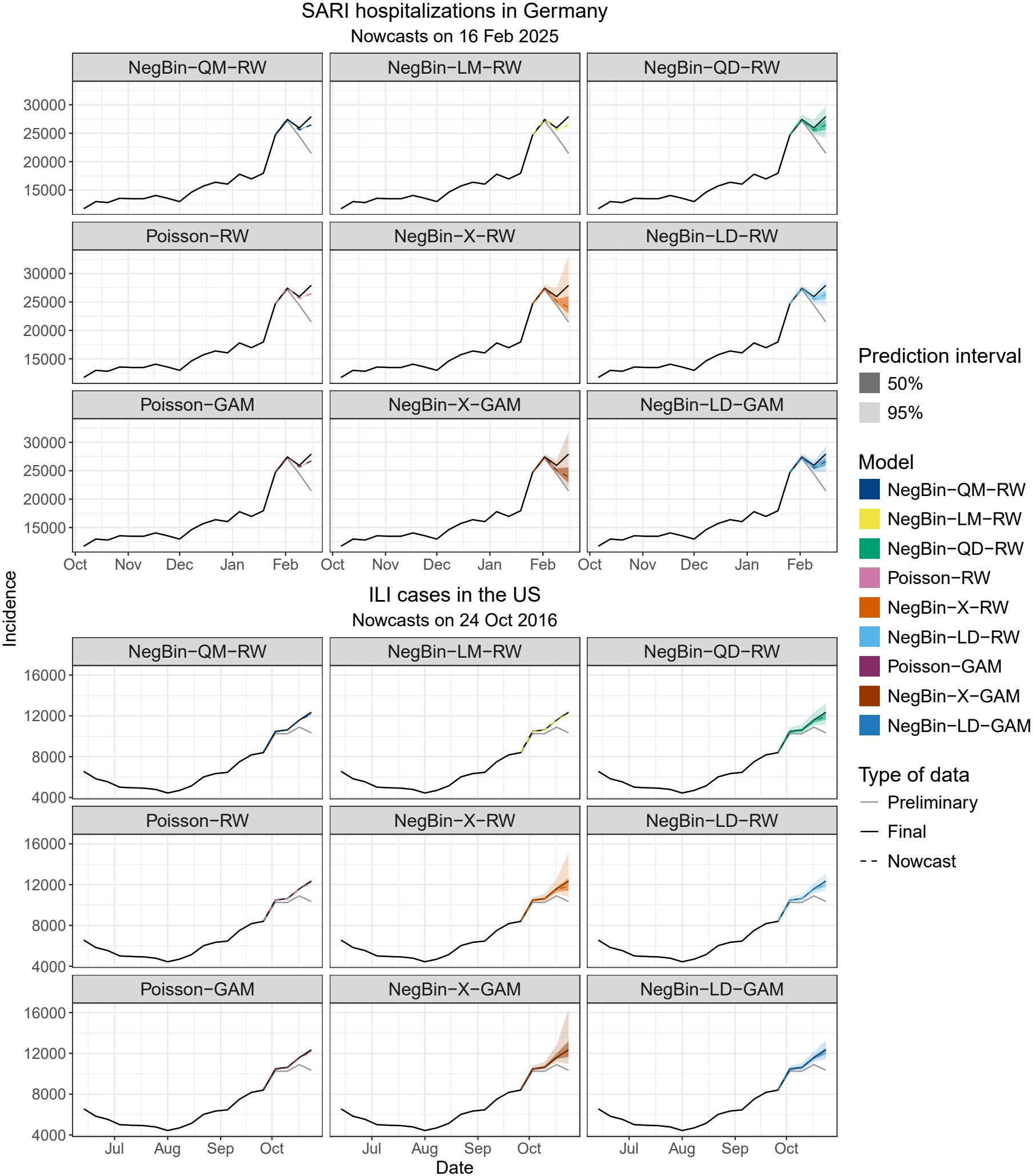
Example of nowcasts of SARI hospitalizations and ILI incidence. The black and gray curves represent the final and preliminary data respectively. Only data used for the model fitting in the corresponding window are plotted.

**Figure 3:**
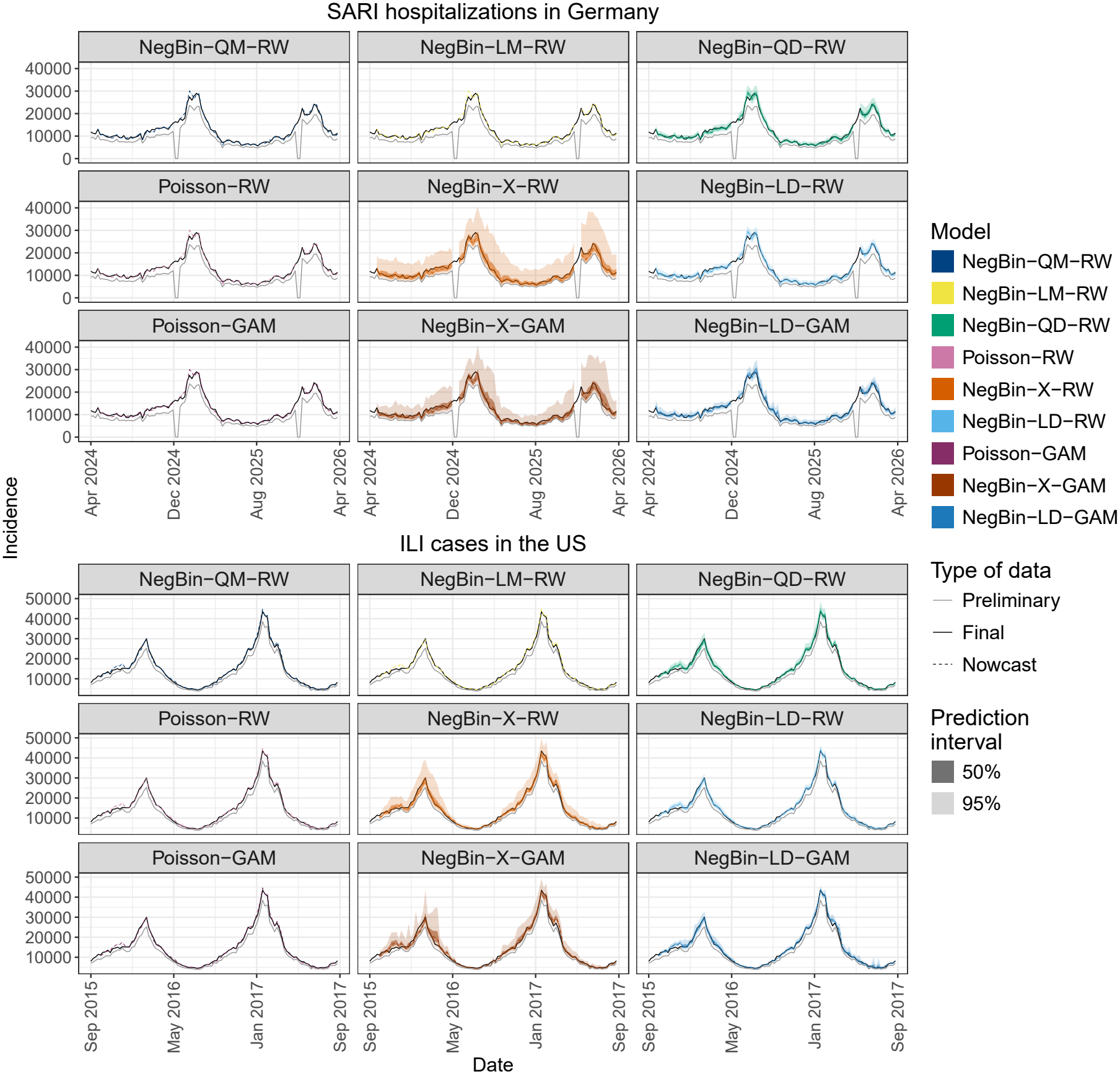
SARI hospitalizations incidence from April 2024 to April 2026 (included) and ILI incidence in the US from September 2015 to September 2017 (included) for all 100 nowcasting targets, together with nowcasts at horizon 0. The discontinuations in the SARI nowcasts correspond to Christmas weeks, when no nowcasts are issued.

#### 5.3.2 Prediction interval coverage

The patterns described above are reflected in the empirical coverage results summarized in Figure 4. The NegBin-QM, NegBin-LM and Poisson-GAM models are omitted as their coverage is similarly low as for the Poisson-RW model (mostly *<* 25% for the 95% intervals; see Supplementary Figures S3 and S4).

**Figure 4:**
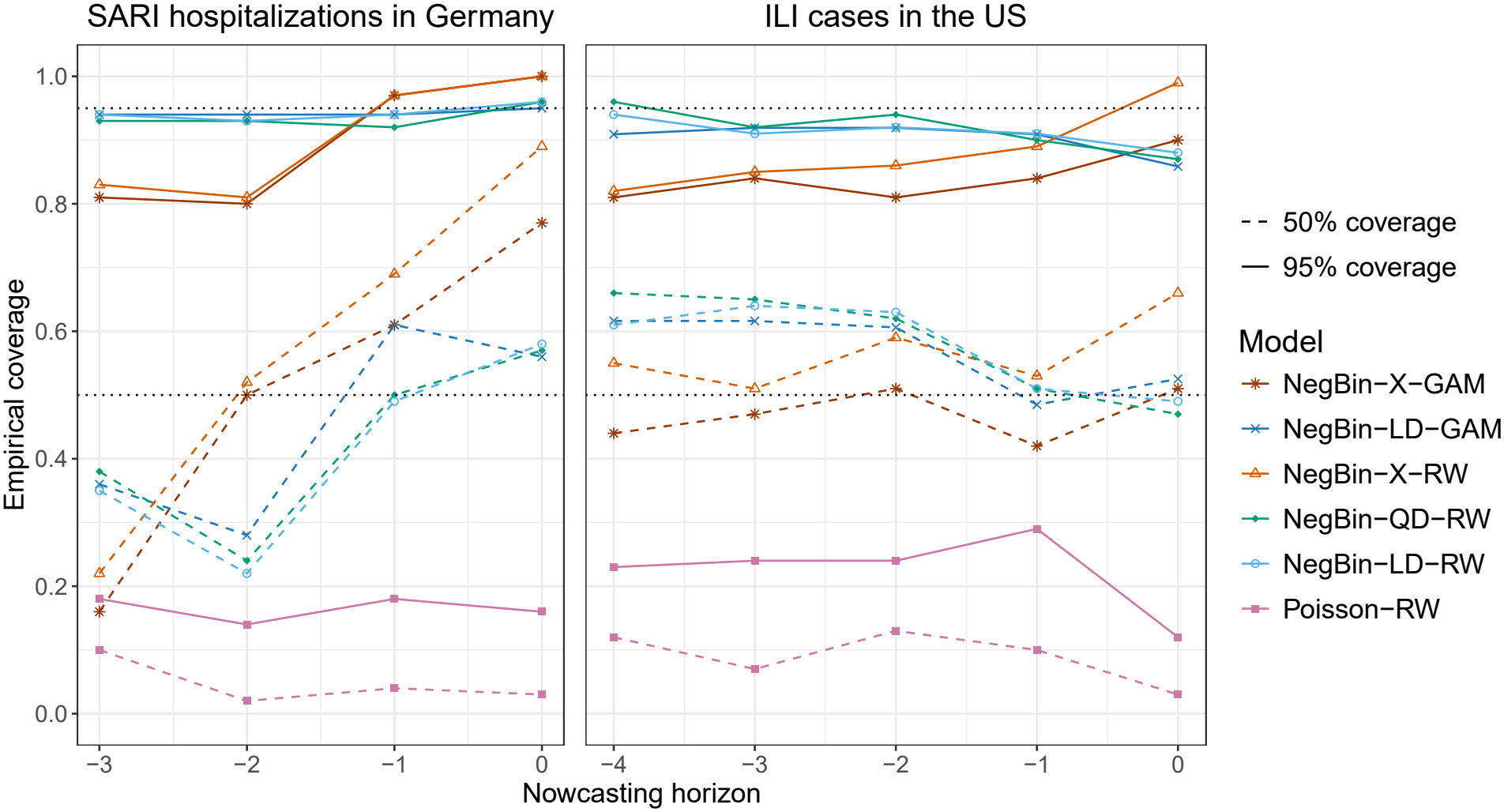
Empirical coverage of the 50% and 95% prediction intervals of selected models. The x-axis corresponds to different nowcasting horizons, where 0 denotes the current week and the negative numbers corresponds to nowcasts for the given number of weeks prior.

For the SARI data, both NegBin-X models undercover at horizons − 3 and − 2, and strongly overcover at horizon 0, reaching 100% for the 95% nominal level and more than 75% coverage for the 50% nominal level. In the ILI dataset, the NegBin-X-RW model exhibits a similar pattern, while the NegBin-X-GAM model has lower coverage across horizons. We discuss the differences between the RW and GAM versions in detail in Supplementary Section I.1.

The NegBin-QD and NegBin-LD models achieve the best calibration of 95% intervals for the SARI data. In the ILI dataset, they undercover, but without falling below 85% coverage. This tendency can be partly explained by a time period in December 2015 with an unusually high number of zero reports (see Figure 3). For the 50% level, performance is less satisfactory: coverage is close to the nominal level at horizons 0 and − 1, but the models either strongly undercover (SARI), or overcover (ILI) at horizons further in the past.

#### 5.3.3 Score-based evaluation

The differences in uncertainty quantification also translate to the average CRPS results shown in Figure 5. We omit the Poisson-GAM, NegBin-QM, and NegBin-LM models, as they are very similar to the displayed Poisson-RW model (see Supplementary Figures S5 and S6).

**Figure 5:**
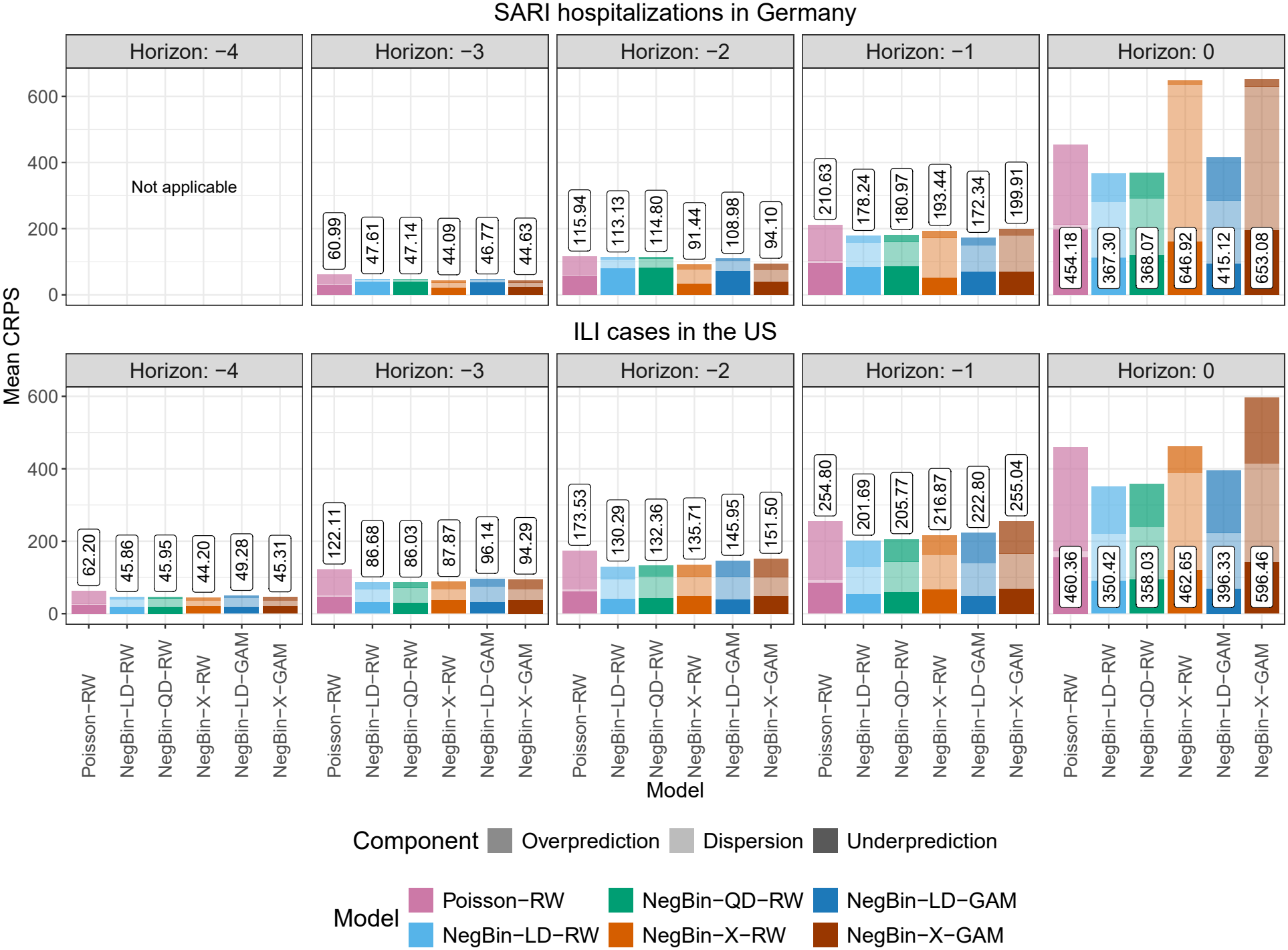
Average CRPS of the models fitted to the SARI hospitalization data and ILI incidence data. The CRPS values are averaged over 100 rolling windows and decomposed into dispersion, overprediction, and underprediction components, represented by vertical bars of different transparency.

The Poisson model is the worst or among the worst-performing models due to its large overprediction and underprediction components. The NegBin-QD and NegBin-LD-RW models achieve strong relative performance in both studies, especially at horizons −1 and 0, which are the most relevant for assessing epidemiological trends. At these horizons, most notably 0, the score of the NegBin-X models is inflated by the large dispersion component, making them the worst-performing models (even falling behind the Poisson). At horizons − 4, − 3 and −2, there are no clear patterns, apart from horizons −2 and −3 in the SARI case study, where the NegBin-QD and NegBin-LD-RW models have a large underprediction component and are outperformed by the other models (see Supplement G.6 for a discussion of this pattern). We note that these horizons are of less practical interest as only a small fraction of delayed reports remains to be predicted.

## 6 Simulation study

### 6.1 Simulation setup

We conduct a simulation study to assess whether the patterns observed in the previous section persist in a controlled setting, where one observation model matches the data-generating model, while the others are misspecified. We here opt for a hybrid design where the trajectory for {*λ*_*t*_} is based on real data; specifically, we obtain it as a moving 3-week average of the SARI data (October 2014–September 2025). We assumed a maximum reporting delay of *D* = 3 weeks and delay probabilities (0.5, 0.3, 0.15, 0.05). Reporting triangles were generated conditional on {*λ*_*t*_} under mechanisms NegBin-X (1*/ψ* = 0.04), NegBin-QD (1*/ψ* = 0.01) and NegBin-LD (1*/ξ* = 100). The three overdispersion parameters were chosen manually to yield plausible trajectories with a moderate degree of overdispersion. In addition, we consider a NegBin-X scenario with reporting irregularities. There, the counts in the last two delay columns were swapped with probability 0.2. This mechanism is loosely based on empirical patterns found in the SARI data (see Supplementary Section G.2).

While the computational costs of individual model runs are moderate (a few seconds for GAM models, *<* 1 minute for RW), they compound across windows and model variants. We therefore only consider a single long trajectory, comprising 500 rolling windows, (approximately eleven seasons; see Figure S21 of the Web appendix). As in the case studies, we use 32 rolling windows preceding the main analysis to determine priors for the Bayesian models.

### 6.2 Results

Visual inspection of the simulation results (Supplementary Section H.2) yields similar patterns as in Figures 2 and 3, though somewhat less distinctive. Nowcast intervals are narrow for Poisson and NegBin-LM/QM models, of medium width for NegBin-LD/QD and wide for NegBin-X.

Empirical coverage of selected models in the four scenarios is summarized in Figure 6 (see Supplementary Figure S30 for the remaining ones). As expected, random walk models matching the data-generating process are generally well calibrated. Correctly specified random walk models also reach the lowest CRPS values (Supplementary Figure S31). Coverage and CRPS of the GAM-based models is slightly worse, largely because they tend to overestimate during periods of seasonal decline. This tendency was also visible in the case studies and we discuss it in detail in Supplementary Section I.2.

**Figure 6:**
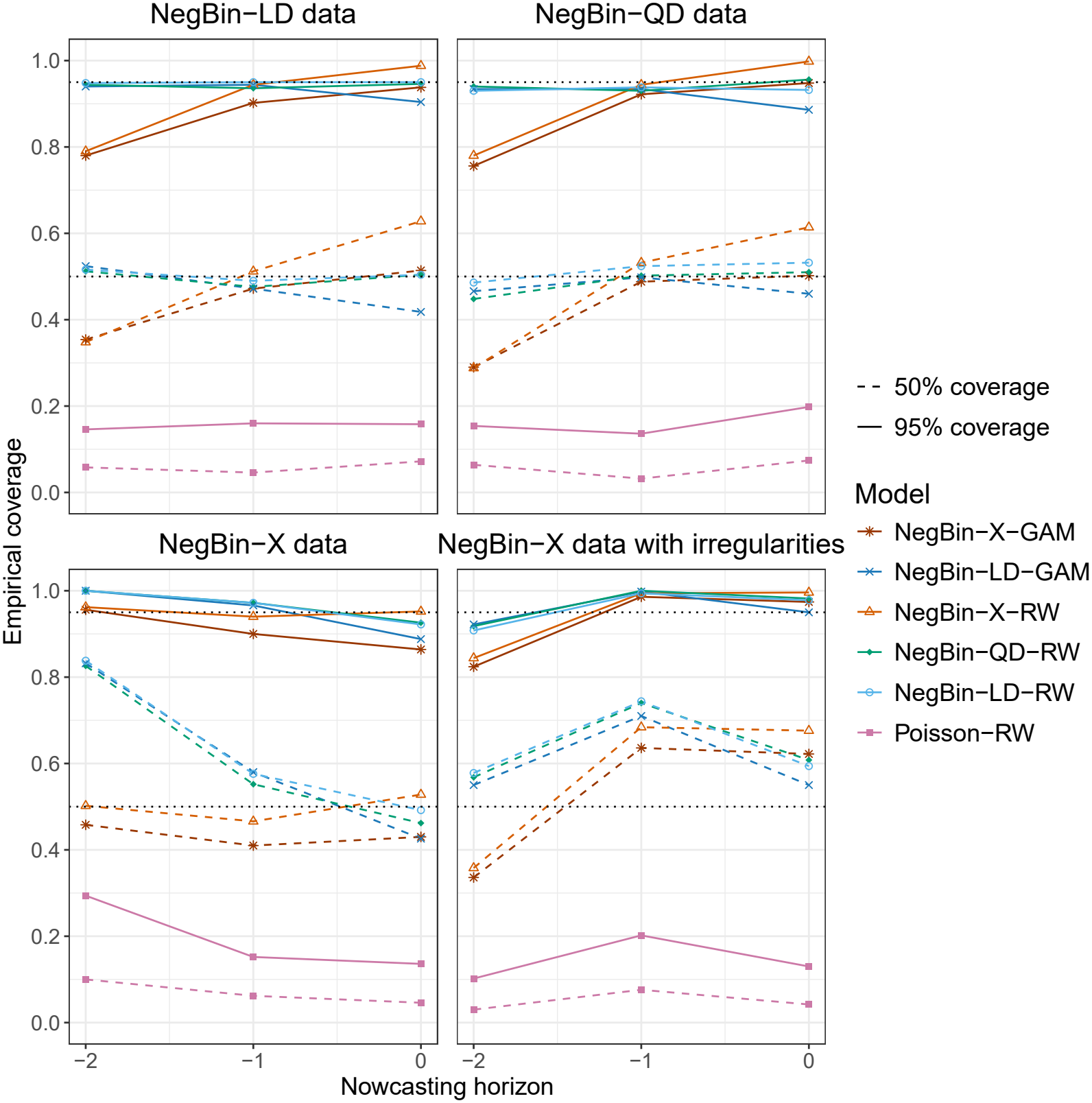
Empirical coverage of the 50% and 95% prediction intervals of selected models. Panels correspond to different data-generating processes. The x-axis corresponds to nowcasting horizons, where 0 denotes the current week and −2 corresponds to nowcasts for two weeks prior.

When data come from the NegBin-QD and NegBin-LD models, the NegBin-X-RW model exhibits slight overcoverage at horizon 0 and insufficient coverage for horizons further in the past. This matches the patterns observed in the real-data study, suggesting these may be closer to a NegBin-L mechanism. A reversed trend emerges for the NegBin-QD and NegBin-LD models when the NegBin-X observation model is the true data generating process.

In the NegBin-X scenario with reporting irregularities, none of the models achieves fully satisfactory coverage. Despite being close to the data-generating process, the NegBin-X model strongly overcovers at horizon 0 weeks and undercovers at -2 weeks. This confirms our hypothesis from Section 4.3 that in this model, excess variability in the low-count cells propagates strongly to the nowcast involving high-count cells. Despite the mismatch in the mean-variance relationship, the coverage of the NegBin-LD and NegBin-QD models is overall closer to nominal, and their CRPS is lower (Supplementary Figure S31). This suggests they are a better choice if occasional irregularities occur in low-count cells, which we observed especially in the SARI data (see illustrative example in Supplementary Section G.2).

## 7 Discussion

We argued that in infectious disease nowcasting, the choice of observation model and specifically the exact parameterization of a negative binomial assumption, has a substantial impact on uncertainty quantification. We introduced a systematic framework that separates the model for the dynamics of the total case counts *X*_*t,•*_ from the reporting delay distribution and we demonstrate that the latter is particularly important for the ability of the model to capture overdispersion.

The NegBin-X model, arguably the most widely used negative binomial specification in nowcasting applications, does not admit such separation. In our empirical studies, it consistently overestimated the uncertainty of the nowcasts at the most recent nowcasting horizons, especially, when reporting irregularities were present in the low-count cells of the reporting triangle. In contrast, NegBin-QD and NegBin-LD models showed to be more robust, issuing reasonably calibrated nowcasts at these horizons. Of these two, the NegBin-LD model offers more attractive theoretical properties and is more straightforward to implement using standard software. We therefore view NegBin-LD as a good default choice for a negative binomial observation model.

However, we note that the choice of prior distribution for the dispersion parameter in the NegBin-LD model is not straightforward. Due to the linear mean-variance relationship, the dispersion parameter can vary by several orders of magnitude depending on the scale of the data. In our studies, we determined the prior empirically based on historical data and the spline-based model. We also explored a simpler alternative based on rescaling the NegBin-X prior, which is easier to specify, via variance matching (Supplementary Section F.1.1). We repeated both case studies using this method to choose the prior distribution of the NegBin-X, NegBin-LD and NegBin-QD models and the results were in agreement with those reported here (see Supplementary Section G.9). For the NegBin-LD model, however, the rescaling method still requires an estimate of the expected magnitude of the observations. In settings with little or no historical data, this complicates the separation between prior and likelihood information. In such cases, frequentist inference as available for spline-based models may be preferable.

A limitation of our comparative study is that we intentionally restrict ourselves to relatively simple nowcasting models, both in terms of the mean model and the reporting delay process. This is motivated by a desire to keep model fitting stable and computation times moderate. More sophisticated specifications of the mean process or the reporting mechanism may affect the relative performance of the models. Concerning their interplay, Stoner and Economou (2020), Stoner et al. (2023), and Halliday (2025) argue for modeling the reporting process conditionally on the total counts *X*_*t,•*_ with a strict separation between the total incidence dynamics and the reporting process.

This notably leads to the introduction of two separate overdispersion parameters. Our NegBin-LD and NegBin-QD models use only one dispersion parameter, and the model parameters are set in a specific way, such that the conditional model collapses to a marginal one for the partial counts *X*_*t,d*_. While this is advantageous from the likelihood tractability perspective, the use of a single dispersion parameter conflates different sources of variability. In the NegBin-LD model this may be motivated by a mechanism where both infections and reporting occurs in clusters. Whether this is an appropriate assumption in practice, however, depends on specificities of the application. A systematic comparison with the Generalized-Dirichlet model by Stoner and Economou (2020) would be a natural next step. This should involve both the predictive performance and computation times. As of the time of writing, however, the corresponding software implementation still seems to be under development Halliday (2025).

As a practical recommendation, we argue that R packages which currently employ the pragmatic NegBin-X parameterization should include an argument to switch to the NegBin-LD parameterization. We implemented this feature for the `epinowcast` R package (Abbott et al., 2025) in collaboration with its maintainers. As this extension only concerned the observation process, it was straightforward to implement, which we expect to also be the case for other frameworks.

## Data Availability

All data produced are available online at https://github.com/barbora-sobolova/nowcastnegbin.

## Reproducibility

The repository https://github.com/barbora-sobolova/nowcastnegbin/ contains code and data to reproduce our analyses.

## AI statement

Generative AI tools were used during the preparation of the manuscript as follows. Coderabbitai https://github.com/apps/coderabbitai was used for automated code review. Text editing was assisted by Microsoft Copilot powered by the GPT-5 chat model. The authors reviewed all generated content and take full responsibility for the final text.

## A An illustration of a reporting triangle

**Table S1:** An example of the reporting triangle at time *T* with maximum delay *D* = 3.

|  | Delay in weeks |  |  |  |
| Week | 0 | 1 | 2 | 3 |
|---|---|---|---|---|
| *T* − 3 | *X*<sub>*T*−3,0</sub> | *X*<sub>*T*−3,1</sub> | *X*<sub>*T*−3,2</sub> | *X*<sub>*T*−3,3</sub> |
| *T* − 2 | *X*<sub>*T*−2,0</sub> | *X*<sub>*T*−2,1</sub> | *X*<sub>*T*−2,2</sub> |  |
| *T* − 1 | *X*<sub>*T*−1,0</sub> | *X*<sub>*T*−1,1</sub> |  |  |
| *T* | *X*<sub>*T*,0</sub> |  |  |  |

## B Details on the negative binomial distribution

### B.1 NegBin-L as a compound Poisson distribution

In Section 2.3.2, we state that the NegBin-L distribution can be represented as a compound Poisson distribution. In the following we provide the details about this representation.

The number of clusters *N* follows the Poisson distribution and *Z*_*j*_ is the number of individuals within cluster *j. Z*_*j*_ follows the logarithmic distribution, which is usually parametrized by probability *a* (Johnson et al., 2005):

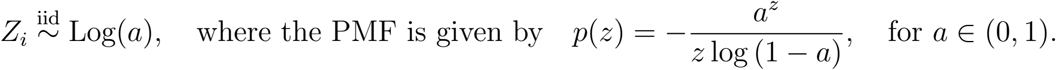

Here we are more interested in the mean of *Z*_*j*_ given by

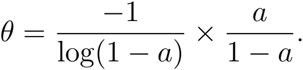

Setting

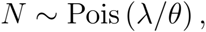

the resulting sum

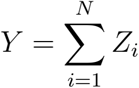

follows the NegBin-L distribution with mean *λ*. If we set *a* = *ξ/*(*ξ* +1), then we obtain relationship (4):

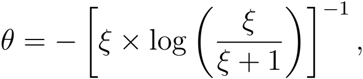

and the PMF of *Y* is given by:

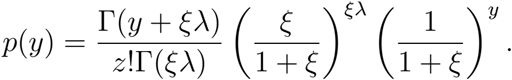

### B.2 Dirichlet-multinomial splitting property

The splitting property of the NegBin-L distribution from (5) naturally emerges from the Poisson splitting property combined with the clustering interpretation. Suppose that

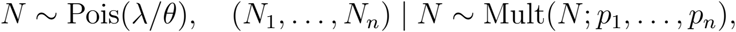

then 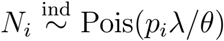. Since the compounding 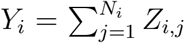 with 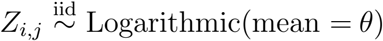 is applied to each *N*_*i*_ independently, it holds that 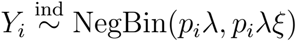.

To verify the representation (6) of the same splitting property we use its Poisson-gamma mixture interpretation. We start by noting that the independent negative binomial counts

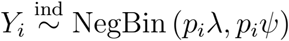

can be expressed as independent Poisson random variables *Y*_*i*_ with the rates multiplied by independent (though not identically distributed) random effects *ω*_*i*_:

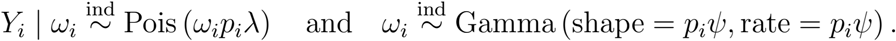

Properties of the gamma distribution imply

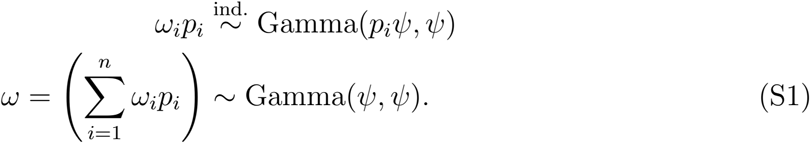

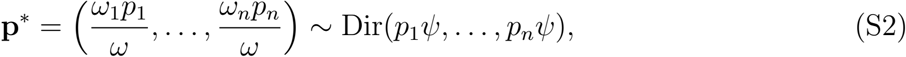

where *ω* and **p**^*∗*^ are stochastically independent.

We now work our way back, starting from the notion that with 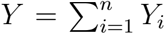, the additivity and splitting properties of the Poisson distribution imply

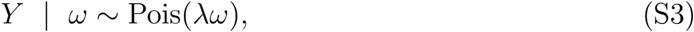

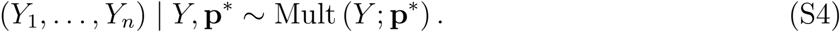

Integrating out *ω* in (S3) gives

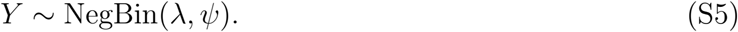

Due to its independence of *ω*, **p**^*∗*^ is also independent of *Y* . Since *Y* | *ω* ∼ Pois(*λω*), the random variable *Y* depends on the latent gamma variables only through *ω*. Because **p**^*∗*^ is independent of *ω*, it follows that **p**^*∗*^ and *Y* are independent. We can hence re-order the above building blocks as follows in order to generate the *Y*_*i*_:

1. Sample *Y* from (S5).
2. Sample **p**^*∗*^ from (S2).
3. Sample (*Y*_1_, …, *Y*_*n*_) from (S4).

Summarizing the second and third step into a Dirichlet-multinomial distribution, we arrive at our statement from equation (6).

## C Nowcasting model as a continuous-time process

In Sections 3 and 4.2, we argued, that the Poisson and NegBin-LD nowcasting models can be viewed as a continuous-time processes observed in discrete time. In this section we provide additional details and an illustrative example to strengthen the intuition.

### C.1 Poisson model as a continuous-time process

Let *m*(*t*) denote the intensity of an inhomogeneous Poisson process {*N* (*t*), *t* ≥ 0}, which we assume to be piecewise constant between integer time points. The increments *N* (*t*) − *N* (*t* − 1) are independent and Poisson distributed with mean *λ*_*t*_ := *m*(*t*). Consequently, for each *t*, the row sum *X*_*t*_ of the reporting triangle can be interpreted as the numbers of events occurring within the interval (*t* − 1, *t*], and it is Pois(*λ*_*t*_) distributed.

For the events occurring during (*t* − 1, *t*], we now denote the continuous event times by 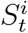 and the continuous delays by 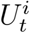 for *i* = 1, …, *X*_*t*_. We note that the event-times are not ordered in any way and *i* is simply an index to distinguish the different events. The continuous delays independently follow a distribution *F*_*U*_ with non-negative support. The exact time of the report for the *i*-th event is 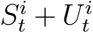. When the process is observed in discrete time, the discrete reference time is *t* and the discrete reporting delay is 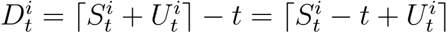.

To derive the distribution of 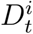, we note that given *X*_*t*_, the event times 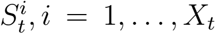 are independently uniformly distributed on [*t* − 1, *t*]. Equivalently, 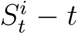 is uniform on [−1, 0]. The discrete-time delay 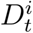 hence follows a discretized version of the convolution of a Unif(−1, 0) distribution and *F*_*U*_ . Specifically, we have

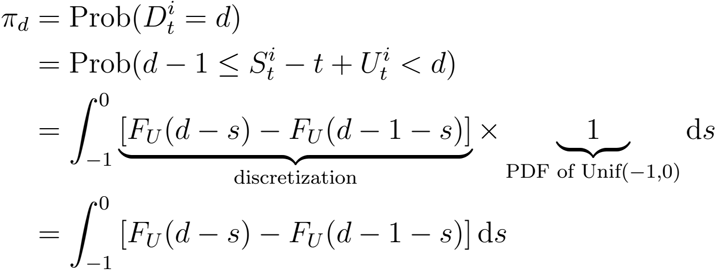

As the delays are independent across events, the overall delay process can be described by the multinomial distribution from (11).

### C.2 NegBin-LD model as a continuous-time process

The continuous-time representation of the NegBin-LD model follows from the compound Poisson formulation of the NegBin-L distribution. Let *m*_NB1_(*t*) = *m*(*t*)*/θ* denote a Poisson process intensity where *m*(*t*) corresponds to the intensity of the continuous Poisson nowcasting model. Suppose that at each point *T* of the Poisson process, a cluster of infections is created with the size of the cluster following the logarithmic distribution with mean *θ*. We assume that the cluster size is independent across all clusters. If all individuals within the same cluster share the reporting delay, then the number of clusters between times *t* − 1 and *t* and reported with delay *d* independently follows the Poisson distribution with mean *λ*_*t*_*π*_*t*_*/θ*. By the compounding property, the number of infections *X*_*t,d*_ follows the NegBin-L distribution:

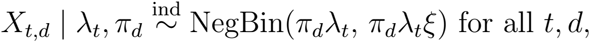

with *ξ* and *θ* linked via relationship (4).

## D Poisson-gamma mixture representation of nowcasting models

In Section 4.3 part (d) of the main text, we sketched why we do not expect the NegBin-LM and NegBin-QM to capture overdispersion well based on their Poisson-gamma mixture representation. In fact, all nowcasting models can be expressed in this way.

Let *ω*_*t,i*_ be a gamma distributed random effect corresponding to the *t*-th row and *i*-th column of the reporting triangle and we assume:

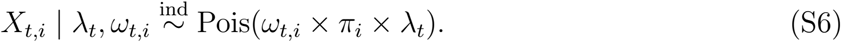

The difference between the models lies in the assumptions we make about the random effect. For the NegBin-QD and NegBin-LD models, we the random effects *ω*_*t,i*_ are independent for all *i* = 0, …, *D*. Setting the gamma distribution as:

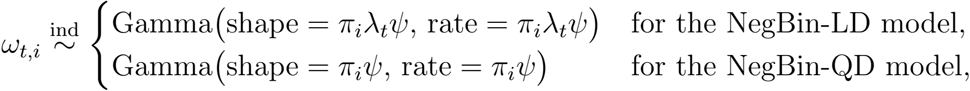

we obtain the corresponding negative binomial distribution for *X*_*t,i*_.

The formulation of the NegBin-LD model using the random effects was discussed in Guimarães and Lindrooth (2007), where the results of Mosimann (1962) regarding the Dirichlet distribution were used to justify this formulation. For the NegBin-QD model, we use the same arguments as in Section B.2.

As opposed to the NegBin-QD and NegBin-LD models, where each cell of the reporting triangle had its own random effect, in the NegBin-QM and NegBin-LM models, there is only one random effect *ω*_*t*_, that is shared across all cells in a row. This corresponds to the fact, that the multinomial delay distribution is less flexible than the Dirichlet-Multinomial one. The gamma distribution is then set as follows.

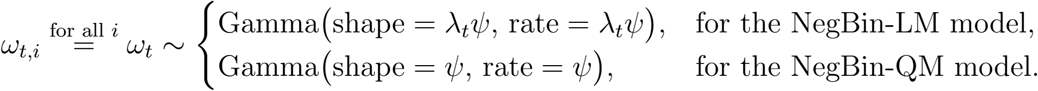

Also the NegBin-X model can be expressed as a Poisson-Gamma mixture with the random effect distributed as

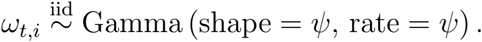

Notably, the random effect distribution of the NegBin-X and NegBin-QM models are identical. Consequently the individual cells *X*_*t,i*_ follow the same distribution:

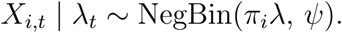

However, in the NegBin-QM model, the random effect *ω*_*t*_ is shared, so the cells *X*_*t,i*_ are not independent in contrast to the NegBin-X, where each cell has its own random effect *ω*_*t,i*_.

## E Summary table of desirable properties of the observation models

**Table S2:** Overview of preservation of desirable properties by the five negative binomial observation models.

|  | Model |  |  |  |  |
| Property | NegBin-X | NegBin-QD | NegBin-LD | NegBin-QM | NegBin-LM |
|---|---|---|---|---|---|
| Conditional representation | no | yes | yes | yes | yes |
| Marginal representation | yes | yes | yes | no | no |
| Continuous-time represen-tation | no | no | yes | no | no |
| Calibration under overdis-persion | yes | yes | yes | no | no |

## F Details on model implementations

### F.1 Latent stochastic process

For the random walk model, posterior inference is performed using Hamiltonian Monte Carlo (HMC) in the STAN framework via the `cmdstanr` library in `R` (Gabry et al., 2026). In all our analyses, we ran four parallel chains, each consisting of 1000 warm-up iterations followed by 1000 sampling iterations. As Hamiltonian Monte Carlo does not support models with discrete latent states, the observation model could not be implemented using the conditional formulation. For the Poisson, NegBin-X, NegBin-QD and NegBin-LD models, we exploited the marginal model representation of *X*_*t,d*_ as (conditionally) independent counts. The NegBin-QM and NegBin-LM models were implemented using their equivalent Poisson-gamma mixture formulations (see Supplementary Section D).

#### F.1.1 Prior distribution selection

The latent stochastic process for {*λ*_*t*_} is specified as an exponential random walk:

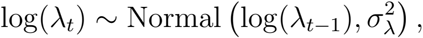

where the standard deviation *σ*_*λ*_ and the initial value *λ*_0_ use the same prior as the default option from the Epinowcast framework (Abbott et al., 2025):

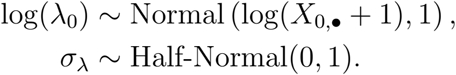

The remaining parameters of the nowcasting model are the dispersion parameter of the negative binomial distribution, and the vector of the delay probabilities ***π***. To inform their prior distribution, we use historical data from 32 rolling windows, which corresponds to approximately one year of data.

The prior distribution for the reporting delay probabilities is specified as

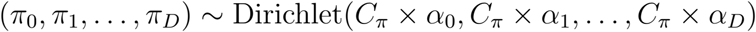

under the constraint 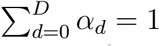. Values of *α*_*d*_ are computed as the average proportions of cases observed at each delay over the prior elicitation period. The scale parameter *C*_*π*_ must be chosen to control the degree of informativeness of the prior. In our analyses in particular, we set *C*_*π*_ = 4, but this value can be varied as a part of a sensitivity analysis to confirm that this choice has only a minor effect on the resulting posterior distributions. Results of the case study for *C*_*ψ*_ ∈{ 1, 16} are shown in Supplementary Section G.8.2.

Setting a suitable prior for the dispersion parameter is more subtle, as the choice can affect the uncertainty of the nowcasts. Since the NegBin-L and NegBin-Q parameterizations differ in how the variance scales with the mean, the posterior distributions of the parameters *ψ* and *ξ* often lie in substantially different regions of the parameter space. Assigning the same prior to both of them would impose different assumptions and different levels of informativeness.

We utilize the idea of a less flexible “base model”, where the prior distribution places more mass on the base model (Simpson et al., 2017). In our setting, the natural base model is the

Poisson distribution corresponding to 1*/ψ* →0 for NegBin-Q and 1*/ξ* →0 for NegBin-L. In the following, we propose two possible methods for specifying the prior of the dispersion parameter separately for each observation model. The first, arguably the more rigorous one, uses the spline model from Section 3.1.2 to extract information on the dispersion parameter from historical data. The alternative relies on a simple ad-hoc rescaling of a common default prior for the NegBin-X model.

#### Constructing a prior for the dispersion parameter using historical data and the spline model

For the analysis presented in the main text, we determine the priors empirically. As described in Section 5.2, we fit the spline model to 32 rolling windows preceding the main analysis. Only the Poisson, NegBin-LD and NegBin-X models can be fitted exactly using the spline-based approach. For the NegBin-QD model, an approximate, conceptually similar, model is fitted (see Supplement F.2.1). For the NegBin-QM model we reuse the prior of the NegBin-X model due to the same marginal distribution of *X*_*t,d*_. The NegBin-LM is assigned the prior of the NegBin-LD model due to the same mean-variance relationship.

Based on maximum likelihood estimates of the dispersion parameter, we specify the prior distribution for 1*/ψ* as log-normal, with location parameter *µ*_*ψ*_ and a scale parameter *σ*_*ψ*_ (here *ψ* represents a general dispersion parameter and can also be understood as the *ξ* parameter for the NegBin-L distribution). The calculation of these parameters is inspired by Rubin’s rules, which provide a way to combine estimates from multiple imputed datasets by incorporating both within-imputation and between-imputation variability (Rubin, 1987).

We use this technique to take into account the variability of the estimates within and between different rolling windows. The overall mean estimate is calculated as the average of the means across *K* rolling windows:

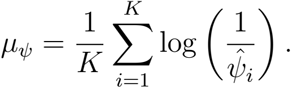

To obtain the scale parameter, we combine the average of the within-window variances with the between-window variance, adjusted for the number of windows. We then calculate the scale parameter of the log-normal distribution as the square root of the combined variance, which we additionally inflate by factor *C*_*ψ*_ ≥ 1 to make the prior distribution less informative:

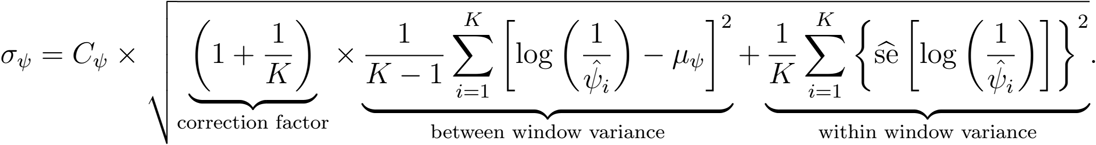

For simulations and both case studies, we set *C*_*ψ*_ = 3. Similarly as for the delay probabilities, we vary this parameter as a part of the sensitivity analysis. Results of for *C*_*ψ*_ ∈ {1, 9} are shown in Supplementary Section G.8.1.

#### Prior for the dispersion parameter using variance matching

As an alternative to empirically elicited priors, we consider rescaling the default prior used for the dispersion parameter *ψ*_*X*_ of the NegBin-X model in the `Epinowcast` package:

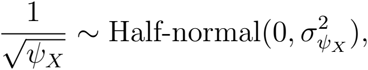

with 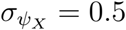. Our goal now is to rescale this prior to obtain suitable priors for the NegBin-QD and NegBin-LD models, which we do by matching the (conditional) variance of the total counts Var(*X*_*t,•*_ | *λ*_*t*_, ***π***). We begin by matching the variances of the NegBin-X and NegBin-QD models:

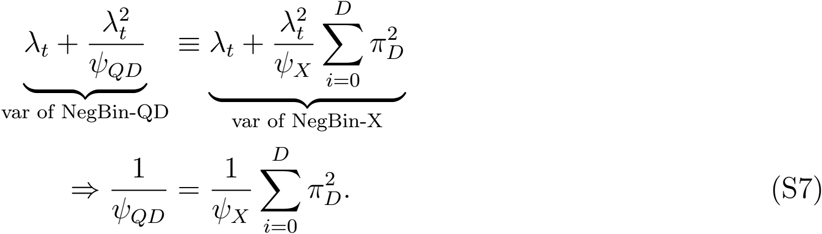

A tractable solution results by assuming uniform delay probabilities, i.e. *π*_*i*_ = 1*/*(*D* + 1) for all *i*, we get

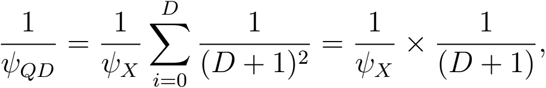

which translates to the NegBin-QD prior:

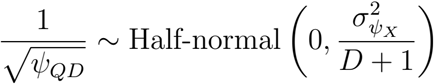

Recall that through (12) the NegBin-X model assumes the same overdispersion for all cells of the reporting triangle, while the overdispersion in the NegBin-QD model depends on the reporting delay (see (19)). This scaling can thus be interpreted as “averaging” the NegBin-X overdispersion over the reporting delays to better match the NegBin-QD distributional assumption.

To derive a prior for the NegBin-LD model, we match the NegBin-QD and NegBin-LD variances:

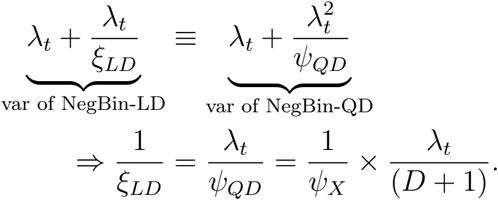

As noted by (Salmon et al., 2015, Sec 5.1), dispersion parameters with linear and quadratic mean-variance relationship can only be matched for a specific value of *λ*_*t*_. Similarly to their approach, we replace *λ*_*t*_ by a suitable “typical value” of 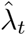. We then get the rescaled prior for *ξ*_*LD*_:

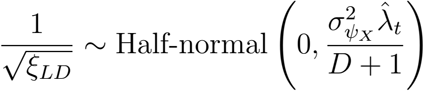

In practice we cannot avoid using the historical data completely, as 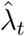 must be informed by the magnitude of the data. In our implementation, we set 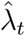 to the median of the total counts *X*_*t,•*_ over the prior elicitation period consisting of 32 rolling windows.

We refit the NegBin-X, NegBin-QD and NegBin-LD models using the alternative prior specification for the dispersion parameter. Results for both case studies are provided in Supplementary Section G.9.

### F.2 Details on the spline model implementation

We use the `gamlss2` framework to fit the spline-based model. Due to the inner workings of the package the implementation does not use formula (10) directly. Instead, we parametrize the model as follows:

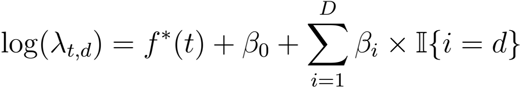

The correspondence between the coefficients *β*_*i*_ and delay probabilities *π*_*i*_ are

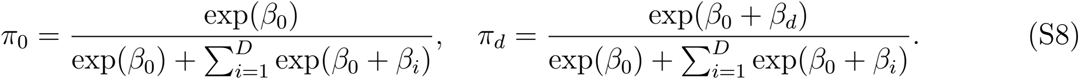

In the manuscript we simply write *λ*_*t*_ = exp [*f* (*t*)], while in the implementation, we have to take the scaling into account:

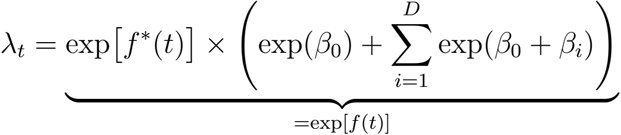

The effect of the calendar time, denoted by *f* ^*∗*^(*t*), on the mean the of partial reports *λ*_*t,d*_ is expressed as a linear combination of *K*_*T*_ B-spline basis functions *B*_*k*_(*t*)

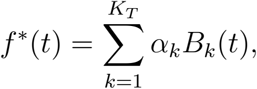

where the number of basis functions is specified as *K*_*T*_ = max{4, ⌊*T/*5⌋}, following van de Kassteele (2019). To control the smoothness of the estimated curve a standard penalization approach is applied. In particular, the integral of the square of the second derivative is used as the penalty. Model estimation including choosing the smoothing coefficient is performed via the backfitting algorithm (Stasinopoulos and Rigby, 2007).

The `gamlss2` framework does not provide direct access to the cross-correlation between the smooth and categorical terms. For this reason, we neglect this correlation and sample the parameters corresponding to the fixed effects and the smooth terms separately.

To construct the predictive nowcast distribution while accounting for parameter uncertainty, we use a Monte Carlo procedure (van de Kassteele, 2019). We re-sample model parameters 4000 times from a multivariate normal distribution based on the maximum likelihood estimates and inverse Fisher information matrix. Conditionally on these, predictive samples for all relevant *X*_*t,•*_ are drawn, and pooled into a nowcast distribution (which thus consists of size 4000 samples).

#### F.2.1 Approximate NegBin-QD regression model

While the NegBin-X and NegBin-LD models can be formulated as cell-wise independent reporting triangle entries with mean *λ*_*t*_×*π*_*d*_ and dispersion parameter *ψ* and *ξ* respectively, for the NegBin-QD model, the dispersion parameter depends on the reporting delay. In Equation (19), it is multiplied by the corresponding reporting probability. The `gamlss2` framework was specifically designed for fitting generalized linear regression models for location, scale and shape, which allows us to specify an additional regression formula for the dispersion parameter to match the definition from (19):

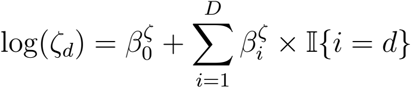

In our parametrization 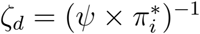 and

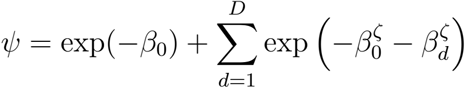

Unfortunately, we cannot enforce the *π*_*i*_ parameter from (S8) (the mean value fitting) to be equal to the 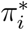 parameter from the dispersion parameter estimation. Therefore this model is not fully equivalent to the NegBin-QD model as defined in (16), or (19). However, due to the fact that it allows for the dependence of the dispersion parameter on the reporting delay, we consider it to be a plausible approximation, which can be used to inform the prior distribution for the corresponding Bayesian model.

## G Details on the case studies

### G.1 Reporting anomalies around Christmas weeks in the SARI data

In the SARI hospitalization data, a reporting anomaly occurs during each Christmas period, where reported counts are not updated because of public holidays; instead, cases are assigned to the subsequent week. This results in a characteristic pattern in the reporting triangle, with zeros along the diagonal corresponding to the holiday weeks and unusually high counts in the adjacent cells to the right. As we do not receive any information during affected weeks, nowcasts are not produced for those periods. For the subsequent week, we simply drop the unusually high observations from the likelihood. Supplementary Table S3 illustrates this pattern using data from the 2024 Christmas period, with shaded cells marking observations omitted from the likelihood. Consequently, no nowcasts were generated for 22–29 December 2024 and 21–28 December 2025 in the case study.

### G.2 Reporting irregularities in the last columns of the SARI data

In Section 6.1, we motivate a simulation study scenario with reporting irregularities by empirical patterns found in the SARI data. For longer delays, some cases are reported one week later than expected, resulting in lower counts in one week and a subsequent compensation in the following week. This creates a pattern of the cells of the reporting triangle seemingly switching places. Supplementary Table S4 shows a part of the SARI data, where the pattern occurs.

**Table S3:**
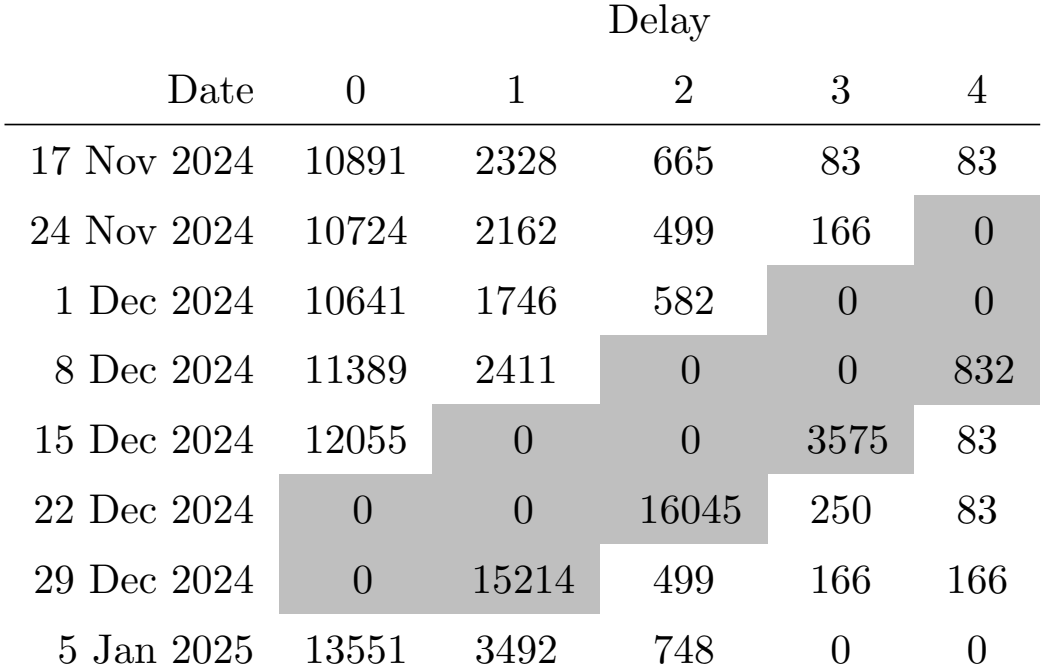
SARI hospitalization data around the Christmas period 2024. The gray cells highlight observations not included in the likelihood.

**Table S4:**
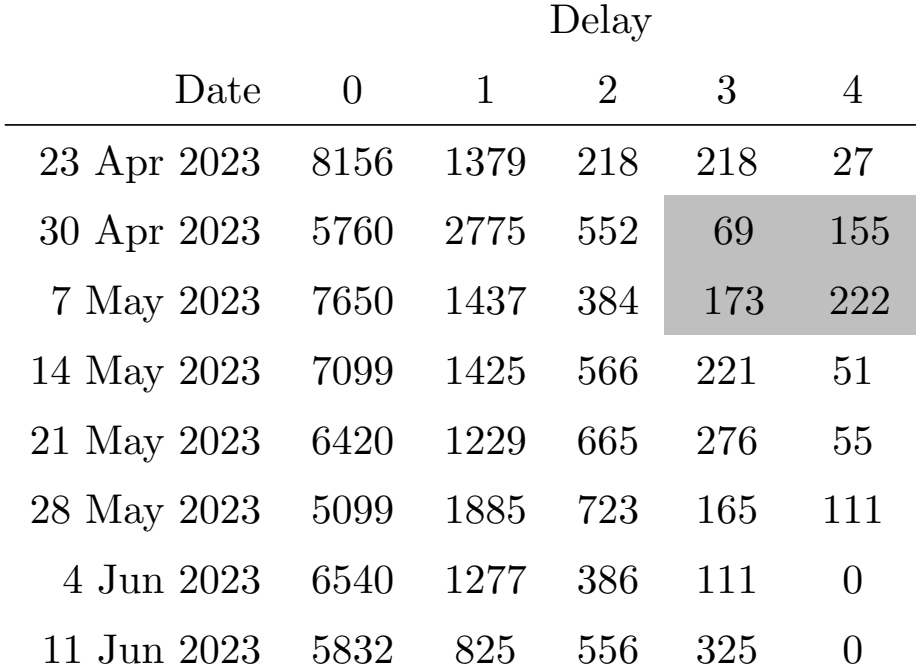
SARI hospitalization data around May 2023. The gray cells highlight reporting irregularities in the last two columns of the reporting triangle, where the cells appear switched.

|  | Delay |  |  |  |  |
| Date | 0 | 1 | 2 | 3 | 4 |
|---|---|---|---|---|---|
| 23 Apr 2023 | 8156 | 1379 | 218 | 218 | 27 |
| 30 Apr 2023 | 5760 | 2775 | 552 | 69 | 155 |
| 7 May 2023 | 7650 | 1437 | 384 | 173 | 222 |
| 14 May 2023 | 7099 | 1425 | 566 | 221 | 51 |
| 21 May 2023 | 6420 | 1229 | 665 | 276 | 55 |
| 28 May 2023 | 5099 | 1885 | 723 | 165 | 111 |
| 4 Jun 2023 | 6540 | 1277 | 386 | 111 | 0 |
| 11 Jun 2023 | 5832 | 825 | 556 | 325 | 0 |

### G.3 Nowcasts for further horizons for the case studies

We include the trajectory of the SARI hospitalizations incidence with the nowcasts for the rest of the nowcasting horizons in Supplementary Figure S1 and S2. At horizon − 1, the NegBin-X models still tends to produce the widest prediction intervals, followed by the NegBin-QD and NegBin-LD models. This complements the results shown in the coverage plot in Figure 4 and the CRPS summary in Figure 5, where the NegBin-X model overcovers for nowcasting horizon − 1 and the dispersion component of its CRPS is relatively large.

For completeness, we include also the trajectory of the ILI incidence with the nowcasts for nowcasting horizons from −1 to −4 in Supplementary Figure S2.

**Figure S1:**
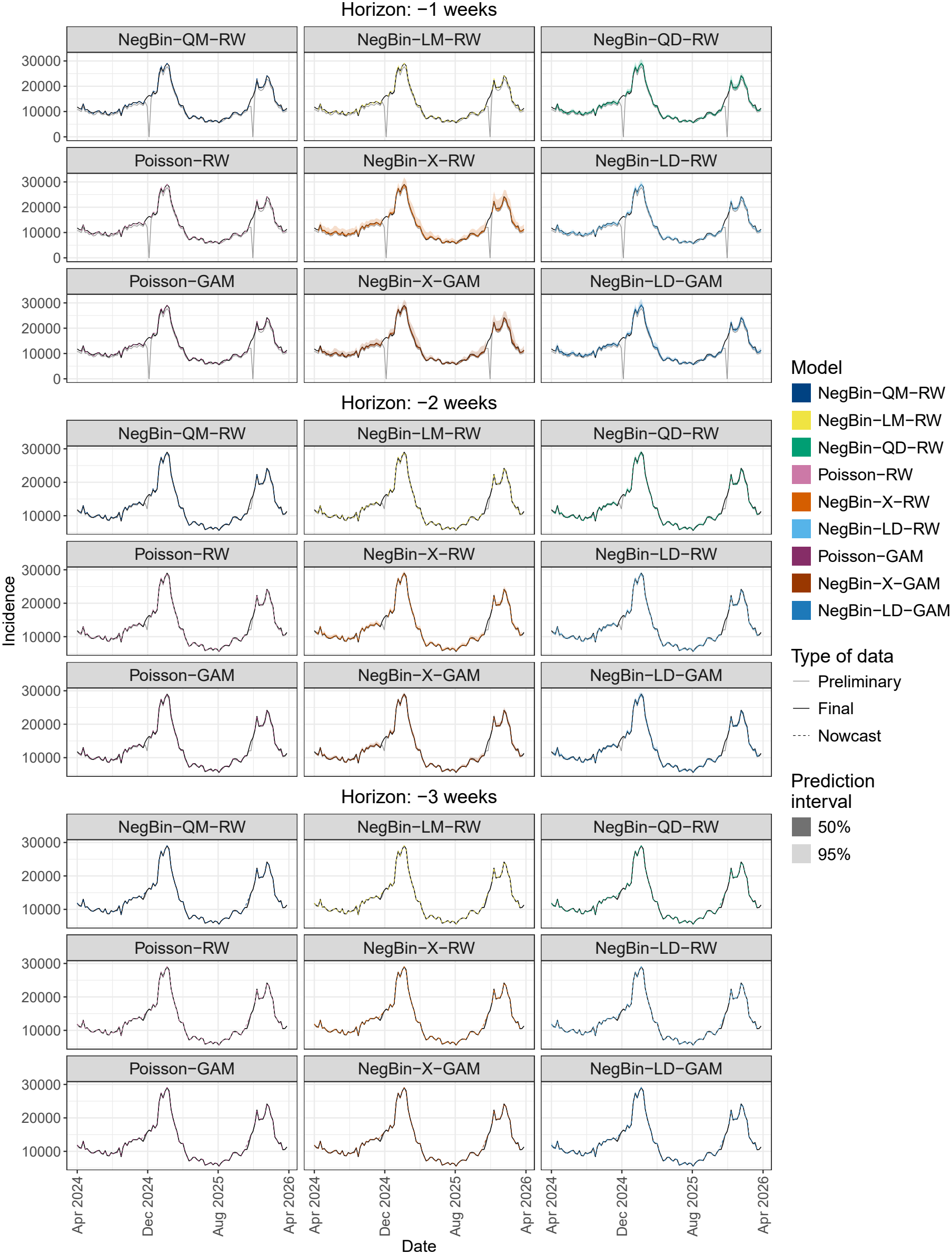
SARI hospitalization incidence in Germany from April 2024 to April 2026 (included) for all 100 nowcasting targets at nowcasting horizons −1, −2 and −3.

**Figure S2:**
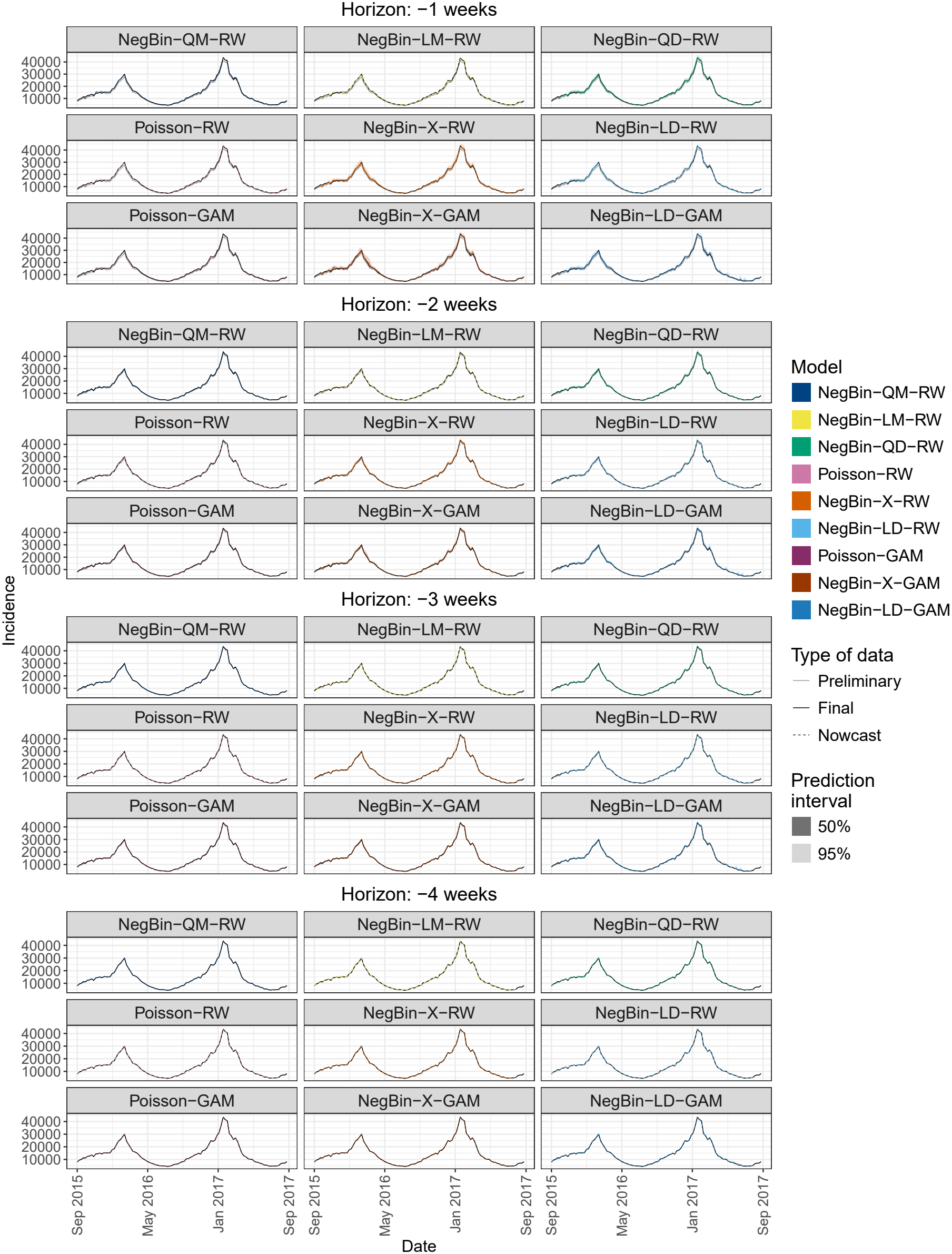
ILI incidence in the US from September 2015 to September 2017 (included) for all 100 nowcasting targets at nowcasting horizons −1, −2, −3 and −4.

### G.4 Prediction interval coverage for all models

In Section 5.3.2 of the main manuscript, we showed results of empirical coverage of only selected models. In this section, we display the results for all models as barplots in Figure S3 for the SARI hospitalizations data and in Figure S4 for the ILI data.

**Figure S3:**
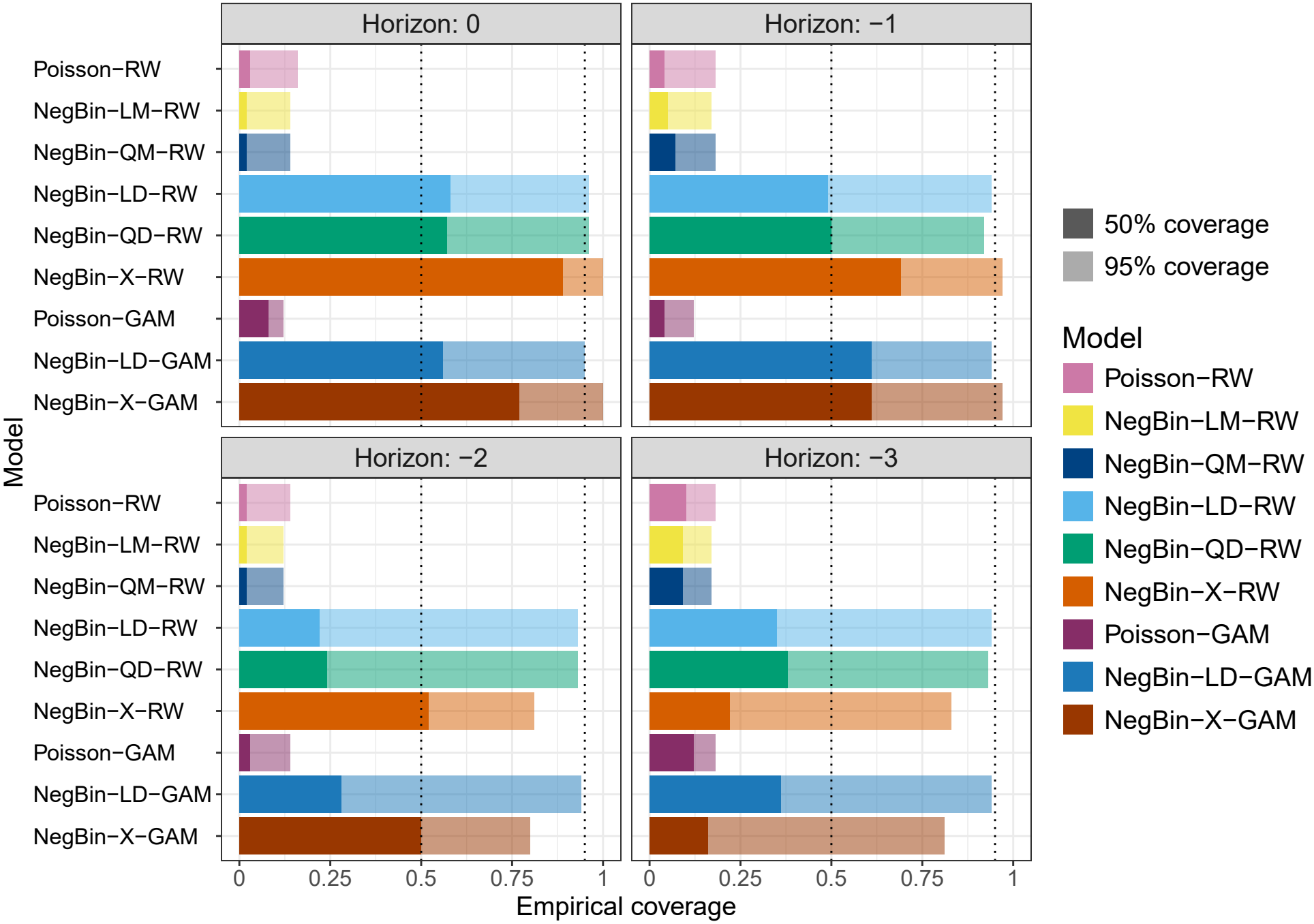
Empirical coverage of the 50% and 95% prediction intervals in the German SARI hospitalizations data. Panels correspond to different nowcasting horizons, where 0 denotes the current week and −3 corresponds to nowcasts for three weeks prior.

**Figure S4:**
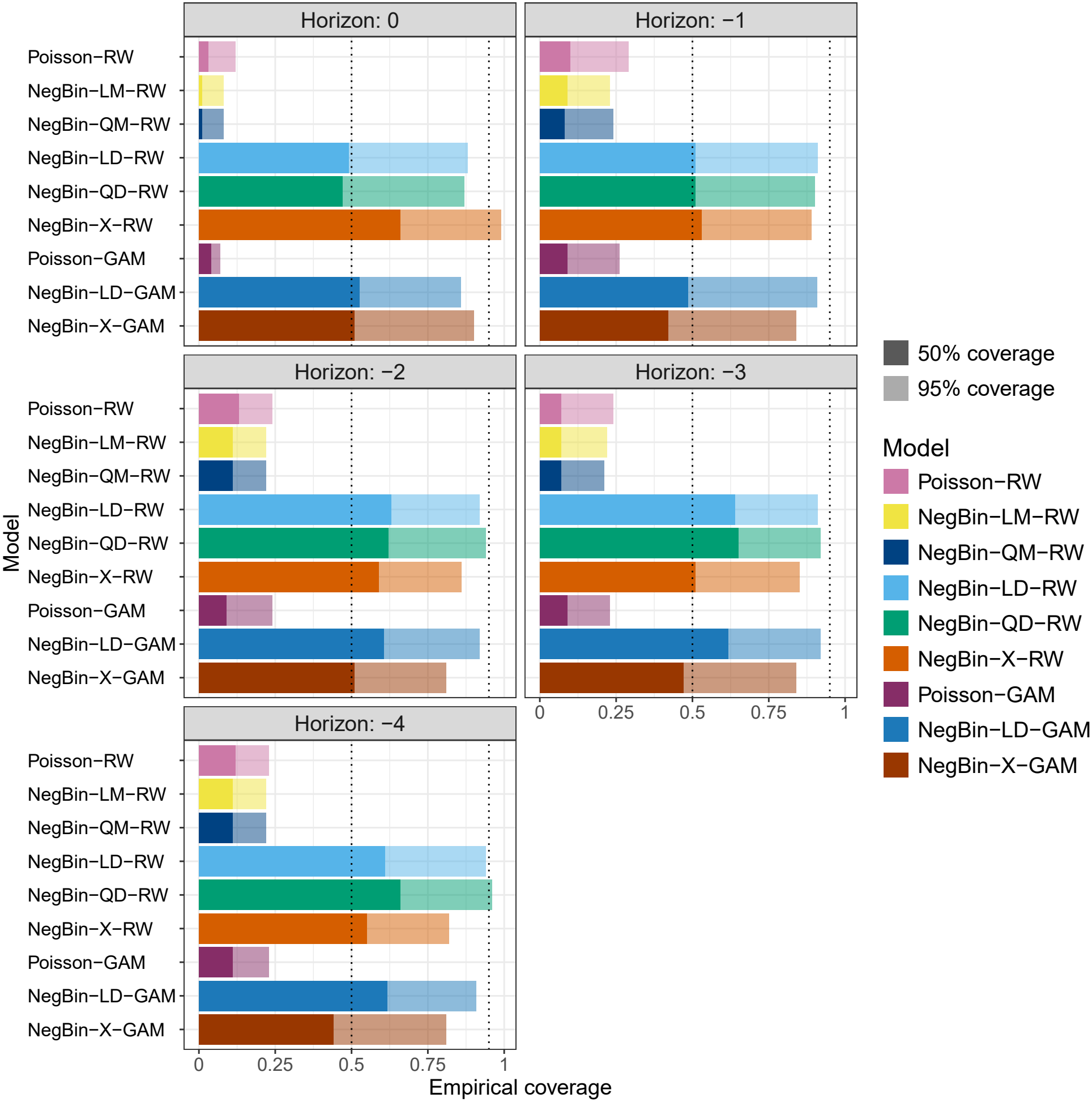
Empirical coverage of the 50% and 95% prediction intervals in the ILI incidence data. Panels correspond to different nowcasting horizons, where 0 denotes the current week and − 4 corresponds to nowcasts for four weeks prior.

### G.5 CRPS values for all models

In this section, we show the average CRPS values of all models, including those omitted in Section 5.3.3. The SARI results are shown in Supplementary Figure S5 and the ILI results are presented in Supplementary Figure S6.

In both cases we notice that the Poisson, NegBin-LM and NegBin-QD are similarly penalized for underprediction and overprediction due to their poor uncertainty quantification capabilities. Interestingly, at horizons 0 and − 1, the total score of the NegBin-X model is worse, or comparable than the one of the Poisson model.

**Figure S5:**
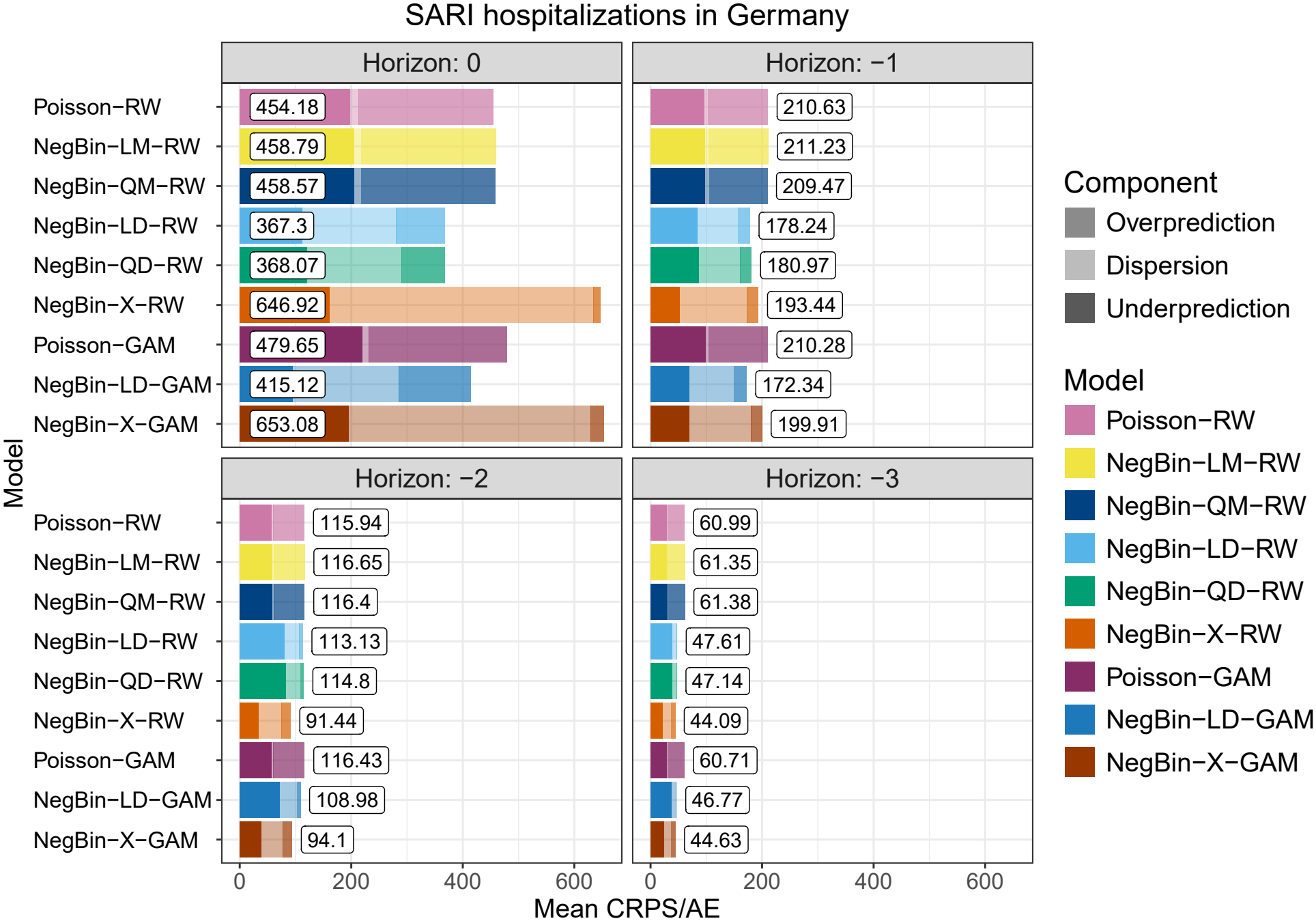
Average CRPS of the models fitted to the SARI hospitalizations data. The CRPS values are averaged over 100 rolling windows and decomposed into dispersion, overprediction, and underprediction components, represented by horizontal bars of different transparency.

**Figure S6:**
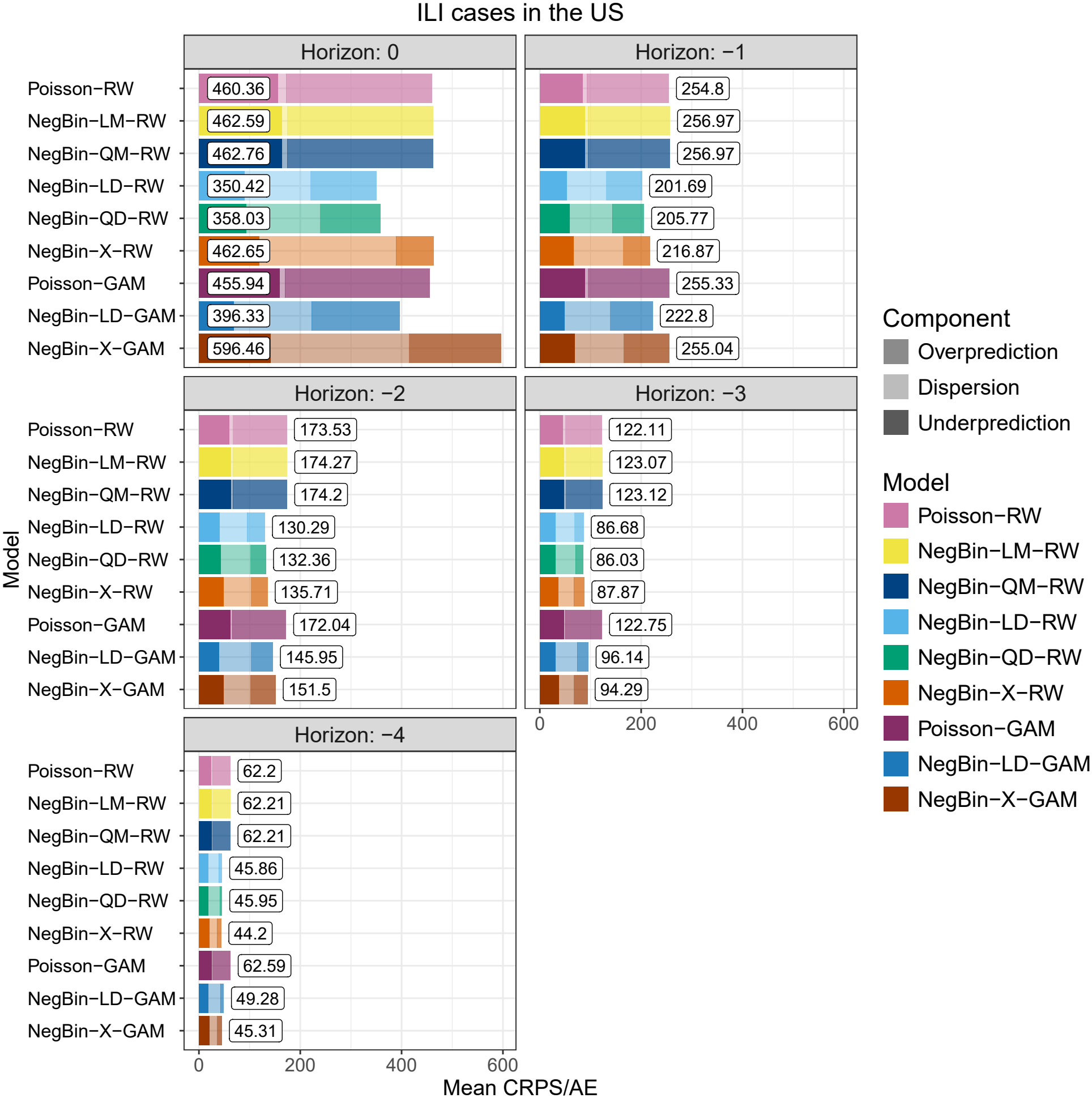
Average CRPS of the models fitted to the ILI incidence data. The CRPS values are averaged over 100 rolling windows and decomposed into dispersion, overprediction, and underprediction components, represented by horizontal bars of different transparency.

### G.6 NegBin-LD and NegBin-QD models at horizon −2 and −3 in the SARI data

In Section 5.3 of the main text, the NegBin-LD and NegBin-QD models exhibited weaker performance in the SARI dataset at nowcasting horizons − 2 and −3 in terms of the average CRPS and 50% coverage compared to horizons −1 and 0. Here we discuss a possible reason for this behavior. In the SARI part of Figure 5, the underprediction component of all negative binomial models is larger than their overprediction component suggesting the prediction is biased to an extent. When bias is present, more dispersed predictions are favorable. In Supplementary Figure S7 we show the width of the 50% prediction intervals for the NegBin-X, NegBin-LD and NegBin-QD models and we notice that the NegBin-X prediction intervals are in general wider. This contributes to the NegBin-X model achieving more accurate 50% coverage and lower CRPS values at horizons −2 and −3 compared to the NegBin-LD and NegBin-2D model. However, the 95% coverage of the latter two models remains well-calibrated even under such biases.

**Figure S7:**
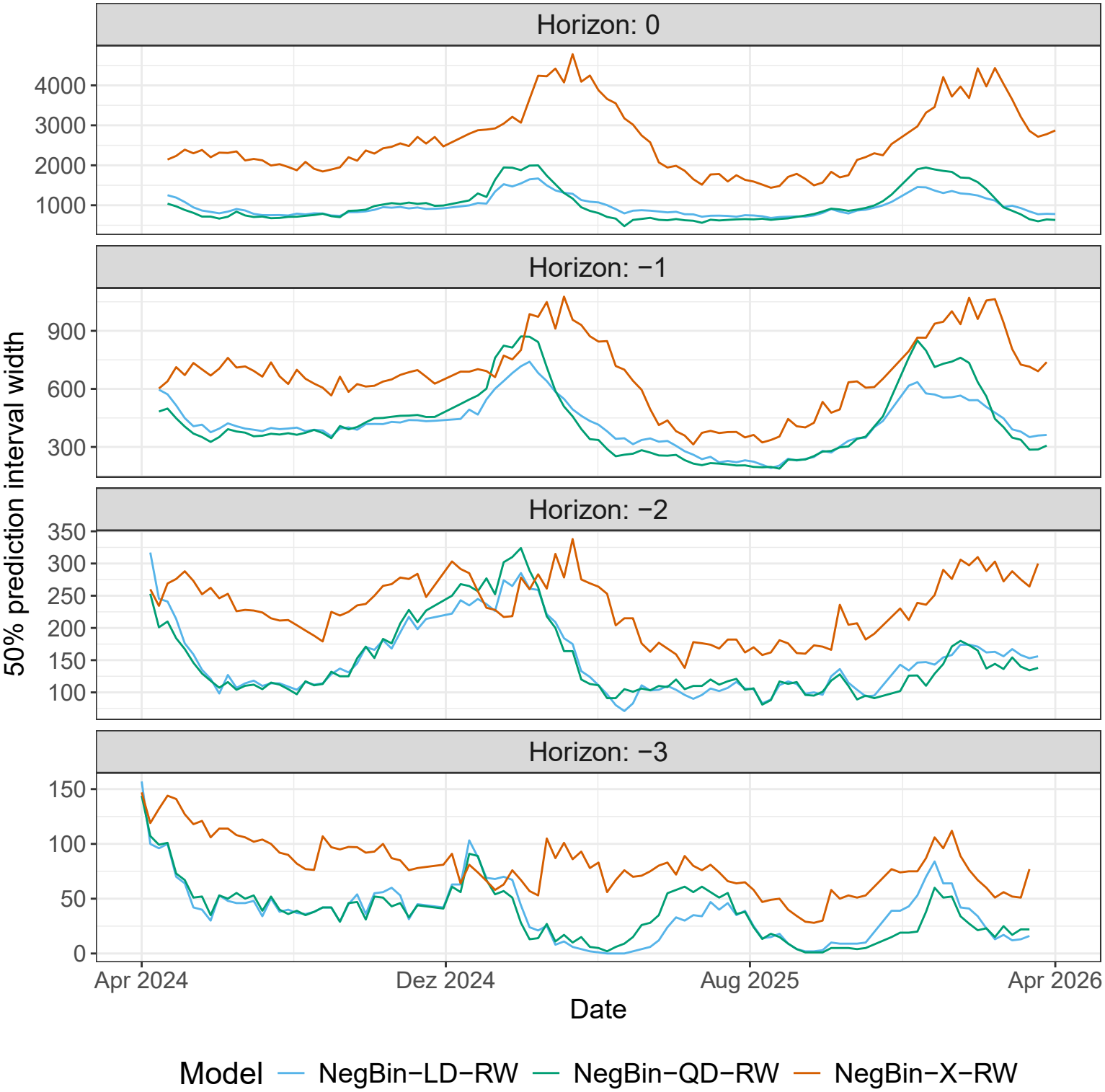
Comparison of the prediction interval width for the NegBin-X-RW, NegBin-LD-RW and NegBin-QD-RW models by prediction horizon for the SARI hospitalization data.

### G.7 MCMC sampler diagnostics

When fitting the Poisson, NegBin-QM and NegBin-LM models, the sampler frequently reaches the maximum tree depth. In the SARI dataset, this is the case for almost 97% of transitions of the NegBin-QM model and nearly 87% for the NegBin-LM model, while in the ILI dataset, both models reached the maximum tree depth in more than 97% transitions. In the Poisson model such occurrences are much less frequent compared to the NegBin-QM and NegBin-LM and limited to a single chain.

During the fitting of the NegBin-X, NegBin-QD, and NegBin-LD models, small number of divergent transitions occurred, primarily during the lead-up to season peaks, indicating that our simple models likely do not fully capture the temporal variation of the data. Although increased model flexibility could potentially eliminate these diagnostic issues, doing so would obscure our goal to demonstratively compare the observation models (see Discussion in the main text). The divergent transitions occurred sporadically in both case studies and in almost all rolling windows accounted for less than 1% of the sampled draws, with four cases of the NegBin-X model exhibiting between 1% and 2% divergent transitions.

Despite these diagnostic issues, we consider the results to be representative of the overall qualitative patterns.

### G.8 Robustness check of the Bayesian model

In the specification of the Hamiltonian Monte Carlo model in the first paragraph of Section F.1.1, two hyperparameters were introduced whose values were chosen rather arbitrarily: the scaling factor *C*_*ψ*_ = 3, which influences the variance of the prior of the dispersion parameter, and the factor *C*_*π*_ = 4, which controls the informativeness of the prior for the delay probability vector ***π***.

To examine the robustness of the results of the case studies presented in Section 5 with respect to these choices, we conduct a sensitivity analysis by varying both parameters. Specifically, we consider values *C*_*ψ*_ ∈ {1, 9} and *C*_*π*_ ∈ {1, 16}, exploring scenarios in which the priors are either more, or less informative than in the main analysis. Higher values of the hyperparameters indicate less informative priors.

Rather than running the sensitivity analysis for the whole grid of these parameter values, we vary one hyperparameter at a time while keeping the other fixed at its value from the main analysis (*C*_*ψ*_ = 3, *C*_*π*_ = 4), yielding four additional scenarios in total. The hyperparameter values are the same for the ILI and SARI case studies.

#### G.8.1 Sensitivity to the *C*_*ψ*_ constant

Empirical coverage at the 50% and 95% nominal levels is shown in Supplementary Figure S8 (SARI data) and Supplementary Figure S9 (ILI data), with the less informative prior on the left and the more informative on the right. In both datasets, the results are virtually indistinguishable across scenarios. A notable exception is the 50% coverage of the NegBin-QD at horizon 0 in the SARI case study, where the empirical coverage decreases, when the prior distribution of the dispersion parameter is more informative. In the main analysis, the coverage of the NegBin-QD model is 57%, while with the more informative prior, it decreases to 52%. With the less informative prior, the coverage increases to 60%. This result is plausible, considering that greater prior uncertainty can propagate through the model, resulting in slightly wider prediction intervals overall and, consequently, occasionally increased empirical coverage.

Supplementary Figure S10 (SARI data) and Supplementary Figure S11 (ILI data) contrasts the average CRPS for both scenarios, again with the less informative prior on the left and the more informative on the right. In these plots, visual differences in the CRPS between the two scenarios are minimal, generally not exceeding 1%. The only exception is the NegBin-X model at horizon 0. However, in this case, the difference of the CRPS between the scenarios is less than 2% – negligible compared to the differences between the individual models.

**Figure S8:**
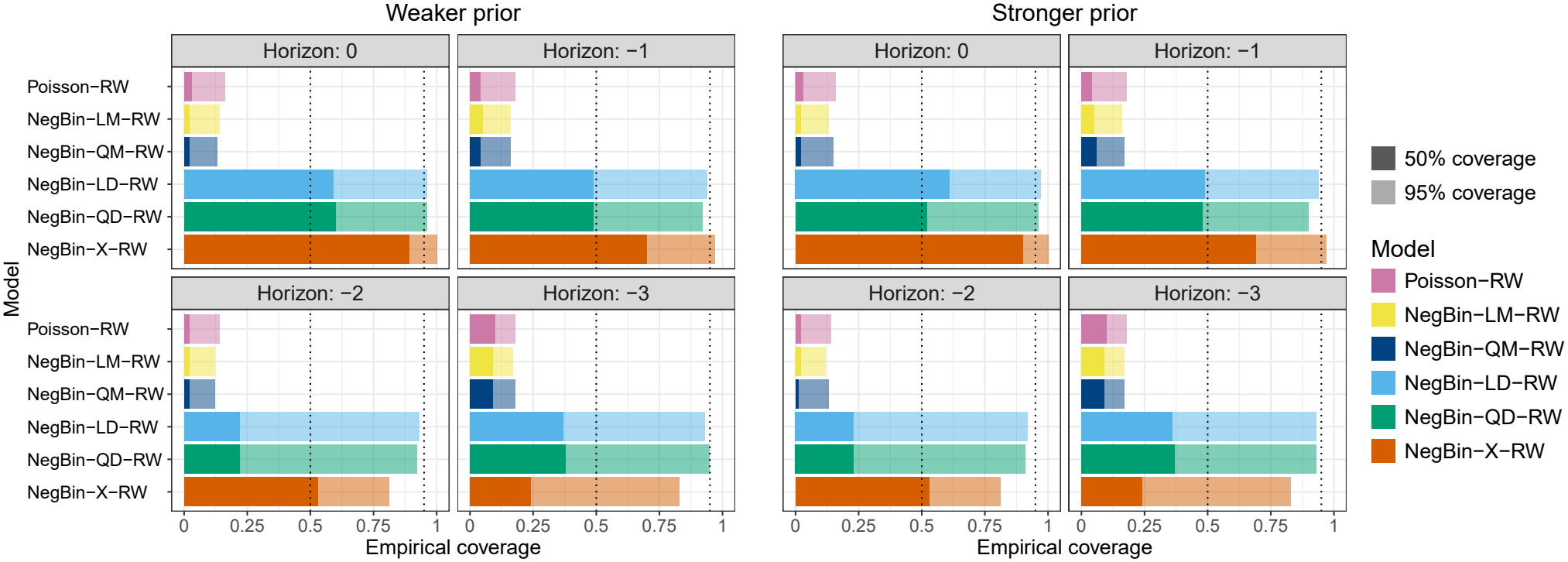
Empirical coverage of the 50% and 95% prediction intervals of the six random walk models fitted to the SARI hospitalizations data, using different scale for the prior of the dispersion parameter. Four panels on the left show results for *C*_*ψ*_ = 9 (less informative prior), four panels on the right correspond to settings with *C*_*ψ*_ = 1 (more informative prior).

**Figure S9:**
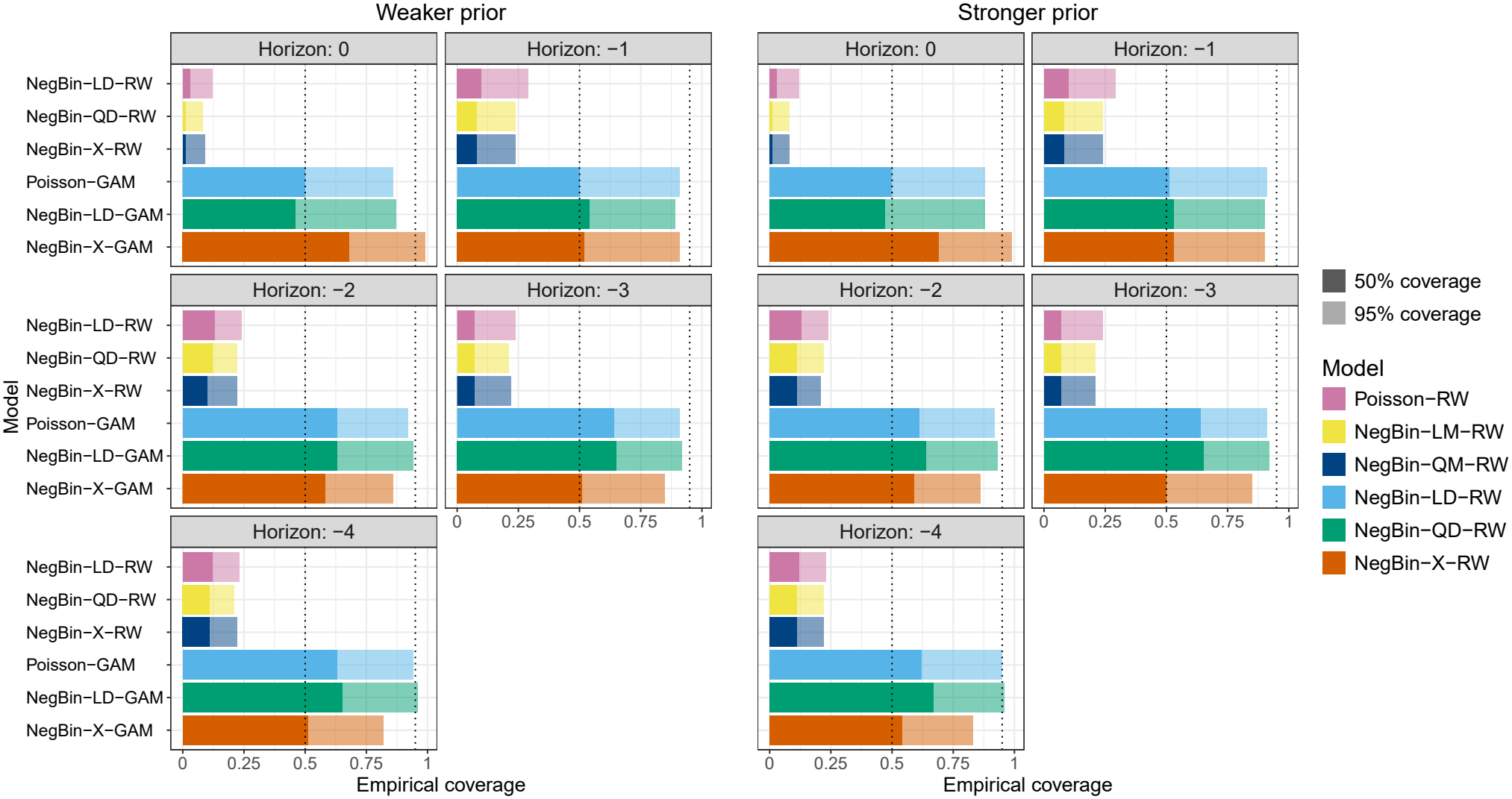
Empirical coverage of the 50% and 95% prediction intervals of the six random walk models fitted to the ILI incidence data, using different scale for the prior of the dispersion parameter. Five panels on the left show results for *C*_*ψ*_ = 9 (less informative prior), five panels on the right correspond to settings with *C*_*ψ*_ = 1 (more informative prior).

**Figure S10:**
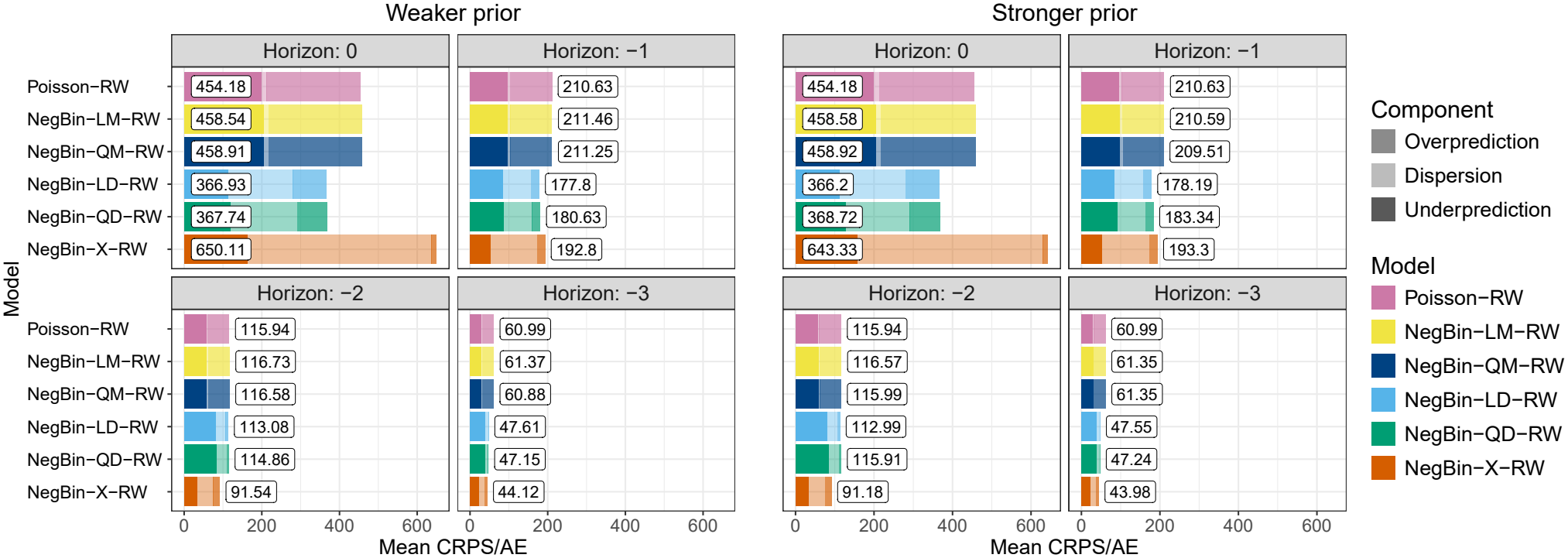
Average CRPS of the six random walk models fitted to the SARI hospitalizations data, using different scale for the prior of the dispersion parameter. Four panels on the left show results for *C*_*ψ*_ = 9 (less informative prior), four panels on the right correspond to settings with *C*_*ψ*_ = 1 (more informative prior).

**Figure S11:**
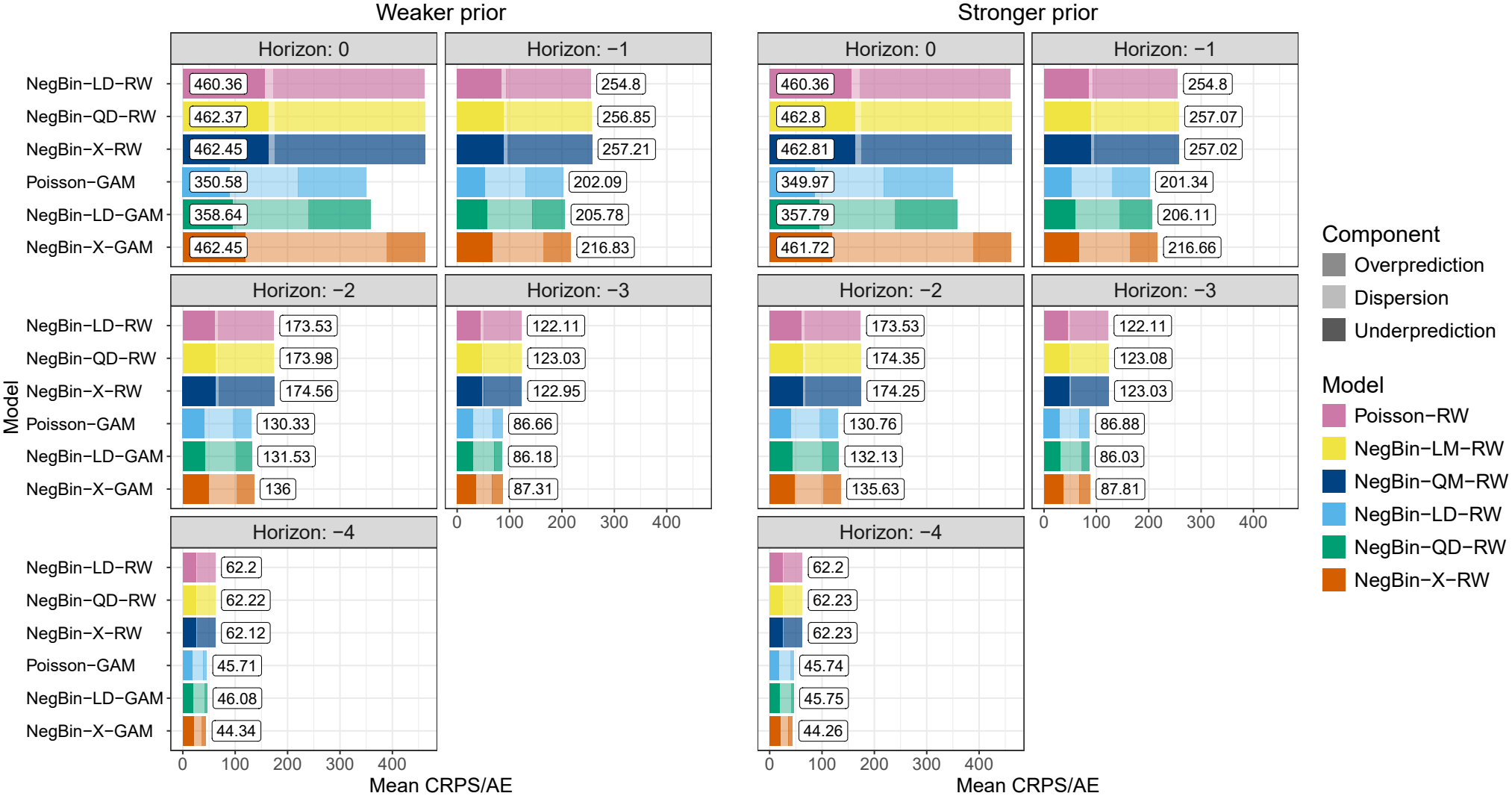
Average CRPS of the six random walk models fitted to the ILI incidence data, using different scale for the prior of the dispersion parameter. Five panels on the left show results for *C*_*ψ*_ = 9 (less informative prior), five panels on the right correspond to settings with *C*_*ψ*_ = 1 (more informative prior).

#### G.8.2 Sensitivity to the *C*_*π*_ constant

Empirical coverage at the 50% and 95% nominal levels is compared in Supplementary Figures S12 (SARI) and S13 (ILI). The influence of the hyperparameter *C*_*π*_ is limited, with differences in coverage between the two supplementary scenarios, as well as relative to the main analysis, remaining mostly within 2% coverage difference between scenarios, occasionally rising to 4%.

CRPS results shown in Figures S14 (SARI) and S15 (ILI) are also almost identical. In fact, the difference in CRPS between the two scenarios and the main analysis do not exceed 1%, further suggesting that our results are robust to the choice of the *C*_*π*_ hyperparameter.

**Figure S12:**
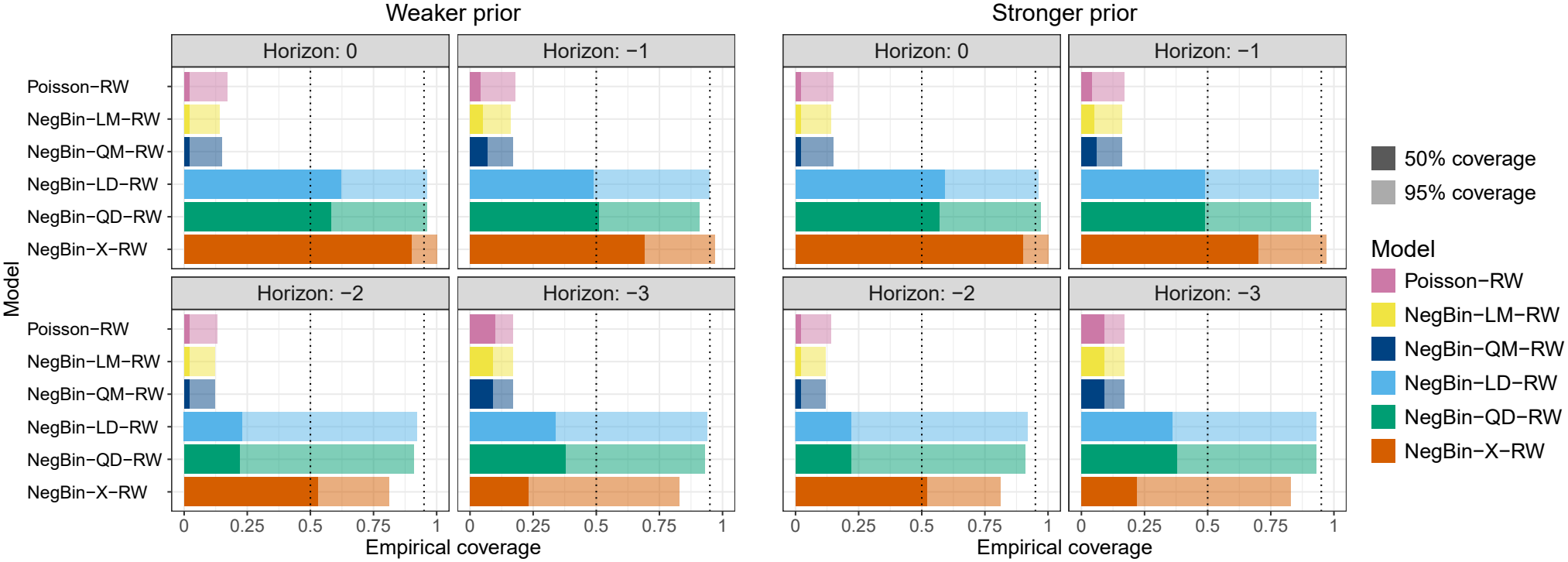
Empirical coverage of the 50% and 95% prediction intervals of the six random walk models fitted to the SARI hospitalizations data, using different scale for the prior of the delay probability vector *π*. Four panels on the left show results for *C*_*π*_ = 16 (less informative prior), four panels on the right correspond to settings with *C*_*π*_ = 1 (more informative prior).

**Figure S13:**
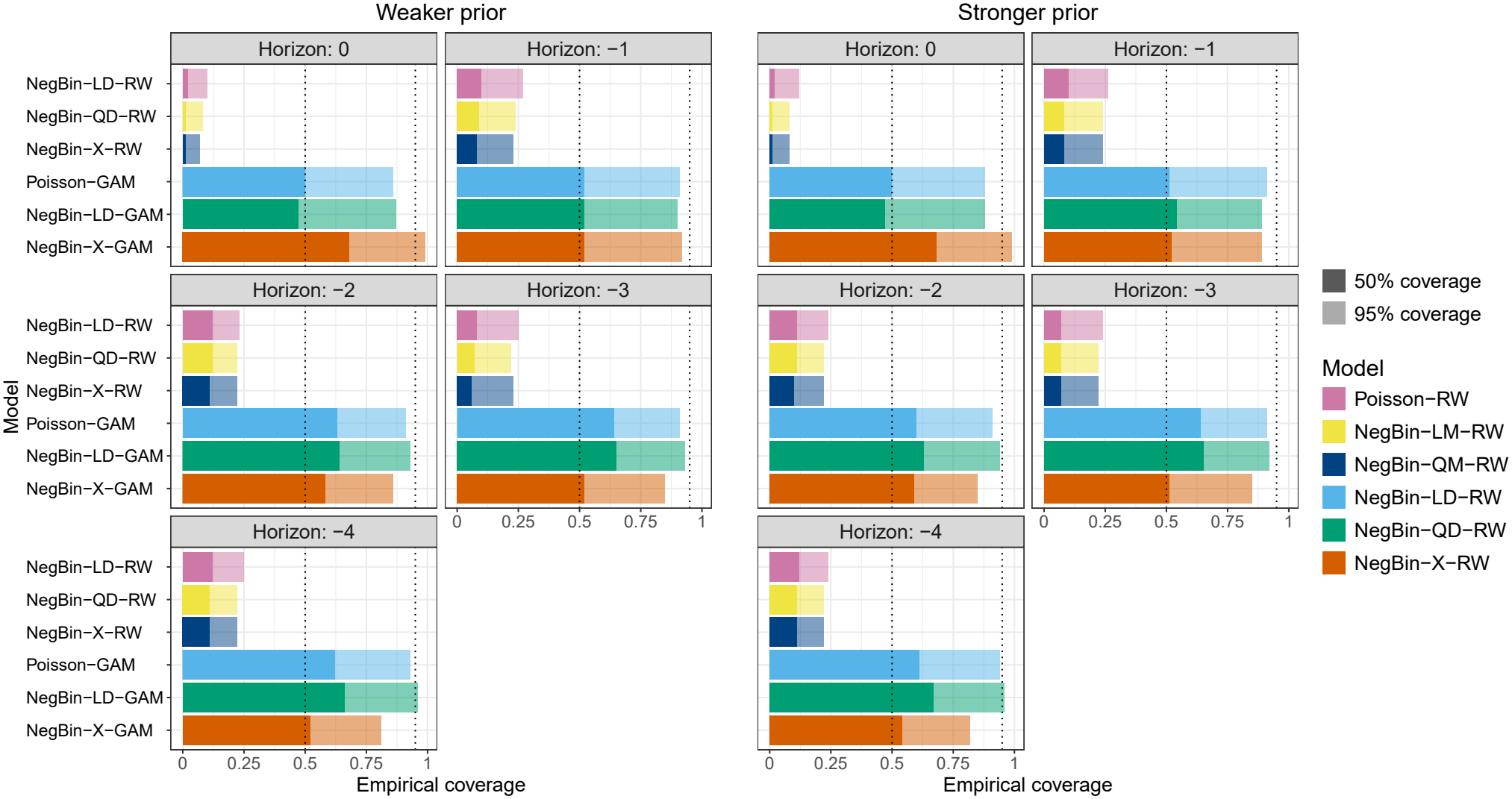
Empirical coverage of the 50% and 95% prediction intervals of the six random walk models fitted to the ILI incidence data, using different scale for the prior of the delay probability vector *π*. Five panels on the left show results for *C*_*π*_ = 16 (less informative prior), five panels on the right correspond to settings with *C*_*π*_ = 1 (more informative prior).

**Figure S14:**
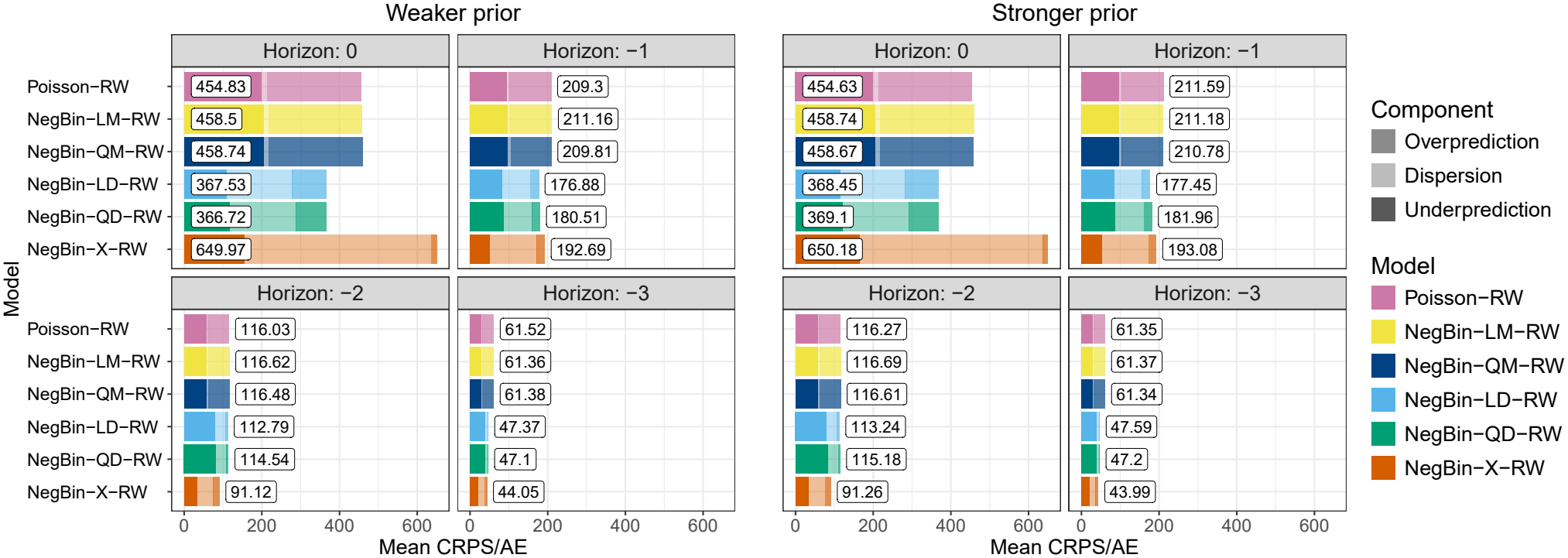
Average CRPS of the six random walk models fitted to the SARI hospitalizations data, using different scale for the prior of the delay probability vector *π*. Four panels on the left show results for *C*_*π*_ = 16 (less informative prior), four panels on the right correspond to settings with *C*_*π*_ = 1 (more informative prior).

**Figure S15:**
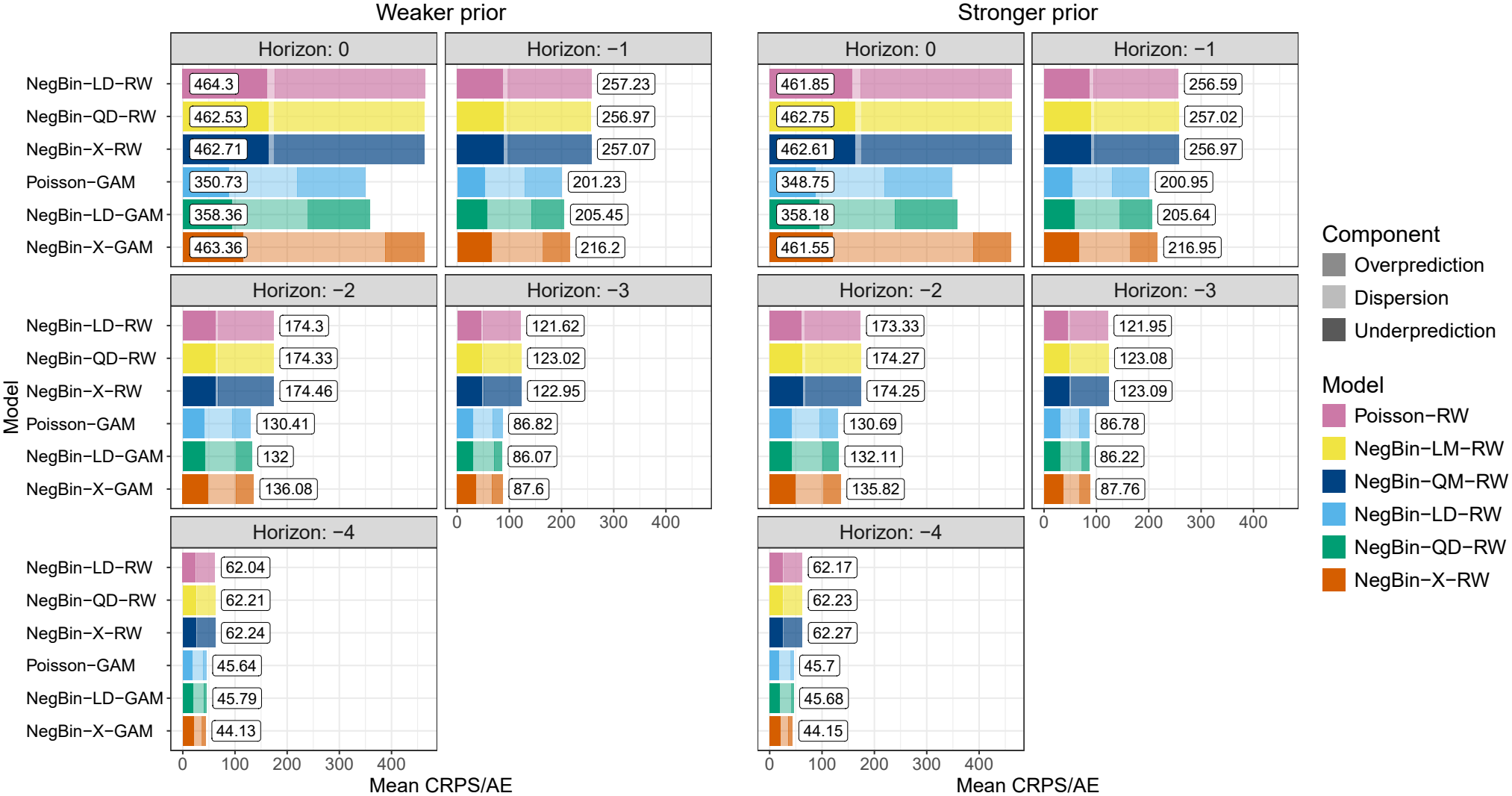
Average CRPS of the six random walk models fitted to the ILI incidence data, using different scale for the prior of the delay probability vector *π*. Five panels on the left show results for *C*_*π*_ = 16 (less informative prior), five panels on the right correspond to settings with *C*_*π*_ = 1 (more informative prior).

### G.9 Results using an alternative prior for the dispersion parameter

In this section, we show the results of the NegBin-X, NegBin-QD and NegBin-LD model fits using the rescaling approach for the prior of the dispersion parameter described in Section F.1.1. Visual inspection of the nowcasts is shown in Supplementary Figures S17, and S18. An example of a nowcast is presented in Supplementary Figure S16. It displays the same dates as Figure 2 in the main text, showing that the results are largely unchanged.

Nowcast evaluation using coverage and CRPS is provided in Supplementary Figures S19 and S20. The differences in coverage between the main and alternative analysis are minimal, not exceeding 3% for any model and horizon. The difference between the CRPS results were under 2% for all models and horizons.

During the fitting, a substantial number of divergent transitions occurred, often more than 90%. However, using the NegBin-X and NegBin-LD models using the `Epinowcast` implementation with the same data and priors, these issues largely disappeared (with the number of divergent transitions staying mostly under 2%) while still providing similar results.

**Figure S16:**
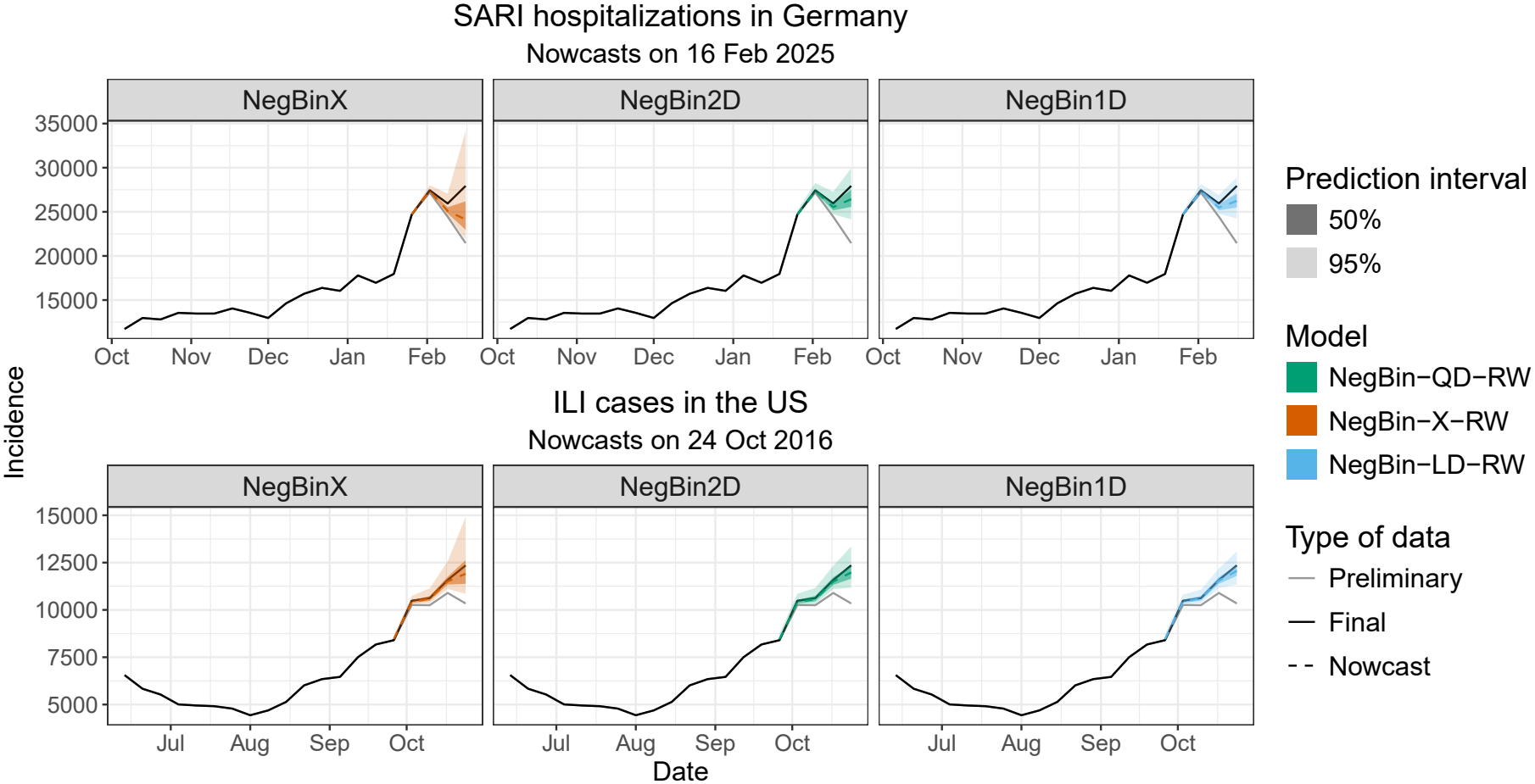
Example of nowcasts of SARI hospitalizations and ILI incidence using alternative priors for the dispersion parameter. The black and gray curves represent the final and preliminary data respectively. Only data used for the model fitting in the corresponding window are plotted.

**Figure S17:**
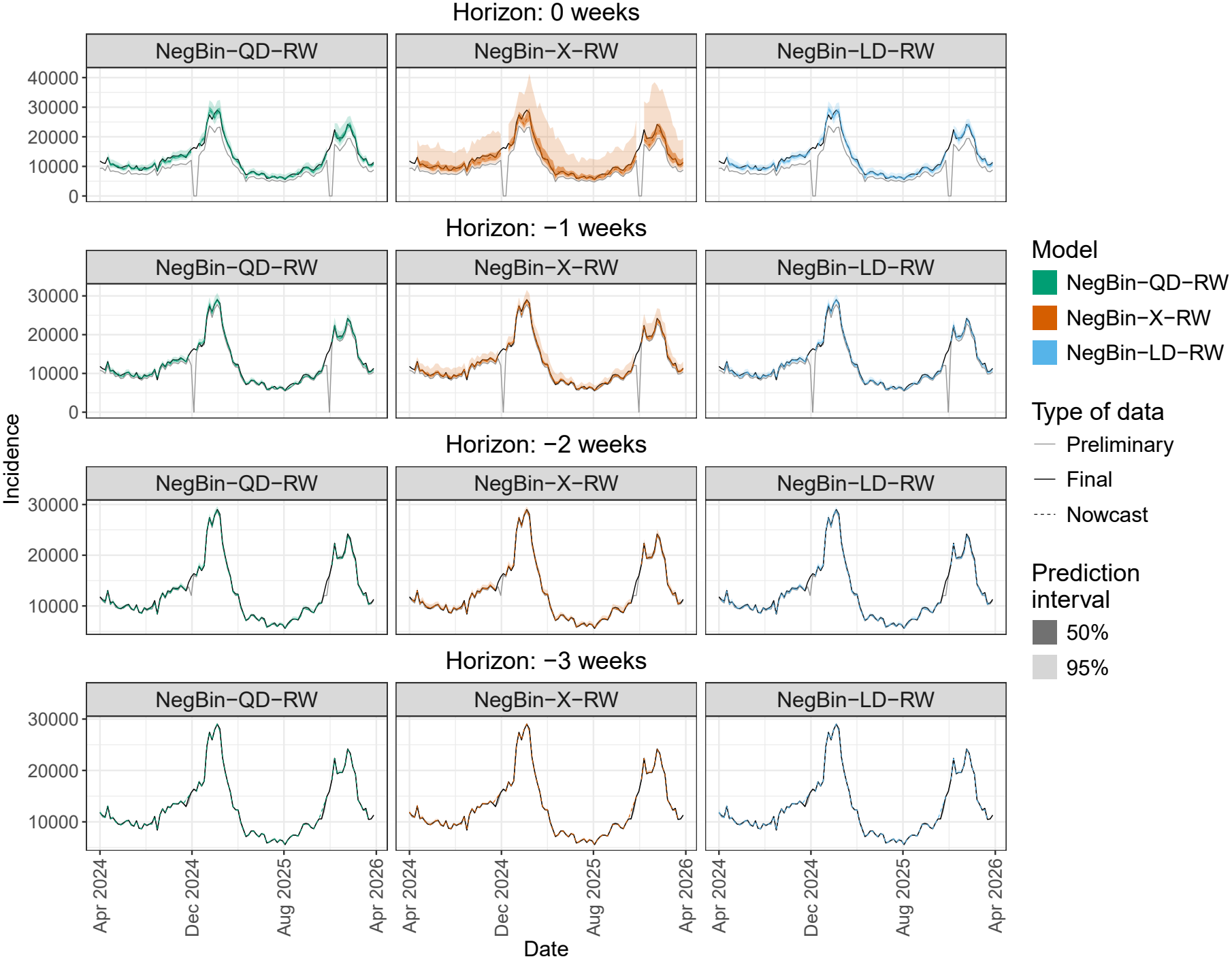
SARI hospitalizations incidence from April 2024 to April 2026 (included) for all 100 nowcasting targets, together with nowcasts at all horizons. The nowcasts were calculated using alternative priors for the dispersion parameter. The discontinuations in the SARI nowcasts correspond to Christmas weeks, when no nowcasts are issued.

**Figure S18:**
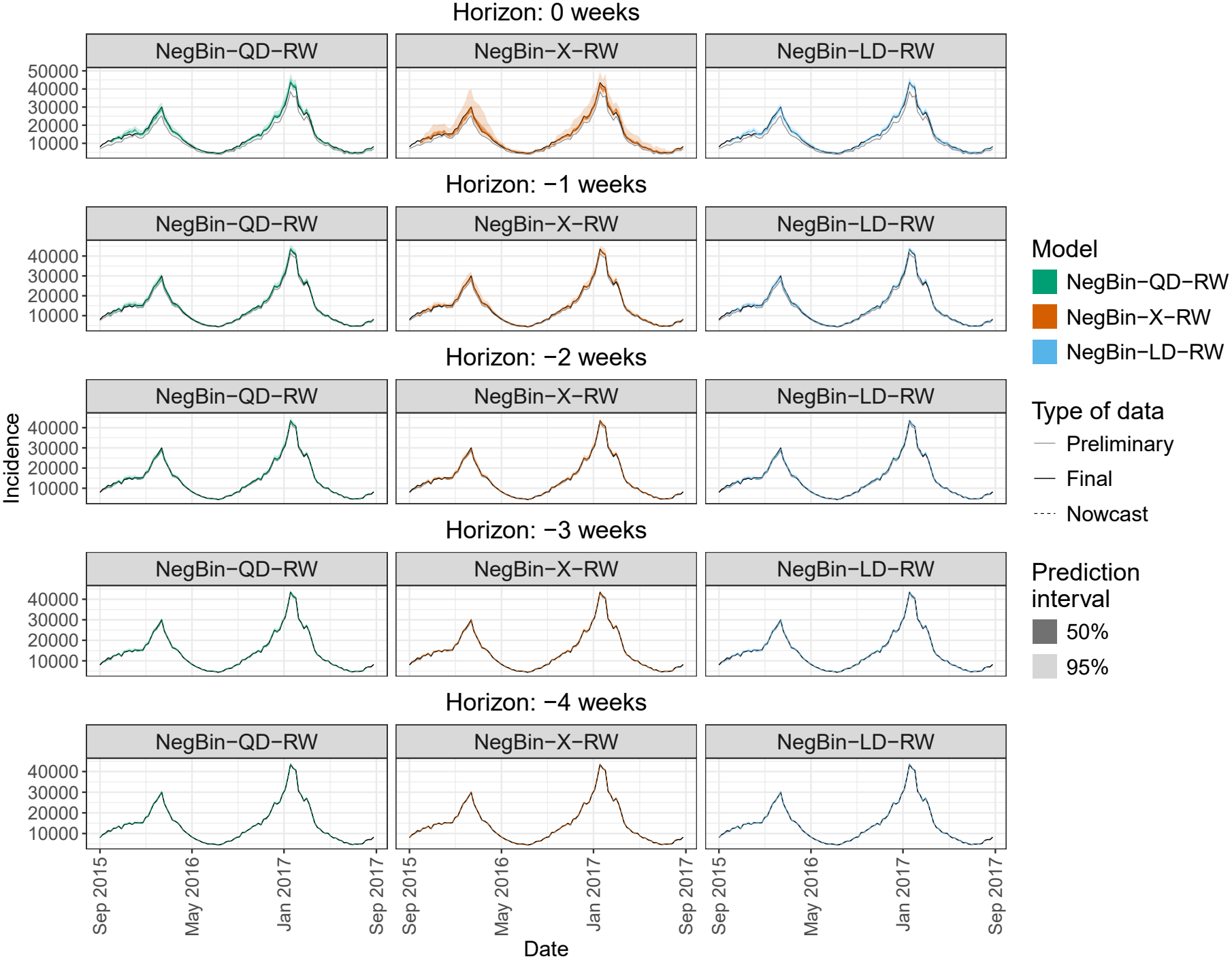
ILI incidence in the US from September 2015 to September 2017 (included) for all 100 nowcasting targets, together with nowcasts at all horizons. The nowcasts were calculated using alternative priors for the dispersion parameter.

**Figure S19:**
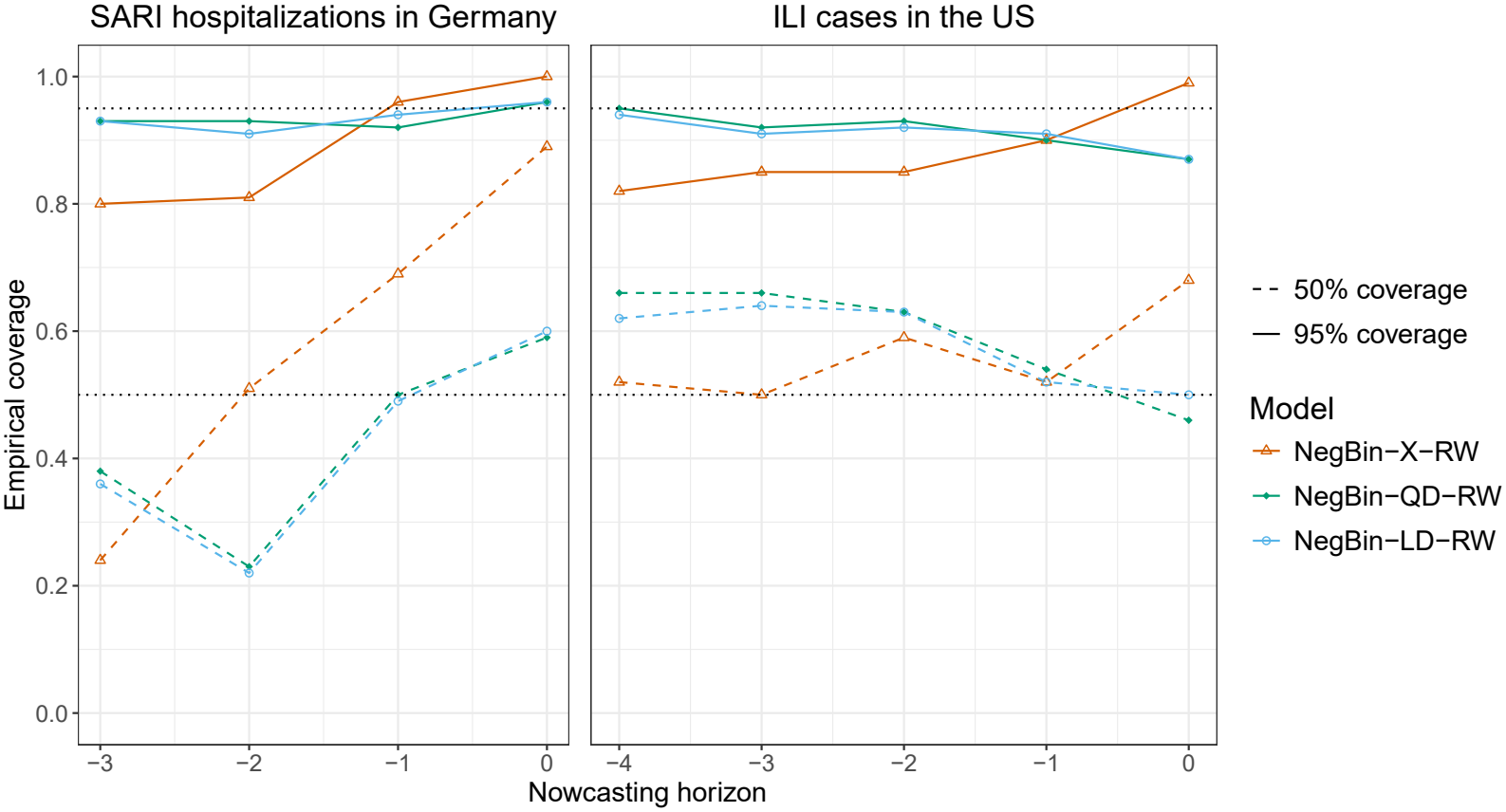
Empirical coverage of the 50% and 95% prediction intervals of the NegBin-X, NegBin-QD and NegBin-LD models fitted using alternative priors for the dispersion parameter. The x-axis corresponds to different nowcasting horizons, where 0 denotes the current week and the negative numbers corresponds to nowcasts for the given number of weeks prior.

**Figure S20:**
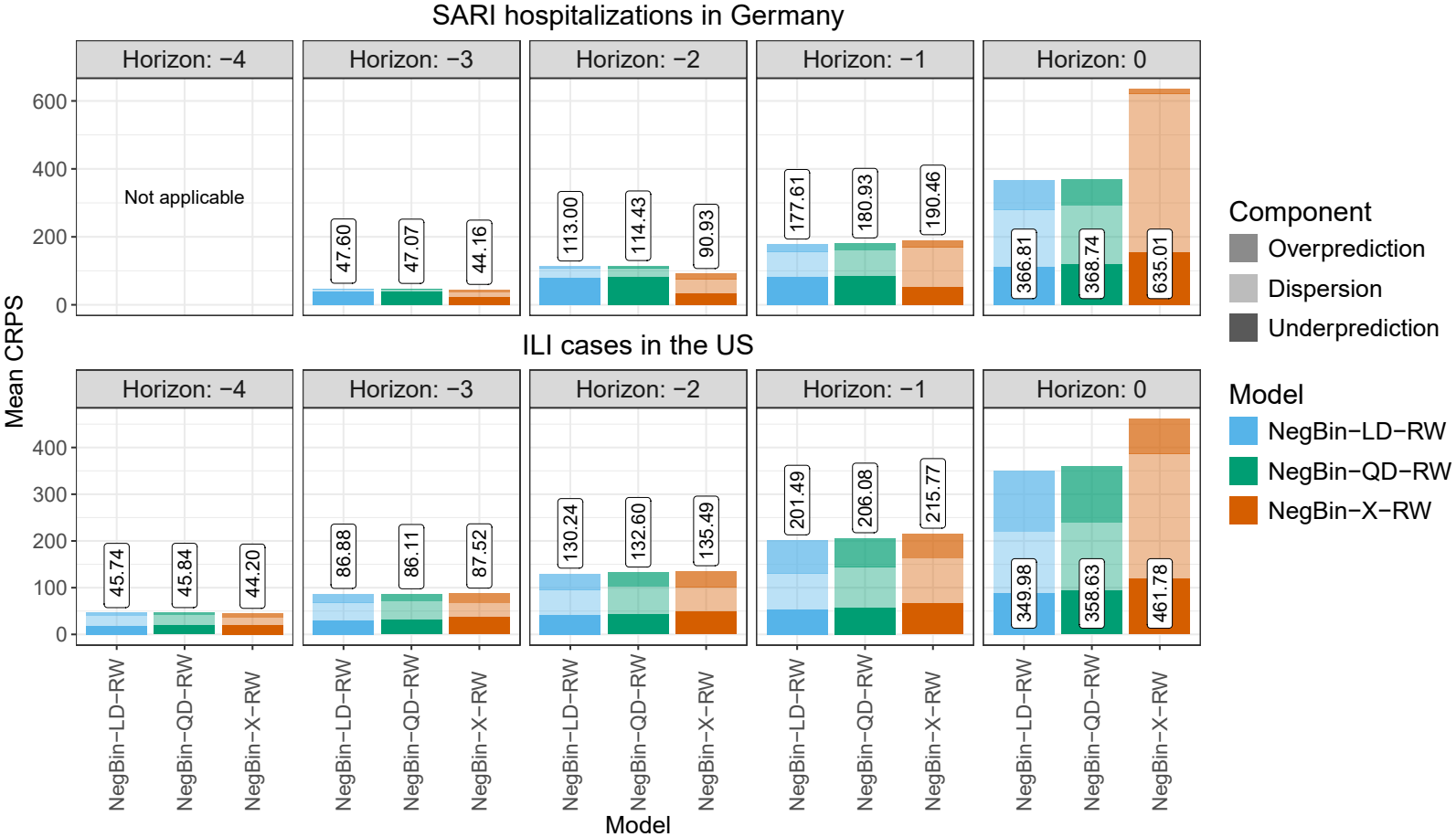
Average CRPS of the NegBin-X, NegBin-QD and NegBin-LD models fitted to the SARI hospitalization data and ILI incidence data using alternative priors for the dispersion parameter. The CRPS values are averaged over 100 rolling windows and decomposed into dispersion, overprediction, and underprediction components, represented by vertical bars of different transparency.

## H Details on the simulations

### H.1 Simulated incidence trajectories

**Figure S21:**
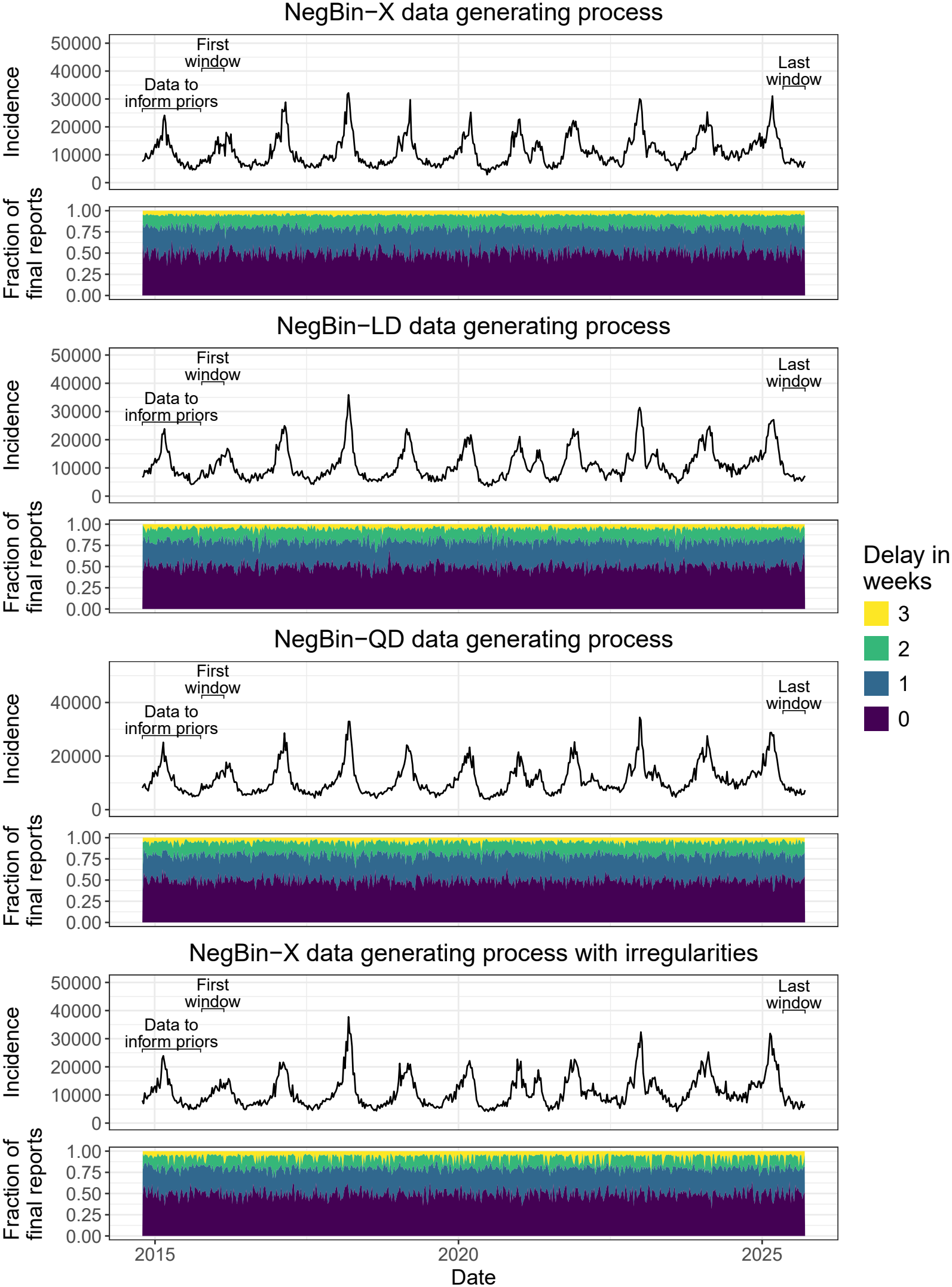
Full simulated incidence trajectory under the four data-generating process and the proportion of cases reported with delay.

### H.2 Visual inspection of nowcasts

#### H.2.1 Nowcast examples

Example nowcasts for data simulated from the NegBin-LD, NegBin-QD, NegBin-X processes and the NegBin-X process with a reporting irregularity are shown in Supplementary Figures S22, S23, S24 and S25 respectively.

In all examples, the NegBin-QM, NegBin-LM and Poisson models are characterized by extremely narrow prediction intervals. Clear differences emerge between the GAM-based and random walk estimation approach with the NegBin-LD-GAM model sometimes substantially overestimating the incidence. This discrepancy between the estimation procedures also affects the NegBin-X-GAM model and occurs almost exclusively near the end of seasonal waves. It is driven by the properties of the spline-based estimate of the mean process {*λ*_*t*_} in the GAM framework. This issue is discussed in greater detail in Section I including an illustrative example.

**Figure S22:**
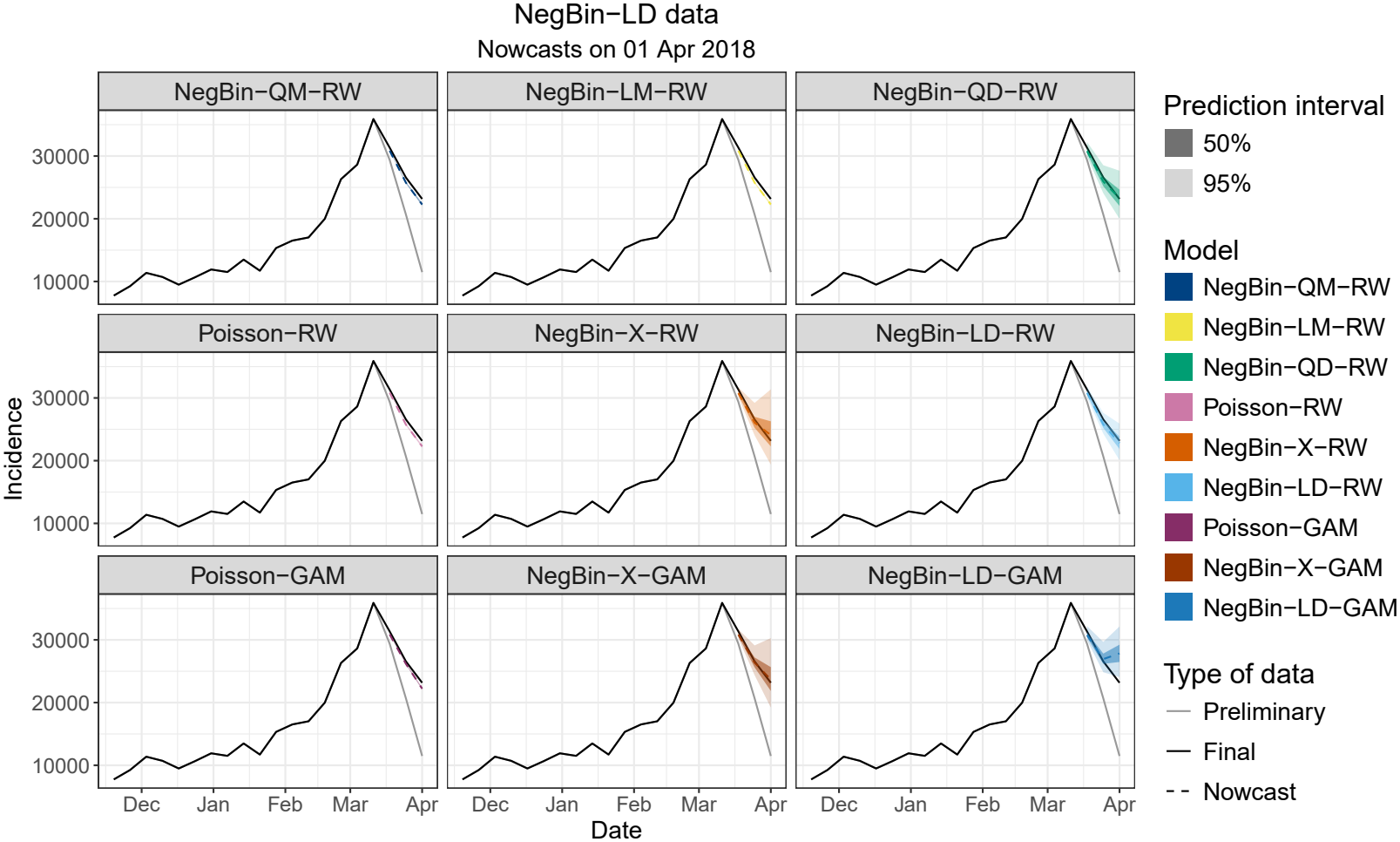
Example of nowcasts of data generated from the NegBin-LD model. The black and gray curves represent the final and preliminary data respectively. Only data used for the model fitting in the corresponding window are shown.

**Figure S23:**
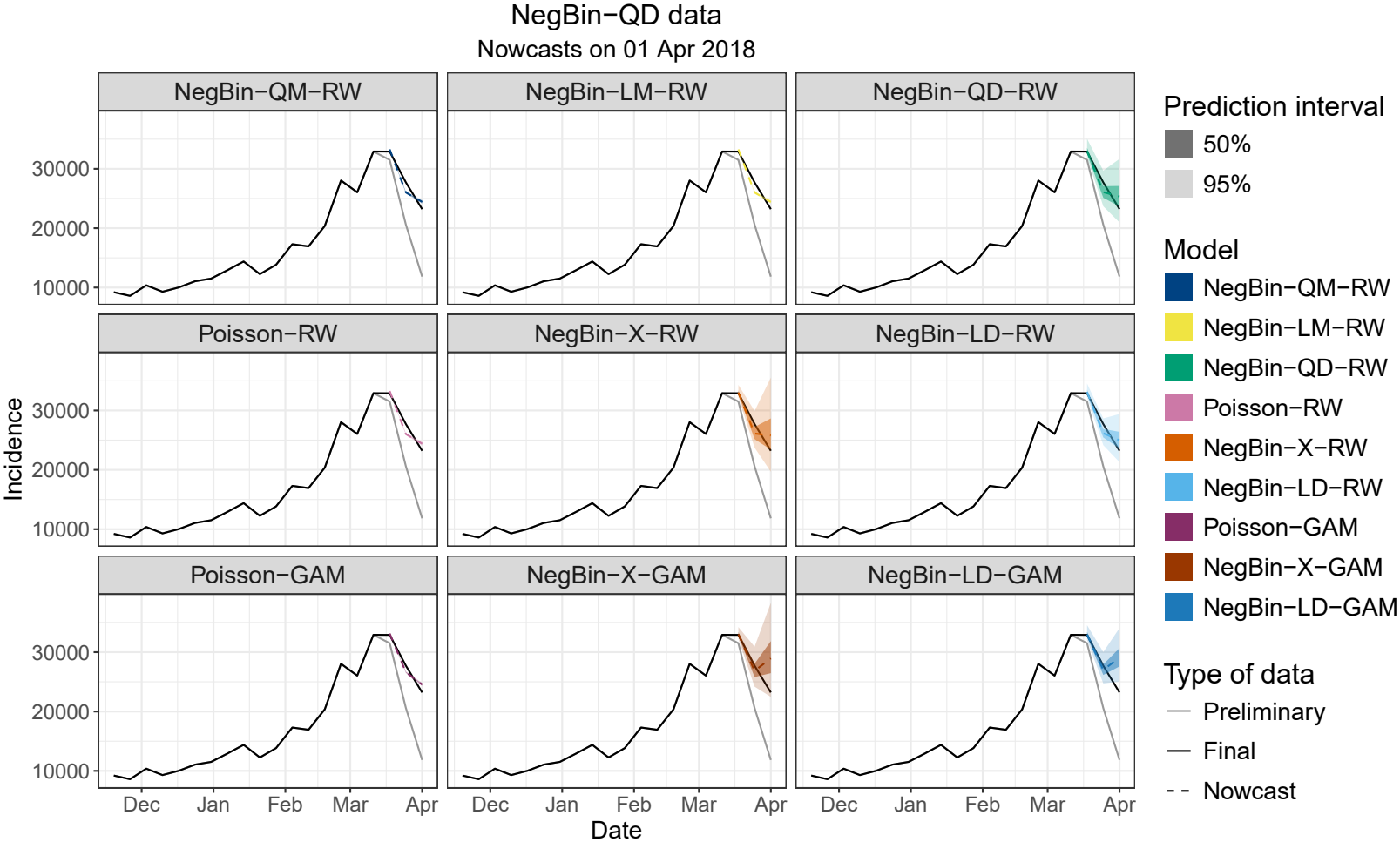
Example of nowcasts of data generated from the NegBin-QD model. The black and gray curves represent the final and preliminary data respectively. Only data used for the model fitting in the corresponding window are shown.

**Figure S24:**
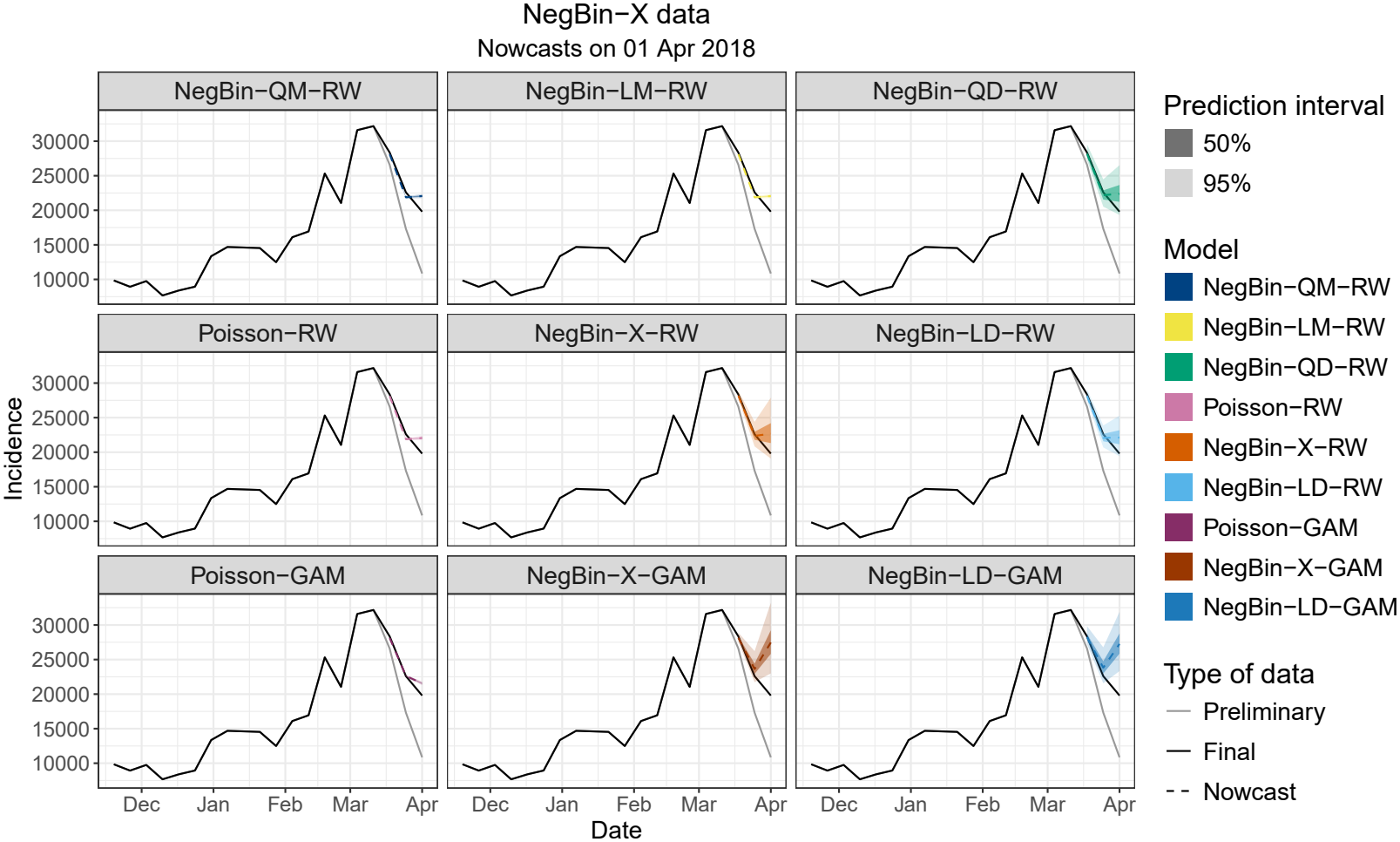
Example of nowcasts of data generated from the NegBin-X model. The black and gray curves represent the final and preliminary data respectively. Only data used for the model fitting in the corresponding window are shown.

**Figure S25:**
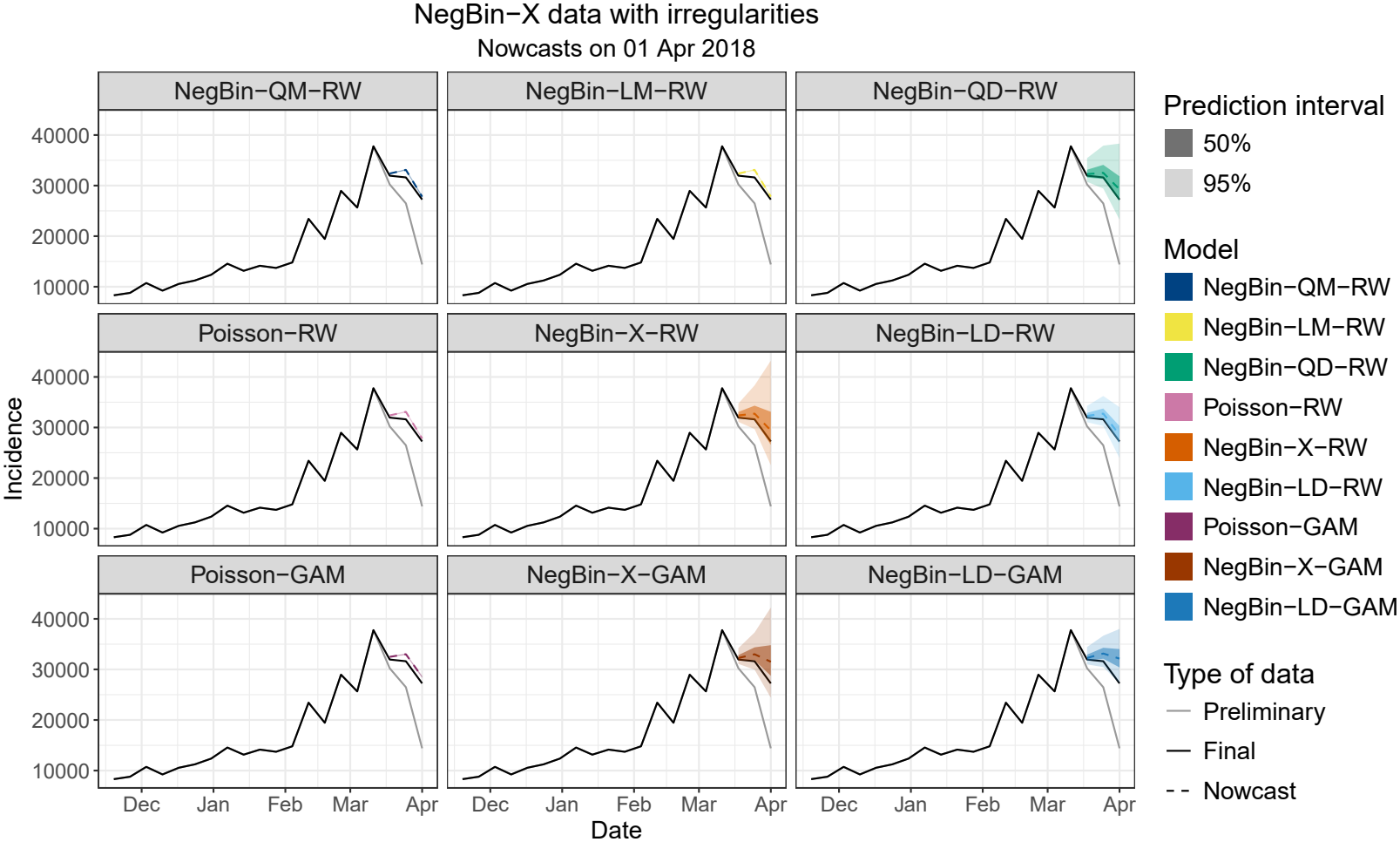
Example of nowcasts of data generated from the NegBin-X model with a reporting irregularity. The black and gray curves represent the final and preliminary data respectively. Only data used for the model fitting in the corresponding window are shown.

#### H.2.2 Nowcasts for the first 150 targets of the simulation

In this section, we show nowcasts for the first 150 rolling windows alongside the incidence simulated from the NegBin-LD model (Supplementary Figure S26), the NegBin-QD model (Supplementary Figure S27), the NegBin-X model (Supplementary Figure S28) and the NegBin-X observation model with a reporting irregularity (Supplementary Figure S29). Certain patterns persist for data from all three data-generating processes. The Poisson, NegBin-QM, and NegBin-LM models produce prediction intervals that are too narrow to be visually discernible. Moreover, the NegBin-X-GAM and NegBin-LD-GAM models tend to overpredict during episodes near the decline of seasonal waves.

**Figure S26:**
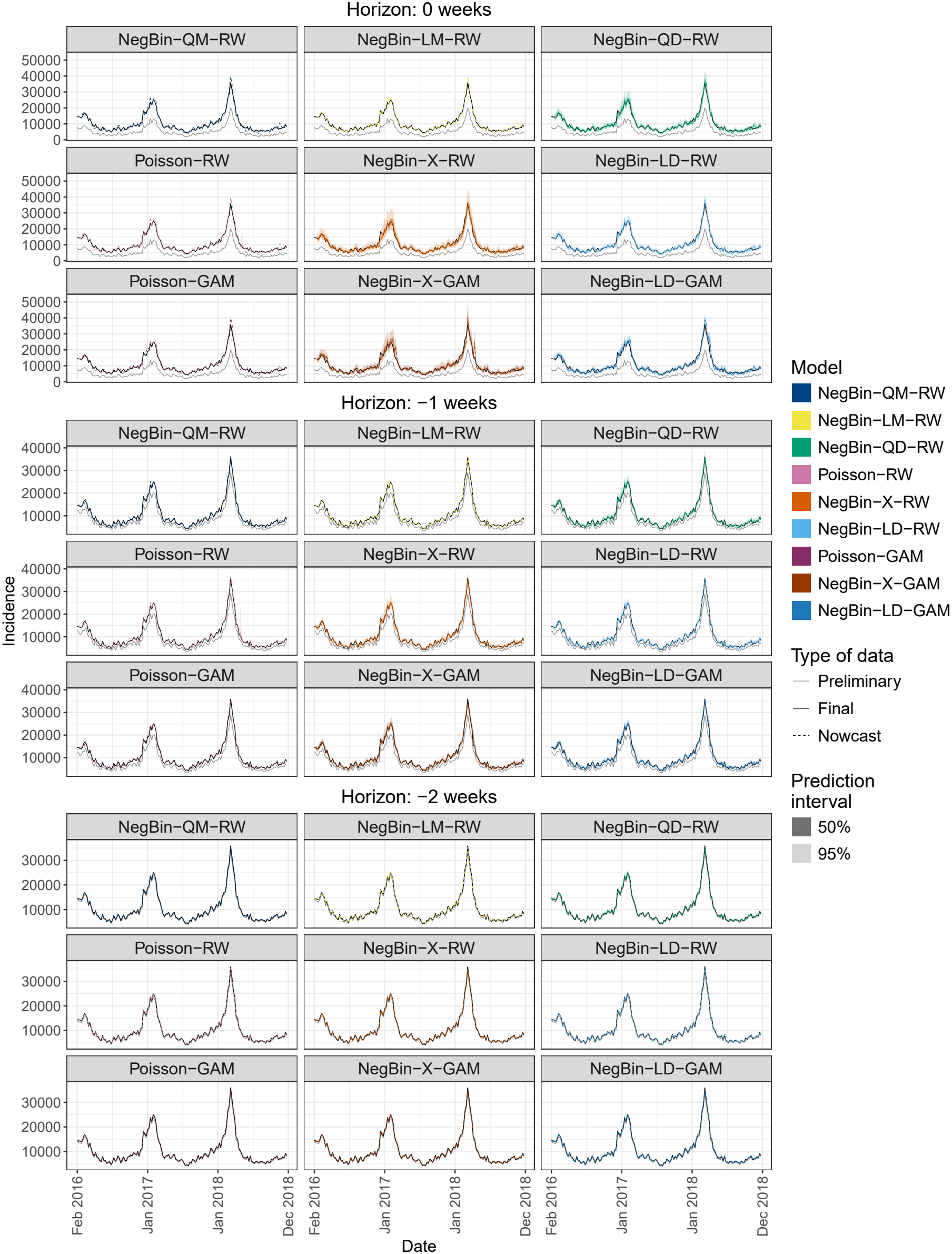
Simulated incidence trajectory under the NegBin-LD data-generating process for the first 150 nowcasting targets, together with nowcasts at all three horizons.

**Figure S27:**
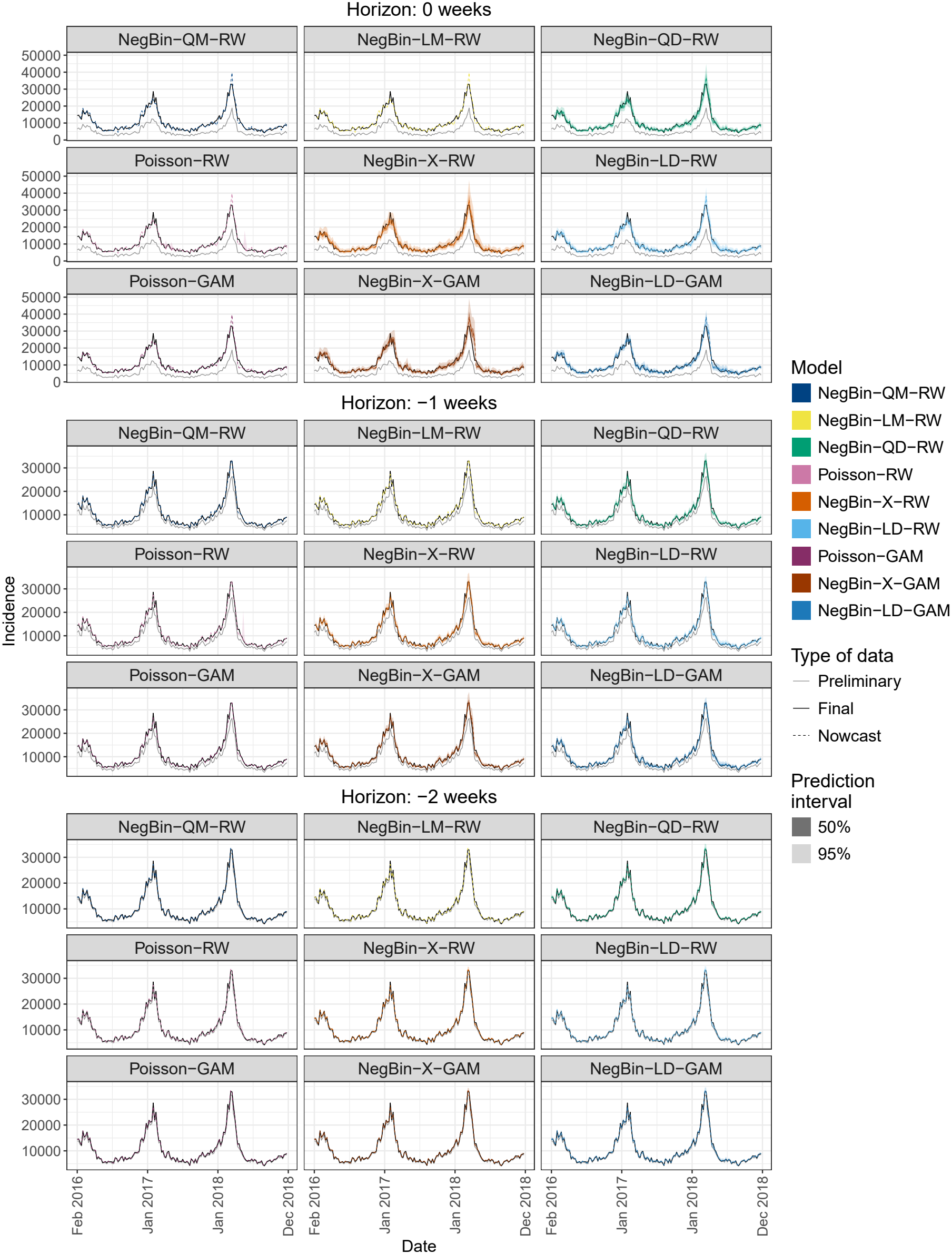
Simulated incidence trajectory under the NegBin-QD data-generating process for the first 150 nowcasting targets, together with nowcasts at all three horizons.

**Figure S28:**
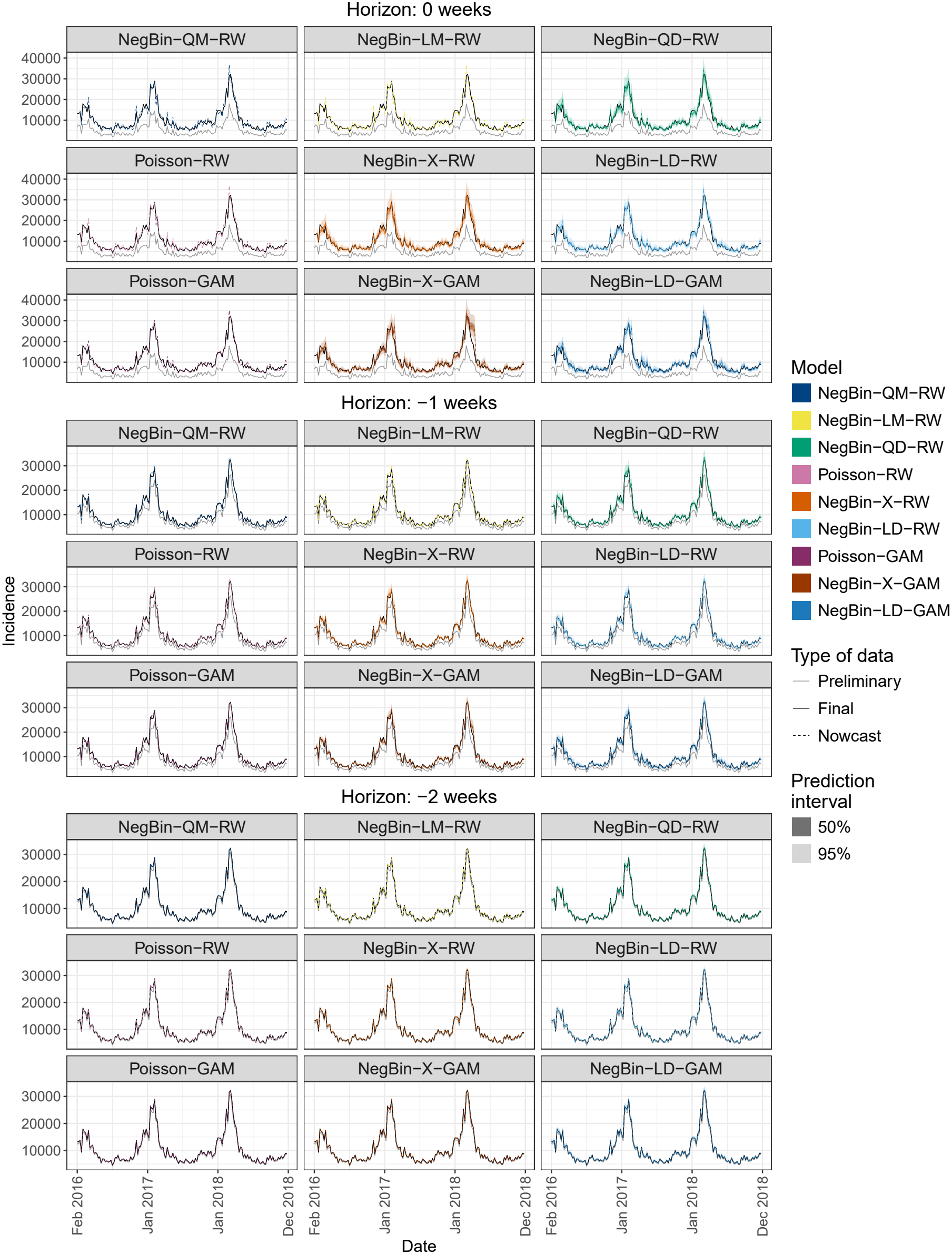
Simulated incidence trajectory under the NegBin-X data-generating process for the first 150 nowcasting targets, together with nowcasts at all three horizons.

**Figure S29:**
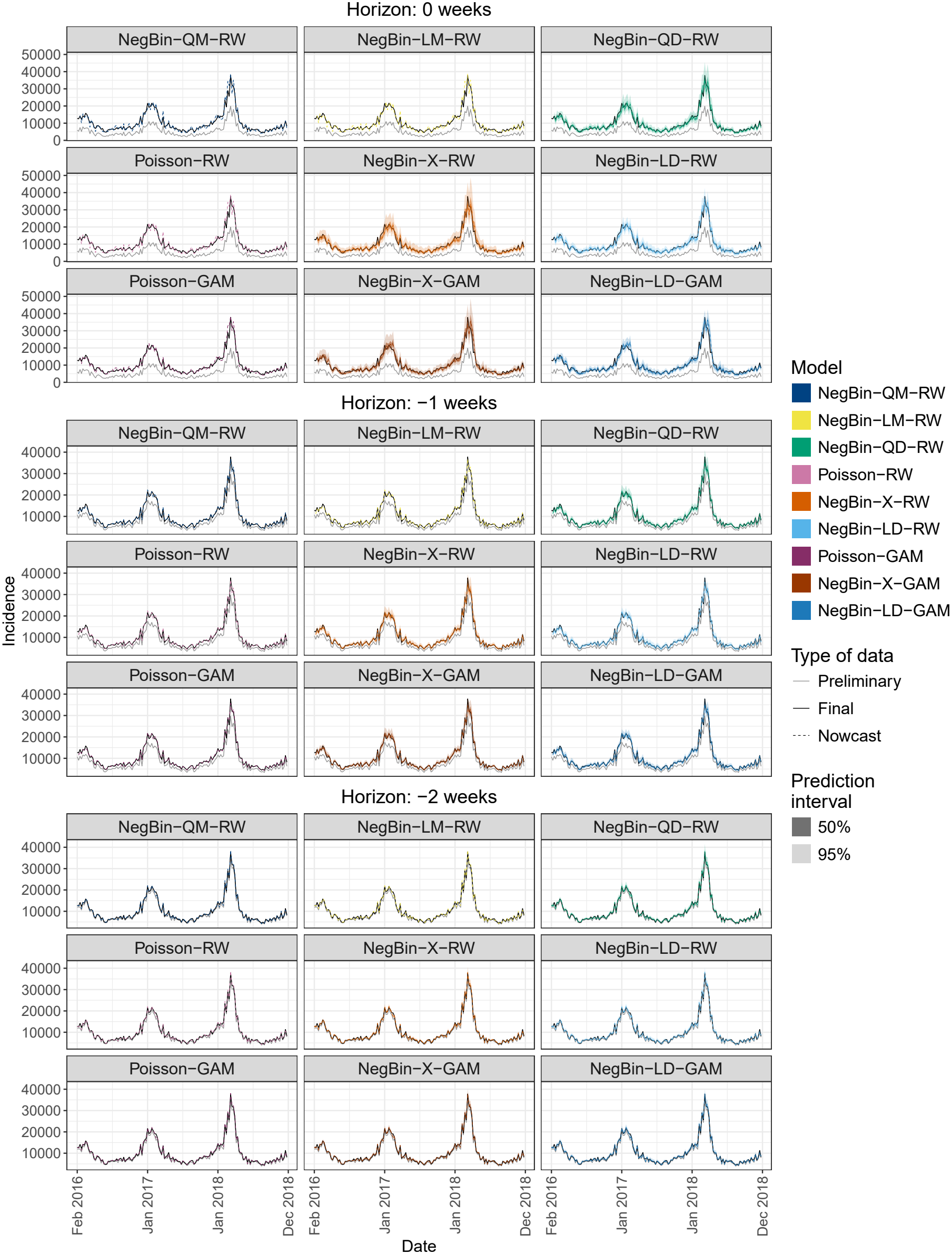
Simulated incidence trajectory under the NegBin-X data-generating process with a reporting irregularity for the first 150 nowcasting targets, together with nowcasts at all three horizons.

### H.3 Prediction interval coverage for all models

**Figure S30:**
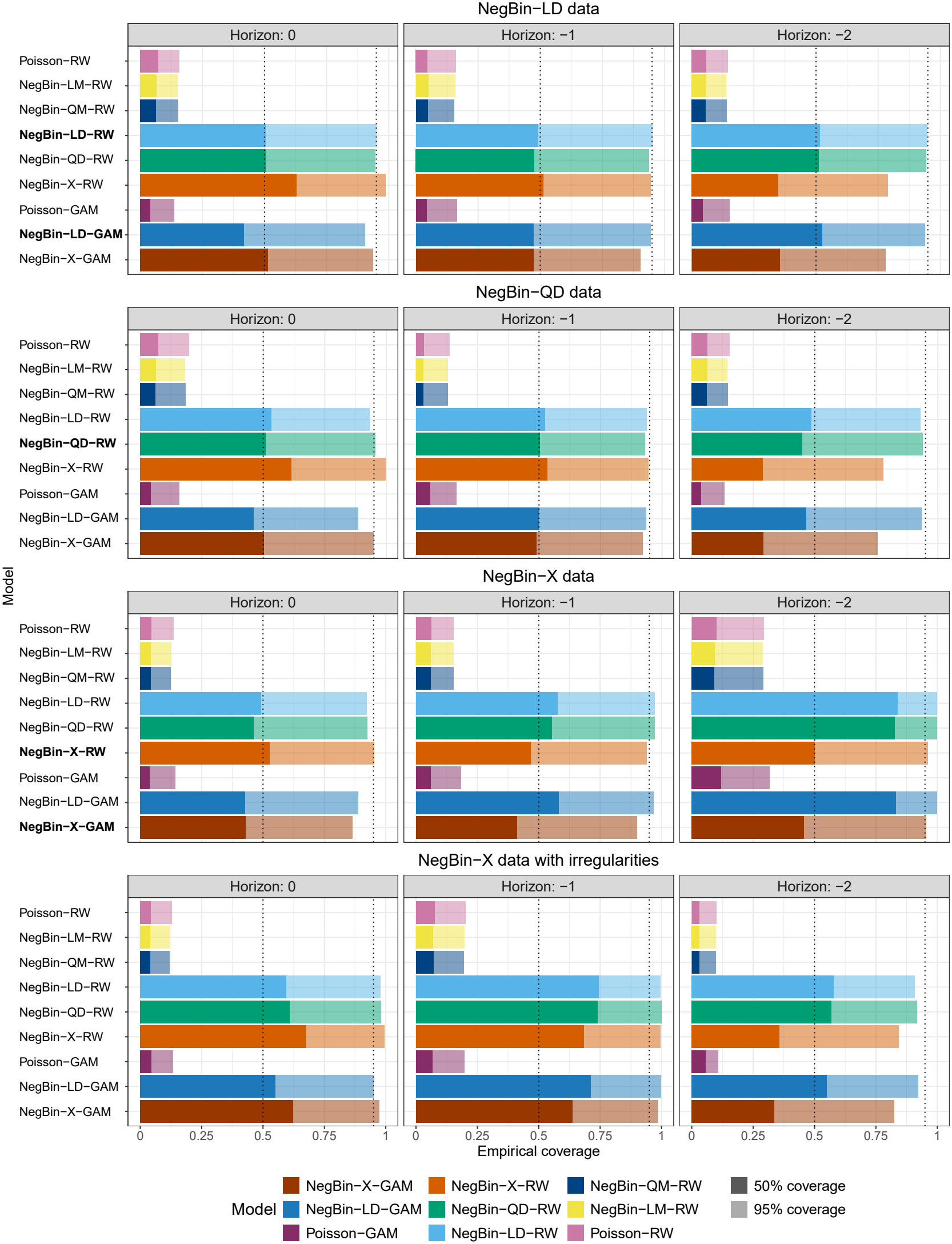
Empirical coverage of the 50% and 95% prediction intervals in the datasets generated from the NegBin-LD, NegBin-QD and NegBin-X data-generating processes and the NegBin-X process with reporting irregularities. Models matching the data-generating process are highlighted in bold.

### H.4 CRPS values for all models

**Figure S31:**
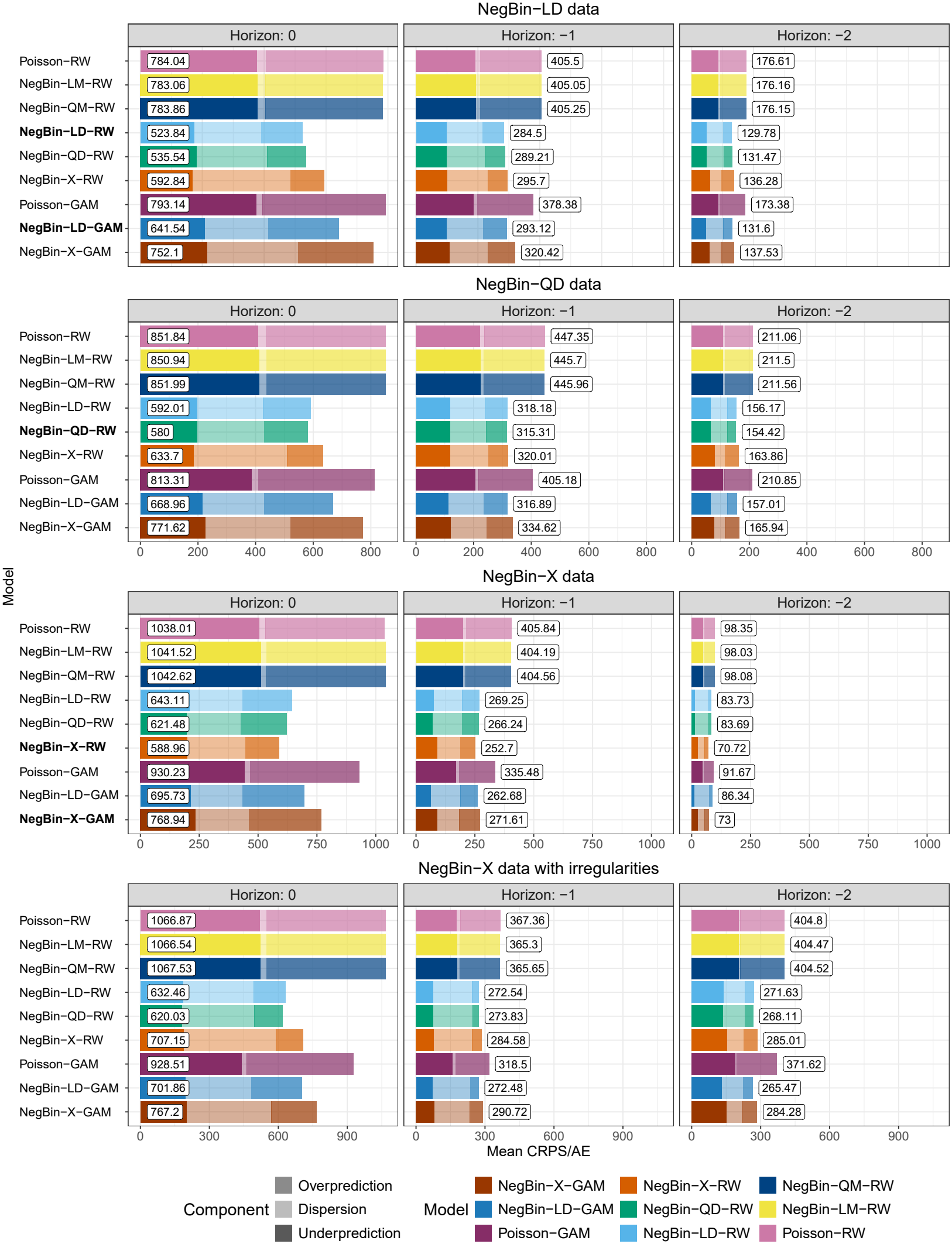
Average CRPS of the models fitted to data generated from the NegBin-X, NegBin-LD and NegBin-QD data-generating processes. The CRPS values are averaged over 500 rolling windows and decomposed into dispersion, overprediction, and underprediction components, represented by horizontal bars of different transparency. Models matching the data generating process are highlighted in bold.

### H.5 MCMC sampler diagnostics

For the random walk models, the sampler diagnostics shows similar patterns as in the case study. The NegBin-LM and NegBin-QM models reach the maximum tree depth for an overwhelming number of transitions. The NegBin-X, NegBin-LD and NegBin-QD models still exhibit some divergent transitions, mostly during the onset of seasonal waves. As in the case study, the underlying mean process {*λ*_*t*_ } does not align perfectly with the model assumptions, potentially causing imperfections in the sampling diagnostics.

## I Overestimation in the GAM-based models

In the simulation study and partly also in the case studies, the NegBin-X-GAM and NegBin-LD-GAM models substantially overpredicted the true incidence in several rolling windows. This overprediction occurs specifically during the incidence decline at the end of a season and is driven by the estimate of the mean process {*λ*_*t*_ } implied by the spline-based model.

For illustration, Figure S32 shows nowcasts in four selected rolling windows from the NegBin-X simulation scenario, (top panel). The nowcasts were produced using the NegBin-X model. The estimates of the mean process {*λ*_*t*_ } from both estimation methods are shown in the bottom panel. For each *t*, the displayed estimates 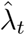 correspond to the medians of the posterior distribution of *λ*_*t*_. The random-walk specification tends to follow the observed incidence more closely, whereas the spline-based representation results in an overly smooth estimate. For example, on 8 April 2018 the observed incidence is clearly declining, but the estimated spline continues to indicate an increase. The GAM-based model registers the downward trend only on 22 April 2018. In the following sections, we discuss the effects of this mismatch on the coverage and CRPS of the GAM-based models in the case study and simulations.

### I.1 Effect in the case studies

In Figure 3, several instances can be spotted, where the values predicted by the GAM-based models are higher than those produced by their random walk counterparts. For instance, the NegBin-LD-GAM model overestimates toward the end of the 2024/2025 SARI seasonal wave and the NegBin-X-GAM model exhibits similar issues during the 2015/2016 seasonal decline in the ILI data.

The instances of overprediction partly impact the coverage results. The GAM-based models often exhibit lower coverage than the random walk models, which is especially notable, for example, for the NegBin-X model in the ILI data. The only exception is the NegBin-LD model at horizon − 1 of the SARI data, where the 50% empirical coverage is noticeably higher for the GAM-based method. There, the NegBin-LD-GAM model tends to have wider 50% prediction intervals covering more instances of the true value, especially during the incidence decrease after the seasonal peak, where the overestimation occurs.

The effects on the CRPS values are more straightforward. The GAM-based negative binomial models generally incur larger penalties for overprediction leading to larger total values of the CRPS.

### I.2 Effect in the simulations

The tendency of the GAM-based models to overestimate the incidence during the seasonal decline also affected the simulation results. Even when the nowcasting model was aligned with the data-generating process, its empirical coverage was typically lower than the nominal level.

The performance of the GAM-based models in terms of the CRPS was also affected. Beyond inflating the overprediction component, this pathological behavior also leads to an unexpected ranking of the models. In the third horizontal panel of Supplementary Figure S31, the NegBin-X specification corresponds to the data generating process. However, the NegBin-LD-GAM achieves a better average CRPS value for horizons 0 and − 1 than the NegBin-X-GAM model. This is largely due to differences in the overprediction component of the score. For example, at horizon 0, the overprediction component of the NegBin-X model increases from 143.21 under the random walk approach to 308.29 under the GAM-based approach. In contrast, the corresponding increase for the NegBin-LD model is considerably smaller, from 209.57 to 263.34. As a result, the relative performance of the NegBin-X-GAM model deteriorates more substantially, leading to the NegBin-LD-GAM model to be ranked better.

**Figure S32:**
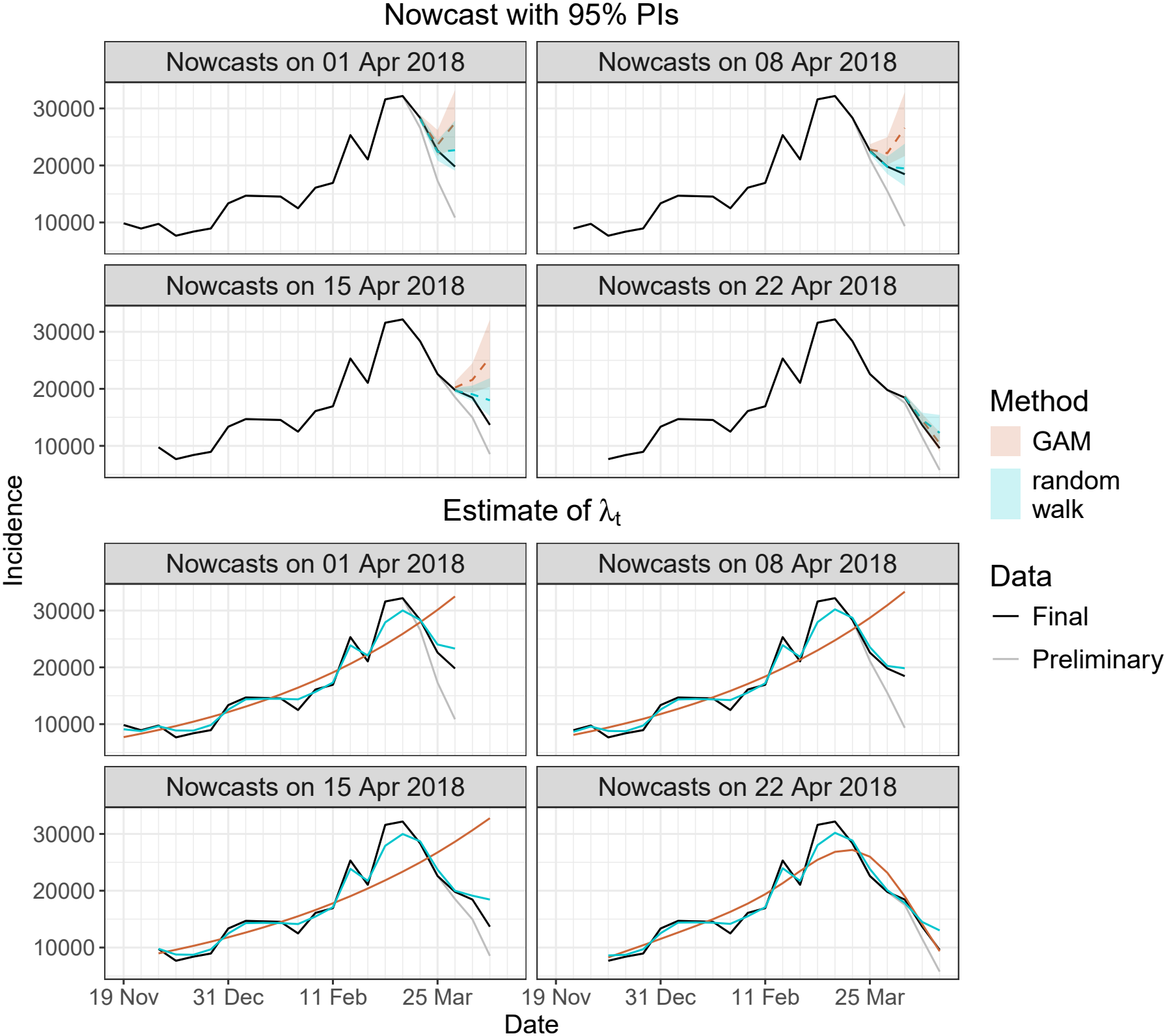
Example nowcasts (top panel) and estimates of the mean process, 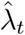, (bottom panel) for four rolling windows under the NegBin-X data-generating process. Blue colour represents quantities produced by the random walk model, whereas orange represents those produced by the GAM-based model. The estimates of *λ*_*t*_ are considerably smoother under the GAM-based approach, and the corresponding nowcast on 1–22 April 2018 are noticeably less accurate than for the random walk.

